# A Synthetic Data-Assisted Likelihood Approach for Genome-wide Association Studies with Missing Discrete and Continuous Phenotypes

**DOI:** 10.64898/2026.12.13.26370337

**Authors:** Ruoyu Wang, Shuang Song, Xihong Lin

## Abstract

Biobank genome-wide association studies (GWAS) often face limited availability of high-value phenotypes, including multi-omics and imaging traits, measured in subsets of participants because of cost or logistical constraints. Machine learning (ML) and generative AI (GenAI) can generate synthetic phenotypes from cohort-wide predictors, potentially improving GWAS power. However, existing ML-assisted semi-supervised inference methods rely on different assumptions and are rarely compared within a unified framework. We unify a broad class of these methods within the augmented inverse probability weighting (AIPW) framework, revealing vulnerabilities to generative-model misspecification or covariate shift, or reliance on strong distributional assumptions such as normality. Motivated by these limitations and the prevalence of discrete phenotypes, including disease status and questionnaire responses, we propose Synthetic Phenotype-Assisted Likelihood (SynPAL) for discrete and continuous phenotypes. SynPAL generates synthetic phenotypes using ML/GenAI, calibrates and augments them, and performs likelihood-based inference using the augmented synthetic phenotypes. Under MCAR, SynPAL is robust to generative-model misspecification and guarantees nonnegative asymptotic efficiency gains. Under MAR, SynPAL remains valid under a correct augmented synthetic phenotype model. SynPAL can be efficiently computed by maximizing concave likelihood functions. Extensive simulations and UK Biobank GWAS applications across diverse phenotypes demonstrate improved statistical efficiency and robustness over existing methods.

## 1 Introduction

Biobanks, such as the UK biobank, have transformed the landscape of genetic discovery, enabling unprecedented investigation of the genetic architecture of complex diseases and traits (Bycroft et al., 2018). However, genotype data generation has outpaced the availability of high-value phenotypic data in biobanks. Specifically, many clinically important high-value phenotypes, such as multi-omic, imaging and neurological behavior data, are only available for a subset of participants, due to the substantial cost of data collection, the invasiveness of certain procedures, and limited participant engagement (An et al., 2023). For example, proteomic data and imaging data are only available for 50,000 (10%) and 81,000 (16%) of the UK biobank 500,000 participants. This phenotype scarcity significantly constrains the statistical power of conventional genome-wide association studies (GWAS) that rely solely on labeled data. Moreover, non-random recruitment and measurement processes can induce systematic distributional discrepancies between labeled and unlabeled samples (Sun et al., 2023), further exacerbating the challenges of valid and efficient inference.

Biobanks routinely contain rich demographic, clinical, and epidemiological information that can serve as informative predictors of target phenotypes. Machine learning (ML) methods, such as boosting algorithms, random forests, as well as generative AI (GenAI) methods, including variational autoencoder, transformer, and diffusion models, have opened attractive avenues for predictive modeling and synthetic data generation. These advances open a compelling new direction for semi-supervised GWAS: leveraging ML/GenAI models to generate synthetic phenotypes for all participants. A key challenge is to develop robust and powerful downstream statistical inference methods that remain valid under misspecification of the generative models.

Recently, several ML/GenAI-assisted semi-supervised methods have been developed to enable more powerful statistical inference in the presence of partially observed phenotypes. Examples include prediction-powered inference (PPI) (Angelopoulos et al., 2023), cross-PPI (Zrnic and Candès, 2024), PPI++ (Angelopoulos et al., 2026), POP-GWAS (Miao et al., 2024), and SynSurr (McCaw et al., 2024). Details appear in Section 3.2 and Supplementary Material Section S2.

These methods use different set-ups and assumptions, and their properties are not well understood. We will first show that they can be unified within the classic augmented inverse probability weighted (AIPW) framework (Robins et al., 1994), with different augmented terms, a connection that has not been fully recognized in the literature. This unification enables a systematic study of their statistical properties, such as bias and statistical efficiency, assumptions, and limitations.

For example, our statistical investigation shows that PPI, PPI++ (Angelopoulos et al., 2026), and POP-GWAS (Miao et al., 2024) require phenotypes to be missing completely at random (MCAR), and are vulnerable to distribution shifts between labeled and unlabeled data. In addition, under MCAR, the PPI estimator can be less efficient than traditional labeled-data estimators unless phenotype prediction accuracy is high. PPI++ improves upon PPI by guaranteeing nonnegative efficiency gains, but remains sensitive to covariate shift and requires MCAR.

Although SynSurr (McCaw et al., 2024) addresses several of these challenges and accommodate phenotypes that are missing at random (MAR), it is limited to continuous phenotypes under a normality assumption. However, many phenotypes in biobanks are discrete or non-Gaussian. For instance, disease status, neurobehavioral and questionnaire-based phenotypes, such as pain and mental health status, are typically binary and analyzed using logistic regression; hospital admissions and ER visits are often analyzed using loglinear models (Pan et al., 2018). Thus, methods are needed to leverage ML/GenAI-generated synthetic phenotypes while accommodating diverse discrete and continuous phenotypes and more flexible missingness mechanisms.

The double machine learning (DML) framework (Chernozhukov et al., 2018) combined with the AIPW approach can be applied to the semi-supervised GWAS problem considered here, with the potential to deliver valid inference that is robust to distributional shifts between labeled and unlabeled data. However, the validity of inference based on DML critically depends on the sufficiently fast convergence rates of the machine learning estimators to both the true observation probability and the conditional outcome mean (Chernozhukov et al., 2018).

The above limitations show, although the general AIPW framework is applicable to ML/GenAI-assisted GWAS, the key challenge lies in estimating all AIPW nuisance components, such that the resulting estimator achieves desirable efficiency, robustness, and computational properties. To address these limitations, we propose *Synthetic Phenotype-Assisted Likelihood* (SynPAL), an inferential framework for discrete and continuous phenotypes with missing data that combines partially observed phenotypes with ML/GenAI-generated synthetic phenotypes for the full cohort. SynPAL ensures robustness to generative-model misspecification, and improves statistical efficiency in genetic association analysis through maximum likelihood estimation using our proposed *augmented synthetic phenotypes*, and accommodates phenotypes that are missing at random (MAR).

We performed extensive simulations to evaluate the finite sample performance of SynPAL and compare it with the existing methods. We further demonstrate SynPAL’s practical value by analyzing multiple phenotypes in the UK Biobank (UKBB). These results show that SynPAL outperforms existing methods, and can substantially strengthen association analysis for common disease phenotypes by better leveraging the vast pool of unlabeled individuals in modern biobanks.

This paper is organized as follows. Section 2 describes the data and the problem. Section 3 unifies the existing ML/GenAI-assisted semi-supervised methods in the AIPW framework and examines their properties and limitations. Section 4 introduces the proposed SynPAL method. Section 5 presents simulation studies with comparisons to existing approaches. Section 6 applies SynPAL and competing methods to UKBB GWAS analyses of diverse partially observed phenotypes, followed by discussions in Section 7. Additional details and technical proofs are provided in the Supplementary Materials.

## 2 Data Description

We focus on the UK biobank (UKBB), one of the most widely used biomedical resources for genetic research, which provides extensive genetic and phenotypic data (Bycroft et al., 2018). The UKBB comprises approximately 500,000 participants recruited between 2006 and 2010 across the UK, with diverse types of phenotypes.

Despite its large sample size, the UKBB has substantial missingness of numerous clinically important high-value phenotypes due to measurement cost, procedure invasiveness, and accessibility constraints. For example, as of October 2025 (version 19), cardiac imaging data are available for approximately 40,000 participants, and brain imaging data for about 81,000 participants, corresponding to approximately 92% and 84% missingness, respectively. Similar patterns of missingness are observed for proteomic (Sun et al., 2023), dual-energy X-ray absorptiometry (DXA) imaging (Kun et al., 2023), electrocardiographic (Ramírez et al., 2021), and metabolomic phenotypes (Julkunen et al., 2023). Many questionnaire- and assessment-based health phenotypes, such as mental health, pain and cognitive phenotypes, are discrete and subject to considerable missingness.

In this paper, we consider a broad spectrum of phenotypes from the UKBB, spanning metabolic, oncological, psychiatric, pain-related and cognitive domains. The phenotypes under consideration can be grouped into four biological categories, comprised six binary, three continuous, and one count phenotypes. In particular, the first group consists of three complex diseases including diabetes, breast cancer (female-only), and prostate cancer (male-only), which represent common chronic diseases with well-established genetic architectures and substantial clinical relevance. Disease status was defined using self-reported data and clinical ICD codes. We use this group of fully observed phenotypes to perform ablation analysis to emulate a MCAR scenario, by randomly masking a fixed proportion of labeled samples and treating them as unlabeled during analysis.

The second group focuses on a mental health phenotype (field code 20126) derived from responses to mood and mental health questions in the baseline touchscreen questionnaire (Smith et al., 2013). This composite variable captures broad mental health liability and reflects the complexity of psychiatric disorders. However, it is only available for participants completing all required items, resulting in 122,849 observed samples and overall missingness of 75.4%. Note that the missingness is not MCAR, as it can be influenced by factors such as age, sex, and educational attainment, which affect participants’ likelihood of completing the questionnaire. MAR is more plausible here.

The third group includes two heritable binary pain-related outcomes (field codes 120001 and 120011) collected from online follow-up studies: rheumatoid arthritis and gout. They were observed for approximately 180,000 participants, with around 64.3% missingness.

Lastly, the fourth group contains cognitive function measures from online follow-up assessments, covering approximately 110,000 participants with a missing rate around 78%. We analyzed four traits covering both continuous and count outcomes: intelligence score, numeric memory, duration to complete an alphanumeric path, and the number of correctly matched symbol-digit pairs.

These examples motivate methods for partially observed discrete phenotypes and MAR mechanisms driven by age, sex, education, or other covariates. SynPAL combines observed and synthetic phenotypes through augmented likelihoods: logistic for binary traits and Poisson or negative binomial for counts. The following sections develop the framework and compare its bias and efficiency with existing methods.

## 3 Problem Set-up and Existing Methods

### 3.1 Problem Setup and Review of the AIPW Estimator

We introduce the problem set-up and review the AIPW estimating equations for regression analysis with missing phenotypes. We will show Section 3.2 that the AIPW formulation serves as a unifying framework for understanding several existing ML/GenAI-assisted semi-supervised inference methods, examining their assumptions and limitations, motivating the proposed SynPAL.

Suppose 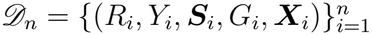 is a random sample from (*R, Y*, ***S***, *G*, ***X***), where *Y* is a phenotype(outcome), ***S*** is a vector of surrogate variables for predicting the target phenotype *Y, G* is a genotype variable and ***X*** a vector of covariates (including an intercept) used in GWAS analysis, such as age, gender and ancestry PCs. All the methods described subsequently are applicable when *G* is an exposure variable of interest, such as smoking or alcohol consumption. We focus on GWAS analysis motivated by our UKBB data application. We assume (***S***, *G*, ***X***) are observed for all the samples and *Y* is subject to missingness. The missing indicator *R* = 1 if *Y* is observed and *R* = 0 otherwise. Let ***Z*** = (*G*, ***X***^T^)^T^ and *q* be the dimension of ***Z***. The density of *Y* conditional on ***Z*** follows the exponential family and the GLM with the canonical link function (for simplicity) (McCullagh and Nelder, 1989)

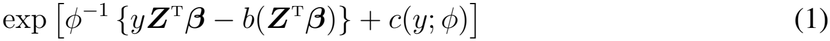

where 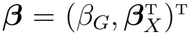 is a vector of regression coefficients, *ϕ* is a dispersion parameter, and *b*(·) and *c*(·) are some known functions.

For the canonical link function *g*(·), we have *g*(*µ*) = ***Z***^T^***β***, where *µ* = *E*(*Y* |***Z***) = *b*^*′*^(***Z***^*T*^ ***β***) and *g*(*µ*) = *b*^*′*−1^(*µ*). The score function of ***β*** is ***U*** (***β***) = ***Z***{*Y* − *µ*(***Z***^T^***β***)} and satisfies the moment condition *E* [***Z***{*Y* − *µ*(***Z***^T^***β***^*^)}] = **0** where ***β***^*^ is the true value of ***β***. Efficiency bounds refer to the unrestricted missing-data model for this moment-defined target. We consider two scenarios: (1) Missing Completely at Random (MCAR): there is no distribution shift between labeled and unlabeled data, i.e., *R* ⫫ (*Y*, ***S***, *G*, ***X***), and (2) Missing at Random (MAR): there are distribution shifts between labeled and unlabeled data but the conditional distribution of *Y* given ***S***, *G*, ***X*** is identical, i.e., 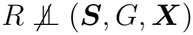 and *R* ⫫ *Y* | (***S***, *G*, ***X***).

Let 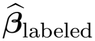 be the solution of the estimating equation 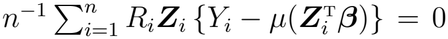, which is a labeled data-based baseline estimator throughout the paper. A popular class of estimators in missing data problems is the Augmented Inverse Probability Weighted (AIPW) estimator (Tsiatis, 2007), which is defined as the solution of the AIPW estimating equation

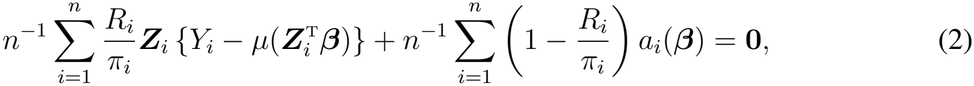

where *a*_*i*_(***β***) is an augmented term and is an estimator of 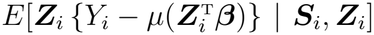 and *π*_*i*_ an estimator of the observation probability *P* (*R*_*i*_ = 1 | ***S***_*i*_, ***Z***_*i*_). Let 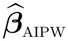 be the solution of (2). The AIPW estimator utilizes the surrogates ***S***_*i*_ and unlabeled units to improve efficiency, and 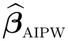 achieves the semiparametric efficiency bound if *π*_*i*_ = *P* (*R*_*i*_ = 1 | ***S***_*i*_, ***Z***_*i*_) and 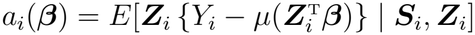(Tsiatis, 2007). In addition, the expectation of (2) is zero when evaluated at ***β***^*^, if *π*_*i*_ = *P* (*R*_*i*_ = 1 | ***S***_*i*_, ***Z***_*i*_) or 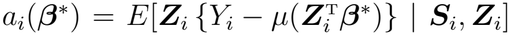.

Thus, 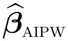 is a consistent estimator of ***β***^*^ under regularity conditions if either the model for *π*_*i*_ or the model for *a*_*i*_(***β***) is correctly specified. It is semiparametrically efficient if both *π*_*i*_ and *a*_*i*_(***β***) are correctly specified (Tsiatis, 2007).

Let *m*_*i*_ be an estimate for *E*(*Y*_*i*_ | ***S***_*i*_, ***Z***_*i*_) which is not necessarily correctly specified. Noting that 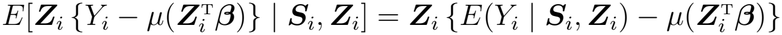, a natural choice of *a*_*i*_(***β***) is 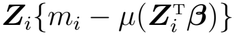 and then (2) takes the debiasing form

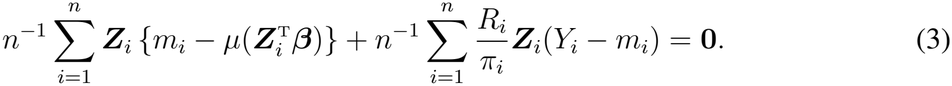

In this case, *a*_*i*_(***β***) is correctly specified if *m*_*i*_ is correctly specified for *E*(*Y*_*i*_ | ***S***_*i*_, ***Z***_*i*_).

### 3.2 Connections between AIPW and the Existing ML/GenAI-assisted Semi-supervised Methods

In this section, we establish connections between several recently proposed ML/GenAI-assisted semi-supervised methods, including PPI, POP-GWAS and SynSur, and the classical AIPW estimating equation. For PPI, we consider the unweighted version because the weighted version requires known observation probabilities, which are typically unknown in semi-supervised GWAS. Although these seemingly different recent methods were originally developed under different settings, we show that they can be unified asymptotically within the AIPW framework. This unified framework enables us to systematically investigate their assumptions, statistical properties, and limitations, thereby motivating our proposed augmented synthetic likelihood method. While some of the methods under discussion are applicable to more general problems, we discuss under GLMs for the sake of clarity. Subsequently, we assume a synthetic phenotype *Ŷ* is generated by predicting *Y* using ***Z*** and the surrogate variables ***S*** using a ML/GenAI generative model, i.e., *Ŷ* is a (possibly randomized) function of ***Z*** and ***S***. Let 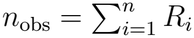 denote the sample size of labeled data where *Y* is observed.

Specifically, we show in Supplementary Material Section S1 that representative ML/AL-assisted semi-supervised methods, including prediction-powered inference (PPI) and its extensions (Angelopoulos et al., 2023; Zrnic and Candès, 2024; Angelopoulos et al., 2026), POP-GWAS (Miao et al., 2024), SynSurr (McCaw et al., 2024), and AIPW with Plug-In double machine learning nuisance estimates (API) (Chernozhukov et al., 2018), are asymptotically equivalent to AIPW estimators with different choices of the propensity score *π*_*i*_ and the augmentation term *a*_*i*_(***β***), and assume different distributions and missingness mechanisms. Table 1 summarizes these connections and each method’s assumptions for regression-coefficient inference. Proofs and additional methods with similar asymptotic AIPW connections are in Supplementary Material Section S2.

**Table 1:** Asymptotic connections between existing ML/GenAI-assisted semi-supervised methods and the AIPW method (illustrated for linear models and GLMs). 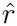 is the sample correlation between Y_i_ and Ŷ_i_ using labeled data after linearly adjusting for **X**_i_; 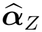 is the least squares (LS) regression coefficient of Ŷ_i_ on **Z**_i_ using all the data; 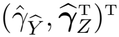 is the LS regression coefficient of Y_i_ on 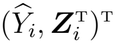 using labeled data; 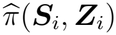 is a ML/GenAI estimator for P (R_i_ = 1 | **S**_i_, **Z**_i_)

| Method | Mechanism | Model | $\pi_i$ | $\boldsymbol{a}_i(\boldsymbol{\beta})$ |
|---|---|---|---|---|
| PPI | MCAR | GLM | $\frac{n_{\mathrm{obs}}}{n}$ | $\frac{n}{n-n_{\mathrm{obs}}}\boldsymbol{Z}_i\left\{\widehat{Y}_i-\mu(\boldsymbol{Z}_i^{\mathrm{T}}\boldsymbol{\beta})\right\}$ |
| PPI++ | MCAR | GLM | $\frac{n_{\mathrm{obs}}}{n}$ | $\lambda\frac{n}{n-n_{\mathrm{obs}}}\boldsymbol{Z}_i\left\{\widehat{Y}_i-\mu(\boldsymbol{Z}_i^{\mathrm{T}}\boldsymbol{\beta})\right\}$ |
| POP-GWAS | MCAR | Linear/Logistic | $\frac{n_{\mathrm{obs}}}{n}$ | $\boldsymbol{Z}_i\left\{\hat{r}(\widehat{Y}_i-\boldsymbol{Z}_i^{\mathrm{T}}\widehat{\boldsymbol{\alpha}}_Z)+\boldsymbol{Z}_i^{\mathrm{T}}\widehat{\boldsymbol{\beta}}_{\mathrm{labeled}}-\boldsymbol{Z}_i^{\mathrm{T}}\boldsymbol{\beta}\right\}$ |
| SynSurr | MCAR/MAR | Linear | $\frac{n_{\mathrm{obs}}}{n}$ | $\boldsymbol{Z}_i\left\{\widehat{Y}_i\hat{\gamma}_{\widehat{Y}}+\boldsymbol{Z}_i^{\mathrm{T}}\widehat{\boldsymbol{\gamma}}_Z-\boldsymbol{Z}_i^{\mathrm{T}}\boldsymbol{\beta}\right\}$ |
| API | MCAR/MAR | GLM | $\widehat{\pi}(\boldsymbol{S}_i,\boldsymbol{Z}_i)$ | $\boldsymbol{Z}_i\left\{\widehat{Y}_i-\mu(\boldsymbol{Z}_i^{\mathrm{T}}\boldsymbol{\beta})\right\}$ |

**Table 2:** Comparison of the properties between the naive plug-in method using the raw synthetic phenotype Ŷ and the SynPAL method using the augmented synthetic phenotype Ŷ_asyn_ in the augmented synthetic likelihood.

| Property | PPI | PPI++ | SynSurr | API | SynPAL |
|---|---|---|---|---|---|
| (i) Valid inference with misspecified $\widehat{Y}$ under MCAR | ✓ | ✓ | ✓ | ✓ | ✓ |
| (ii) Efficiency gain over the labeled data-only estimator under MCAR | ✗ | ✓ | ✓ | ✗ | ✓ |
| (iii) Valid inference under MAR when $\widehat{Y}$ is correctly specified | ✗ | ✗ | ✓ | ✓ | ✓ |
| (iv) Valid inference under MAR when $Y \sim \boldsymbol{T}(\widehat{Y}, \boldsymbol{Z})$ is correctly specified | ✗ | ✗ | ✓ | ✗ | ✓ |
| (v) Semiparametric efficient under MCAR when $Y \sim \boldsymbol{T}(\widehat{Y}, \boldsymbol{Z})$ is correctly specified | ✗ | ✗ | ✓ | ✗ | ✓ |
| (vi) Computational convenience by convex optimization | ✓ | ✓ | ✓ | ✓ | ✓ |
| (vii) Applicability to general continuous and discrete outcome types | ✓ | ✓ | ✗ | ✓ | ✓ |

All the existing methods leverage a synthetic phenotype *Ŷ*_*i*_, which is obtained from a trained prediction/generative model of *Y*_*i*_ based on ***S***_*i*_ and ***Z***_*i*_, i.e., 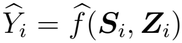, where 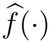 is trained using ML and generative AI methods. PPI implicitly constructs the augmentation term *a*_*i*_(***β***) using *Ŷ*_*i*_. The resulting augmented term does not account for potential misspecification of the prediction/generative model 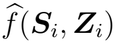. Under MCAR, the resulting PPI estimator of ***β*** is consistent regardless of whether the generative model for *Ŷ*_*i*_ is correctly specified. However, the PPI estimator is not guaranteed to be more efficient than the labeled-data-based estimator 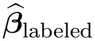 unless the prediction model for *Ŷ*_*i*_ is highly accurate (Angelopoulos et al., 2023). In other words, when the generative model for *Ŷ*_*i*_ is misspecified and has limited accuracy, the PPI estimator can be less efficient than 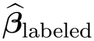, i.e., a phenomenon known as negative learning.

PPI refinements seek improved efficiency, including cross-PPI (Zrnic and Candès, 2024), PPI++ (Angelopoulos et al., 2026). We show that these methods are also asymptotically equivalent to specific AIPW estimators; see Supplementary Material Section S2 for details. These refined methods can improve efficiency over PPI in certain settings under MCAR. However, under MAR, PPI and its refined versions are generally biased even if the generative model *Ŷ*_*i*_ is correctly specified.

Under linear models and MCAR, POP-GWAS (Miao et al., 2024) and SynSurr (McCaw et al., 2024) are both asymptotically equivalent to an AIPW estimator obtained from (3) with *π*_*i*_ = *n*_obs_*/n*. POP-GWAS implicitly sets 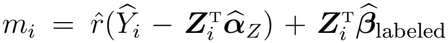, while SynSurr implicitly set 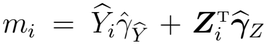, where 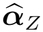 is the least-squares regression coefficient of *Ŷ* on ***Z*** in the full cohort, 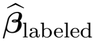 is the regression coefficient of *Y* on ***Z*** in labeled data, and 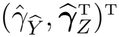 is the regression coefficient of *Y* on (*Ŷ*, ***Z***^T^)^T^ in labeled data. Under MCAR, an AIPW estimator from (3) is semiparametrically efficient if *m*_*i*_ is correctly specified for *E*(*Y*_*i*_ | ***S***_*i*_, ***Z***_*i*_), and its efficiency improves as *m*_*i*_ approximates *E*(*Y*_*i*_ | ***S***_*i*_, ***Z***_*i*_) better. The *m*_*i*_’s in POP-GWAS and SynSurr are linear functions of *Ŷ*_*i*_ and ***Z***_*i*_, while the *m*_*i*_ in SynSurr is an estimation of the best approximation of *E*(*Y*_*i*_ | ***S***_*i*_, ***Z***_*i*_) in the class of linear functions of *Ŷ*_*i*_, ***Z***_*i*_. This suggests that both POP-GWAS and SynSur try to calibrate the misspecification of the prediction/generative model 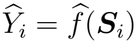 for predicting *Y*_*i*_, and SynSur provides a better calibration. Thus, SynSurr usually enjoys efficiency advantages over POP-GWAS under MCAR. See Supplementary Material Section S3 for detailed comparisons.

Under MAR, both PPI and its refinements and POP-GWAS yield biased estimators of ***β*** because they do not properly account for the distribution shift between labeled and unlabeled data. POP-GWAS is generally no longer equivalent to an AIPW estimator and can be biased even when the generative model for *Ŷ*_*i*_ is correctly specified as *Ŷ*_*i*_ = *E*(*Y*_*i*_ | ***S***_*i*_, ***Z***_*i*_), as also illustrated by our simulations in Section 5. SynSurr is more robust in this regard compared to PPI and POP-GWAS. Specifically, when *E*(*Y*_*i*_ | ***S***_*i*_, ***Z***_*i*_) is a linear function of (*Ŷ*_*i*_, ***Z***_*i*_), SynSurr remains equivalent to an AIPW estimator and is consistent under MAR, and achieves the semiparametric efficiency bound under MCAR. However, the above robustness and efficiency relies on normality and linear models, and limits application of SynSurr to binary and count phenotypes and GLMs.

The API method combines the conventional AIPW estimator with the DML framework (Chernozhukov et al., 2018) by setting *m*_*i*_ and *π*_*i*_ in (3) as *Ŷ*_*i*_ and 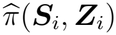, respectively. In principle, this strategy can accommodate both MCAR and MAR. DML can produce valid inference under both MAR and MCAR. However, its validity relies on sufficiently accurate estimation of both nuisance functions, with a product of *L*_2_ errors of order *o*_*p*_(*n*^−1*/*2^). When either the outcome model *Ŷ*_*i*_ or the missingness model 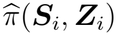 is misspecified or converges too slowly, neither valid inference nor efficiency gain over the labeled-data estimator is guaranteed. Thus, while API offers flexibility, it does not fully resolve the robustness and efficiency issues that arise when ML/GenAI nuisance estimates are misspecified.

These findings reveal an important methodological gap. Existing methods each meet only some desired properties. Particularly, none simultaneously achieves: (1) valid statistical inference and guaranteed efficiency gain over the labeled-data estimator while allowing misspecification of the ML/GenAI generative model *Ŷ*_*i*_ when labeled and unlabeled data are identically distributed (MCAR); (2) valid statistical inference under distribution shift between labeled and unlabeled data (MAR); (3) scalable computation based on routine convex optimization; and (4) applicability to regression analysis with general outcome types, including binary, and count outcomes.

## 4 The Synthetic Phenotype-Assisted Likelihood Method

### 4.1 Overview of the Synthetic-Phenotype Assisted Likelihood Method

The AIPW framework accommodates continuous and discrete phenotypes, but its nuisance estimates must be chosen to achieve efficiency, robustness, and computational scalability. For discrete phenotypes, simply regressing *Y*_*i*_ on *Ŷ*_*i*_ and ***Z***_*i*_ and plugging the fitted mean into (3) does not guarantee efficiency gains under MCAR or valid inference under MAR. SynPAL addresses these limitations through four steps (Figure 1), detailed in the following subsections.

**Figure 1:**
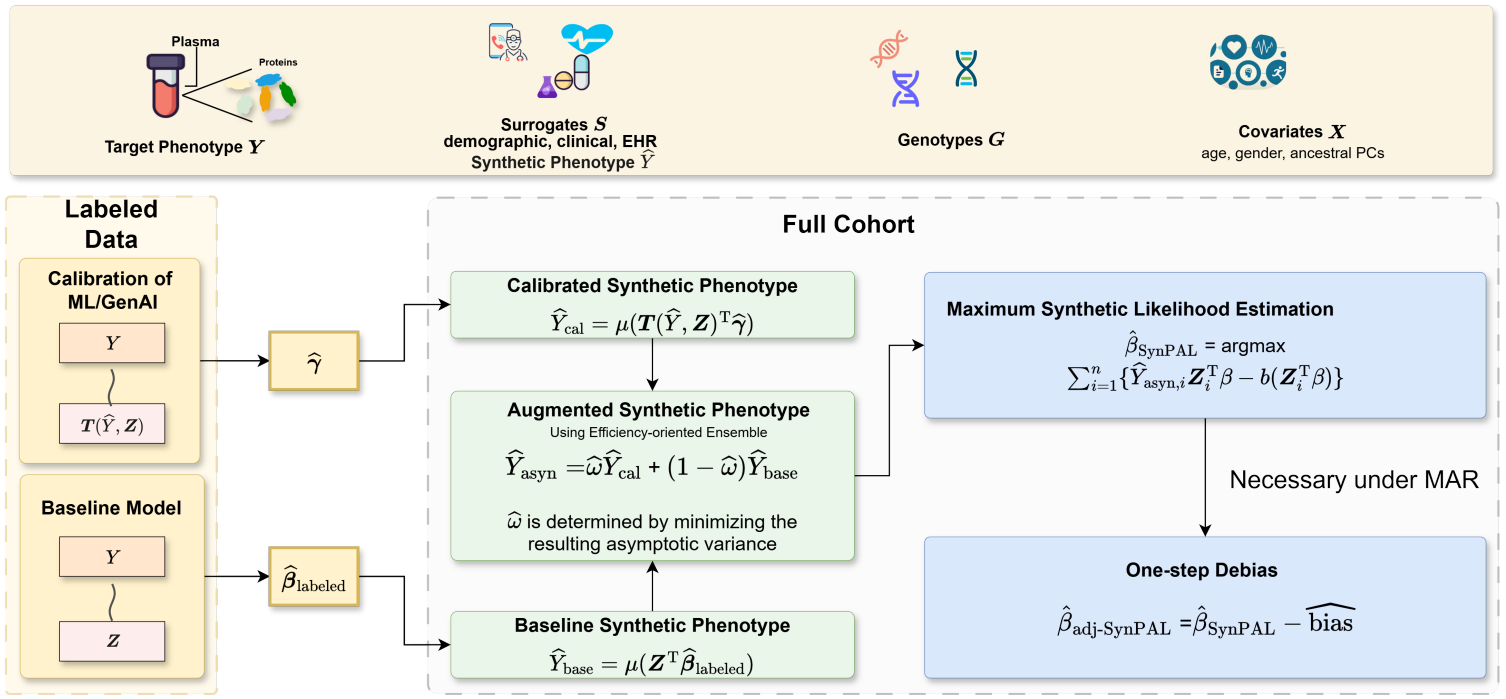
The workflow of the Synthetic Phenotype-Assisted Likelihood (SynPAL) for GWAS with partially observed phenotypes. The target phenotype Y is observed in labeled samples, whereas surrogates **S**, genotypes G, and covariates **X** are available for the full cohort. An ML/GenAI model uses the surrogates to generate/predict the synthetic phenotype Ŷ. EHR stands for electronic health records; PCs stand for principal components.

#### Calibration of the ML/GenAI-Generated Synthetic Phenotype

We fit a GLM of *Y*_*i*_ on *Ŷ*_*i*_ and ***Z***_*i*_ using labeled data and predict *Ŷ*_cal,*i*_ for the full cohort. This step accounts for generative-model misspecification and incorporates information in ***Z***_*i*_.

#### Construction of the Augmented Synthetic Phenotype using Efficiency-Oriented Affine-Mixing Ensemble

Let 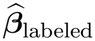 be the labeled-data GLM estimator and 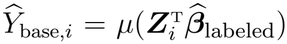 its full-cohort prediction. We form the affine-mixing ensemble (Kozat et al., 2010) 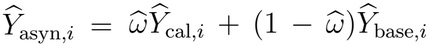, choosing 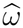 to minimize an estimated asymptotic variance of the genetic-effect estimator. The weight has the closed form in (6).

#### Maximum Augmented Synthetic Phenotype Likelihood Estimation

We estimate ***β*** by maximizing the GLM pseudo-loglikelihood 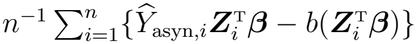. Although this is generally not the true likelihood of *Ŷ*_asyn,*i*_, its maximizer is an AIPW estimator with the properties described in Section 4.4.

#### Accounting for the Estimation Error of the Augmented Synthetic Phenotype

Estimation error in *Ŷ*_asyn,*i*_ can affect the estimator’s asymptotic distribution, particularly under MAR. To account for these estimation errors, we develop a one-step debiasing procedure for the augmented synthetic likelihood estimator, enabling valid inference.

In the following sections, we will elaborate each step in detail.

### 4.2 Calibration of the ML/GenAI-Generated Synthetic Phenotype

As the generative model for 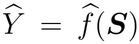 is often misspecified, the ML/AI-generated synthetic phenotype *Ŷ* may neither accurately predict *Y* nor approximate the optimal augmentation term *E*(*Y* |***S, Z***). To accommodate different types of continuous and discrete phenotypes, we calibrate the synthetic phenotype by modeling *Y* as a function of *Ŷ* and ***Z*** to account for misspecification of the generative/prediction model for *Ŷ* by considering a calibration model of the form *µ*{***T*** (*Ŷ*, ***Z***)^T^***γ***}, where ***T*** is a use-specified function vector. The construction of ***T*** will be discussed later. Let 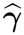 be an estimator of ***γ*** using the labeled data that maximizes

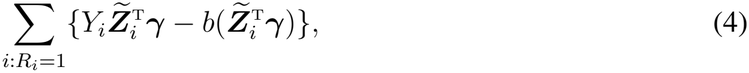

where 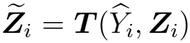. We define 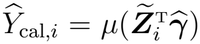 as the *calibrated synthetic phenotype*, which can be constructed for the full cohort. The objective function in (4) is concave and hence can be optimized efficiently. In practice, we model ***T*** (*Ŷ*, ***Z***) as a function of *µ*^−1^(*Ŷ*) and ***Z***, with nonlinear basis functions, such as B-splines, possibly included when greater calibration flexibility is desired. For example, for binary phenotype *Y*, we have *µ*^−1^(*Ŷ*) = *logit*(*Ŷ*), and construct the calibrated synthetic phenotype *Ŷ*_*cal*_ by fitting a logistic regression model of ***Y*** on *logit*(*Ŷ*) and ***Z*** using the labeled data. The inclusion of *µ*^−1^(*Ŷ*) in ***T*** (*Ŷ*, ***Z***) ensures that the calibration model 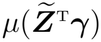 is correctly specified as long as *Ŷ* is correctly specified when *E*(***Y*** | ***S, Z***) = *Ŷ*. We provide as examples the expressions of the calibration model 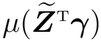 when *Y* is continuous and binary in Remark 1.

#### Remark 1.

*Suppose* ***T*** (*Ŷ*, ***Z***) = {*µ*^−1^(*Ŷ*), ***Z***^T^}^T^. *When Y is continuous and normally distributed, the canonical link function equals the identity function in the linear model and* 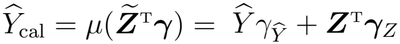. *This model is correctly specified when* (*Y, Ŷ*) *is bivariate normal conditional on* ***Z***, *the conditional covariance matrix does not depend on* ***Z***, *and E*(*Y* | ***Z***) *and E*(*Ŷ* | ***Z***) *are linear in* ***Z*** *(McCaw et al., 2024). For a binary phenotype, Ŷ can be the continuous probability output of a fitted classifier, with* 0 *< Ŷ <* 1. *Then, the canonical link function is the logit function and*

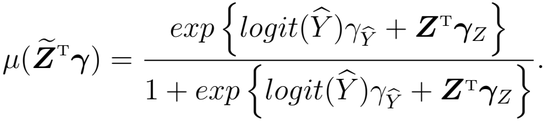

*Such a model is correctly specified when Ŷ* | *Y follows a beta regression model (Ferrari and Cribari-Neto, 2004) and Ŷ* ⫫ ***Z*** | *Y*.

Note that including ***Z*** in ***T*** (*Ŷ*, ***Z***), together with the calibration objective function in (4), ensures that the calibrated synthetic phenotype *Ŷ*_cal,*i*_ satisfies the internal bias calibration (IBC) condition (Firth and Bennett, 1998) defined below, which is essential in ensuring the robustness against the misspecification of the generative ML models for *Ŷ*.

#### Definition 1.

*The prediction q*_*i*_ *of Y*_*i*_, *i* = 1, …, *n, satisfies the internal bias calibration (IBC) condition if* 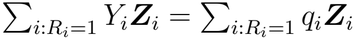.

Specifically, if the prediction 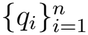 of 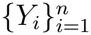 satisfies the IBC condition, then, straightforward calculations show that the MLE of ***β*** calculated by replacing *Y*_*i*_ with *q*_*i*_ in the classical GLM likelihood (1) is an AIPW estimator defined by (3) with *m*_*i*_ = *q*_*i*_ and a constant *π*_*i*_ = *n*_obs_*/n*. This is because the second term in the AIPW EE (3) is equal to 0. Consequently, maximizing the likelihood (1) with the calibrated phenotype *Ŷ*_cal,*i*_ in place of *Y*_*i*_ yields an AIPW estimator of ***β*** that remains doubly robust in the sense that it is consistent under MCAR or under MAR with correctly specified predictions 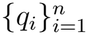. The inclusion of *µ*^−1^(*Ŷ*) and ***Z*** in the calibration model can also be justified under specific parametric models (see Remark 1).

### 4.3 Construction of the Augmented Synthetic Phenotype using Efficiency-oriented Ensemble

In this section, we construct an augmented synthetic phenotype to ensure positive learning and an efficiency gain, such that the resulting estimated genetic effect is guaranteed to be at least as efficient as the estimator using labeled data alone, for continuous and discrete phenotypes. To motivate this construction, we first show that the AIPW estimator by directly using the calibrated synthetic phenotype *Ŷ*_cal,*i*_, i.e., setting *m*_*i*_ = *Ŷ*_cal,*i*_ in the AIPW EE (3), can exhibit negative learning and does not guarantee efficiency gain over the estimator using only labeled data 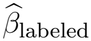 when the calibration model is misspecified.

This point is most transparent through the AIPW representation in (3). Because *Ŷ*_cal,*i*_ satisfies the IBC condition, the MLE based on *Ŷ*_cal,*i*_ in the full cohort is the solution of (3) with 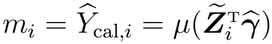 and *π*_*i*_ = *n*_obs_*/n*. Likewise, the labeled-data-only estimator 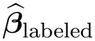 is the solution of (3) with 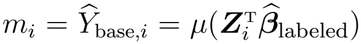 and *π*_*i*_ = *n*_obs_*/n*. We therefore compare these estimators through the efficiency of a generic AIPW estimator.

In GWAS, the target parameter is typically *β*_*G*_, the coefficient corresponding to the genetic effect of interest. Let for any estimator 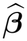 for ***β***, let 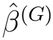 denote it component corresponding to *β*_*G*_. Define 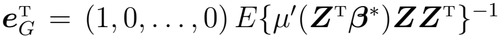, where *µ*^*′*^(·) is the derivative of *µ*(·). Let *π* = *P* (*R* = 1). Suppose *m*_*i*_ = *m*(***S***_*i*_, ***Z***_*i*_) for some function *m*(·). Under MCAR and standard regularity conditions (Tsiatis, 2007), the asymptotic variance of 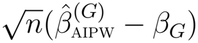 is

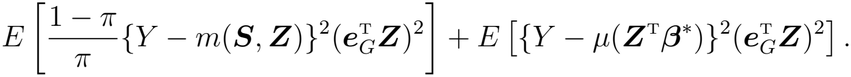

Only the first term depends on *m*(·). This motivates the intrinsic efficiency loss function

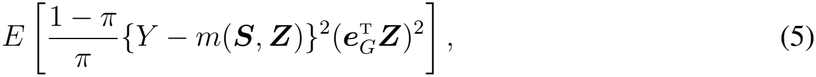

which is minimized by *m*(***S, Z***) = *E*(*Y* | ***S, Z***) (Rubin and van der Laan, 2008).

This characterization explains why the MLE based on the calibrated synthetic phenotype *Ŷ*_cal,*i*_ may not outperform 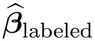. Although the calibration model 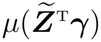 contains the baseline model *µ*(***Z***^T^***β***) as a submodel under the setup of Section 4.2, the calibration parameter ***γ*** is estimated by maximizing the labeled-data calibration loglikelihood in (4), not by minimizing the intrinsic efficiency loss in (5). Hence, the induced augmentation term 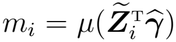 is not guaranteed to yield a smaller asymptotic variance for estimating *β*_*G*_ than the baseline choice 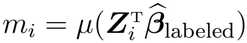.

#### Remark 2.

*The same construction applies to inference on a general linear contrast* ***a***^T^***β***. *It suffices to replace* ***e***_*G*_ *by E*{*µ*^*′*^(***Z***^T^***β***)***ZZ***^T^}^−1^***a***.

#### Remark 3.

*Under MCAR, the relative efficiency of* 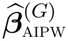 *with respect to* 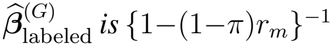, *where*

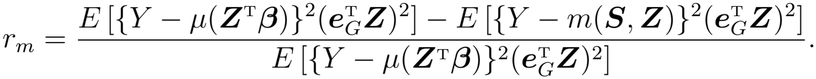

*Thus, r*_*m*_ *is the proportion of the weighted residual variation, with weight* 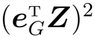, *explained by m*(***S, Z***) *beyond the baseline model µ*(***Z***^T^***β***).

This suggests that, to guarantee efficiency gain over 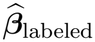, one should combine the calibrated synthetic phenotype *Ŷ*_*cal*_ with the baseline counterpart *Ŷ*_*base*_ constructed using only the labeled data in a manner that directly minimizes (5). To this end, consider the affine-mixing phenotype *ωŶ*_cal,*i*_ + (1 − *ω*) *Ŷ*_base,*i*_. where *ω* minimizes the empirical analogue of (5),

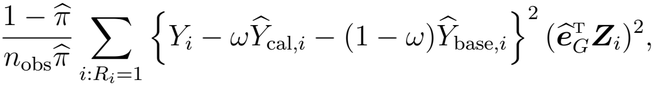

where ***ê***_*G*_ is the first column of 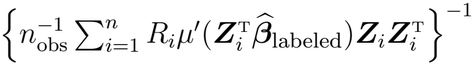. The estimated optimal weight is

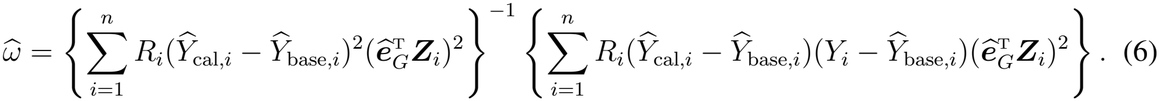

We define the augmented synthetic phenotype *Ŷ*_asyn_ for the full cohort by

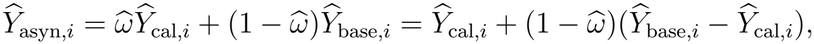

where *i* = 1, · · ·, *n*. This augmented synthetic phenotype augments the calibrated synthetic phenotype by 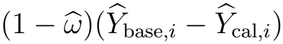, and will serve as the outcome in the augmented synthetic likelihood specified in the next section. Because both *Ŷ*_cal,*i*_ and *Ŷ*_base,*i*_ satisfy the IBC condition, their affine combination *Ŷ*_asyn,*i*_ also satisfies this condition. Therefore, the AIPW estimator by setting *m*_*i*_ = *Ŷ*_asyn,*i*_ is at least as efficient as the estimator 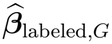 only based on the labeled data, thereby ensuring positive learning. It also retains double robustness in the sense that it is consistent and robust to mispecification of the generative model for the synthetic phenotype *Ŷ* and the calibration model for the calibrated synthetic phenotype *Ŷ*_*cal*_ under MCAR, or under MAR when the augmented synthetic phenotype converges to the true conditional mean *E*(*Y* | ***S, Z***) We will show in the next section that the AIPW estimator using *Ŷ*_asyn,*i*_ can be obtained conveniently by maximizing the augmented synthetic likelihood.

#### Remark 4.

*One could alternatively estimate the calibration parameter* ***γ*** *in* 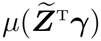 *by directly minimizing the empirical version of* (5) *instead of maximizing the likelihood* (4). *However, under GLMs, this typically leads to a nonconvex optimization problem, which is unattractive in large-scale GWAS. The affine-mixing ensemble construction avoids this difficulty while still targeting the relevant efficiency criterion*.

### 4.4 Estimation by Maximizing the Augmented Synthetic Likelihood

Using the augmented synthetic phenotype *Ŷ*_asyn_, we propose to estimate the regression coefficients ***β*** by maximizing the following augmented synthetic loglikelihood, which is the standard GLM loglikehood (1) with the augmented synthetic phenotype *Ŷ*_asyn,*i*_ in place of *Y*_*i*_,

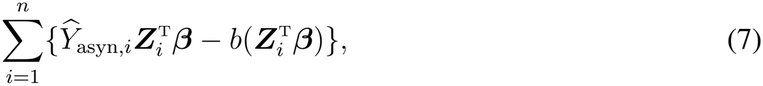

where *b*(·) is a known function associated with the likelihood (1). For example, for binary *Y*_*i*_, one simply needs to run a logistic regression of *Ŷ*_asyn_ on ***Z*** in the full cohort. Function (7) is not the true log-likelihood of the augmented synthetic phenotype *Ŷ*_asyn_ and can be viewed as a pseudo-loglikelihood of *Ŷ*_asyn_. Instead, as discussed at the end of Section 4.2, the augmented synthetic phenotype is constructed so that the maximizer of (7) is identical to the AIPW estimator with *m*_*i*_ = *Ŷ*_asyn,i_. We denote the resulting SynPAL estimator by 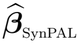. The statistical properties of the proposed procedure therefore follows from that of the corresponding AIPW estimator, while the log-likelihood representation facilitates computation by exploiting the concavity of the canonical GLM log-likelihood. The ensemble step guarantees efficiency at least as high as 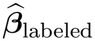 under MCAR. Note that because 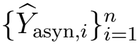 satisfies the IBC condition, replacing *Ŷ*_asyn,*i*_ with *Y*_*i*_ for labeled individuals (*R*_*i*_ = 1) in (7) will give the same SynPAL estimator. In other words, the following two approaches are equivalent: (1) using *Ŷ*_asyn_ as the outcome and regressing it on ***Z*** under the GLM in the full cohort; and (2) using *Y*_*i*_ as the outcome for labeled individuals and *Ŷ*_asyn,*i*_ for unlabeled individuals, and regressing this combined outcome on ***Z*** under the same GLM. Both approaches yield the same SynPAL estimator 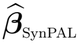. The variance of 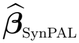 can be estimated by the sandwich estimator based on the AIPW influence function corresponding to 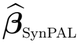. See Supplementary Material Sections S7.2 and S7.3 for the specific expressions.

#### Remark 5

(**Connections between SynPAL and SynSurr)**. *Under linear models, i*.*e*., *E*(*Y* | ***Z***) *is linear*, ***T*** (*Ŷ*, ***Z***) = (*Ŷ*, ***Z***^T^)^T^ *and µ*(·) *is the identity function. Assume that P* (*R* = 1 | ***S, Z***) = *π is a constant and the residual Y* − *m*(***S, Z***) *is independent of* ***Z***, *then the intrinsic efficiency loss function* (5) *becomes* 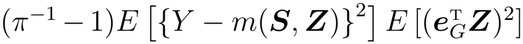, *where the first and third terms in the product are irrelevant to m*(·). *Thus, one can determine ω by minimizing an estimate of the term*

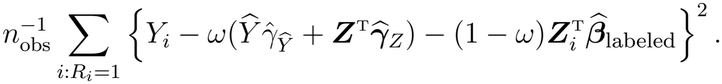

*Leveraging the fact that* 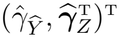 *is the LS regression coefficient of Y on Ŷ*, ***Z***, *it can be seen that* 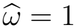 *minimizes the above loss function. It follows that* 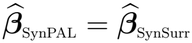 *in this case*.

### 4.5 Handling the Error of the augmented synthetic phenotype under MAR

SynPAL is an AIPW estimator with *m*_*i*_ = *Ŷ*_asyn,*i*_ and is consistent under MCAR or under MAR when the augmented synthetic phenotype consistently estimates *E*(*Y*_*i*_ | ***S***_*i*_, ***Z***_*i*_). However, nuisance-estimation errors may affect its asymptotic normality (Benkeser et al., 2017; Dukes et al., 2024). We address their impact through a one-step update in this section.

As *Ŷ*_asyn,*i*_ is a function of ***S***_*i*_, ***Z***_*i*_, we write 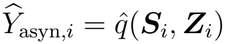 and let 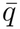 be the probability limit of the function 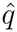. Define 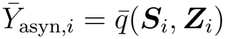. Let

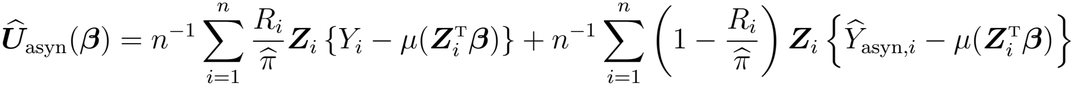

be the estimating function corresponding to the SynPAL estimator and ***U***_asyn_(***β***) the oracle sample version of ***Û***_asyn_(***β***) that replaces 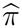 and *Ŷ*_asyn,*i*_ in ***Û***_asyn_(***β***) by *π*^*^ (the asymptotic limit of 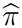) and 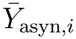, respectively. The solution of ***U***_asyn_(***β***) = **0** is asymptotically normal according to the standard estimating equation theorem (Tsiatis, 2007). Under MCAR, the estimation error in *Ŷ*_asyn_ has only a second-order impact on the resulting estimating equation. Specifically, because *E*(1 − *R/π* | ***S, Z***) = 0, the first-order contribution of this error vanishes in the Taylor expansion of ***Û***_asyn_(***β***) − ***U***_asyn_(***β***). Under MAR, however, the above conditional expectation need not vanish, so the error’s first-order contribution may persist. Consequently, the estimation error in *Ŷ*_asyn_ can affect the asymptotic distribution of 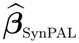 because it may converge to zero at a rate slower than *n*^*−*1*/*2^.

To mitigate this problem, we use 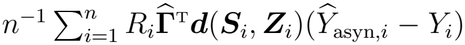 to estimate the bias *E*{***Û***_asyn_(***β***) − ***U***_asyn_(***β***)} caused by the estimation error of the augmented synthetic phenotype where

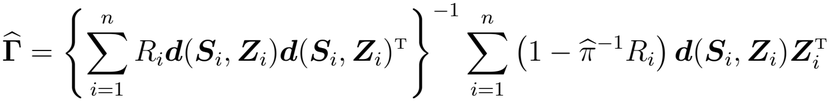

and ***d***(·, ·) is some basis vector (See the Supplemental Material Sections S4 and S7.4). This leads to

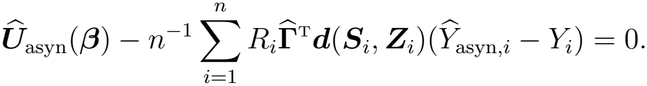

See Supplementary Material S4 for the rationale behind this bias estimate. For computational consideration, we use the one-step update technique to solve the above debiased estimating equation.

Note that the debias is necessary only under MAR. We introduce a debias factor 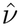 which is constructed by detecting whether the missing mechanism is MCAR or MAR with value ≈ 0 under MCAR and ≈1 under MAR. The resulting adjusted estimator is

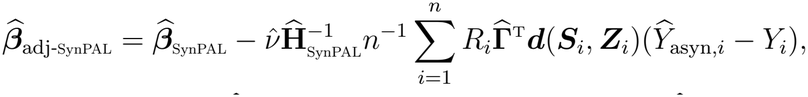

where 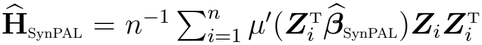. The standard error of 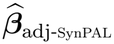 can be estimated by the sandwich estimator in Supplementary Material Section S7.2. We have the following theorem regarding the asymptotic property of 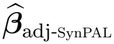.

#### Theorem 1.

*Assume Conditions S1–S3 in Supplementary Material Section S6*.*2 hold. Then*

i. *Under MCAR*, 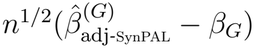 *is asymptotically normal with an asymptotic variance no larger than that of* 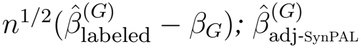 *achieves the semiparametric efficiency bound if the augmented synthetic phenotype model is correctly specified in the sense that* 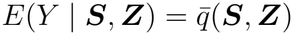
ii. *Under MAR*, 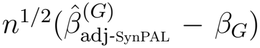 *is asymptotically normal if the augmented synthetic phenotype model is correctly specified in the sense that* 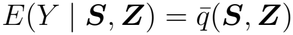.

## 5 Simulation Study

### 5.1 Simulation for Estimation Results

This section numerically compares SynPAL with the methods discussed in Section 3.2, including labeled data-only maximum likelihood (Labeled), API, PPI++, and POPGWAS under different models and missing mechanisms. We generated *X ∼ N* (0, 1), *G ∼* Binomial(2, 0.2), and let ***Z*** = (*G*, 1, *X*)^T^. For linear, logistic, and Poisson models, (*Y, S, R*) were generated as follows:

- *Linear model:* 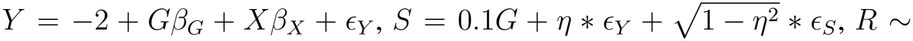 Bernoulli{expit(−1 + *Gπ*_*G*_ + *Sπ*_*S*_)}, *ϵ*_*Y*_ and *ϵ*_*S*_ are independent and follow *N* (0, 1);
- *Logistic model: Y ∼* Bernoulli{expit(−2 + *Gβ*_*G*_ + *Xβ*_*X*_)}, *S ∼* Beta(0.1 + *Y η*, 0.9 − *Y η*), *R ∼* Bernoulli{expit(−1 + *Gπ*_*G*_ + *Sπ*_*S*_)};
- *Poisson loglinear model: Y ∼* Poisson{exp(−2 + *Gβ*_*G*_ + *Xβ*_*X*_)}, *S ∼* Gamma{1, 6*ηY* + 1 − *Y* (−2 + *Gβ*_*G*_ + *Xβ*_*X*_), 6*η*}, *R ∼* Bernoulli{expit(−1 + *Gπ*_*G*_ + *Sπ*_*S*_)}.

In the simulation, we set *Ŷ*= *S, n* = 5000, *β*_*G*_ = 0.2, and *β*_*X*_ = 0.5. The vector ***T*** (*Ŷ*, ***Z***) consists of ***Z*** and a third-order B-spline basis of *Ŷ*. We considered two missing data mechanisms: MCAR (*π*_*G*_ = *π*_*S*_ = 0) and MAR (*π*_*G*_ = −1, *π*_*S*_ = 1.5). Under each mechanism, we further considered two levels of prediction accuracy of the surrogate *S* (*η* = 0.75 and 0.25) where *η* is a parameter that controls the informativeness of *Ŷ*. For the API method, we set *m*_*i*_ and *π*_*i*_ in the AIPW estimating equation (3) to be *Ŷ*_*i*_ and the fitted value in a logistic regression of *R* on *S*, ***Z***. POP-GWAS is excluded under the Poisson model because its paper and package do not consider Poisson regression. We used the adjusted SynPAL estimator 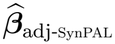 in the simulation study. Figure 2 presents the means and SEs of the *β*_*G*_ estimators across methods and scenarios.

**Figure 2:**
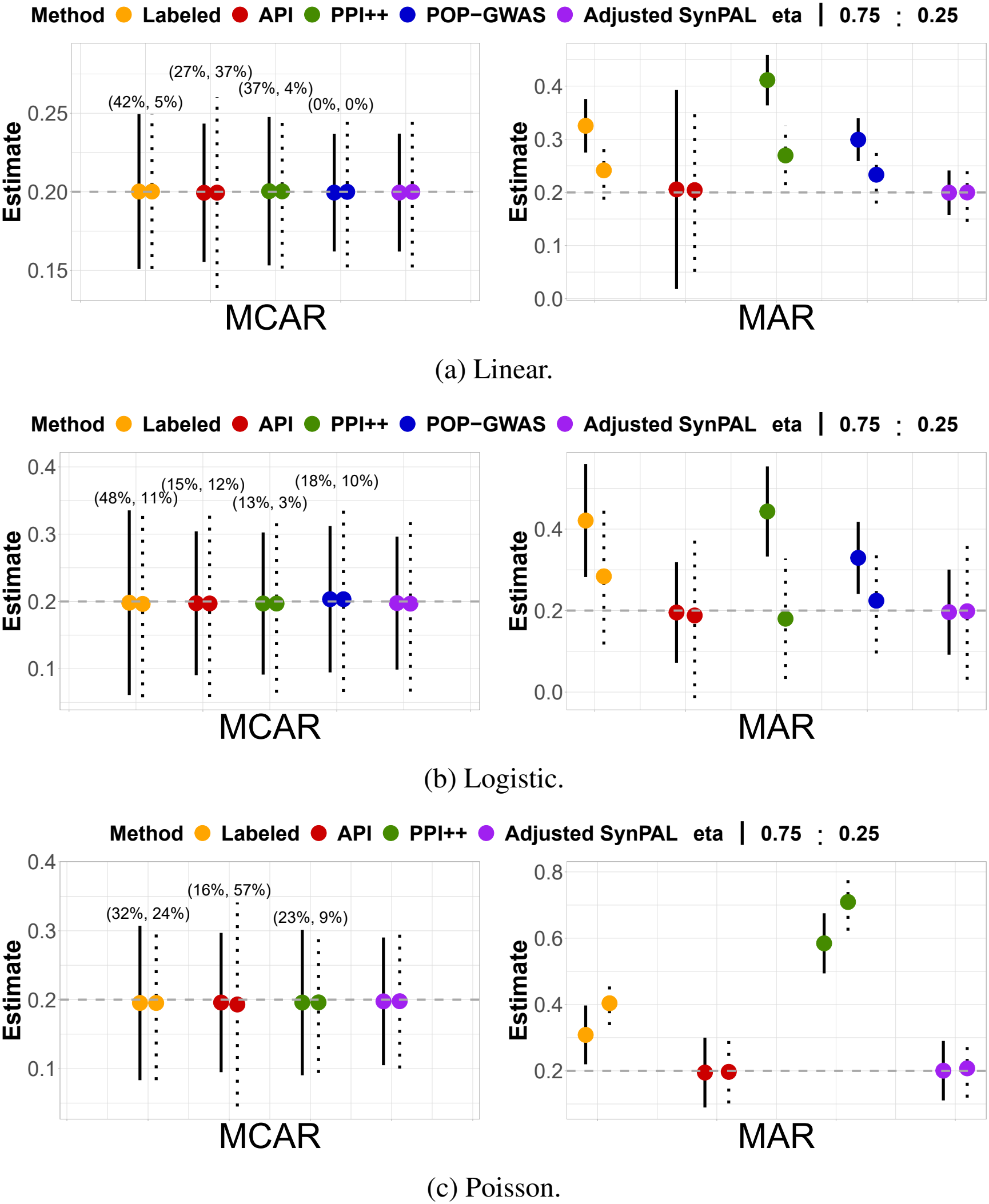
Simulation study results comparing Labeled, PPI++, POP-GWAS, API and Adjusted SynPAL. The mean and SE of different estimates under MCAR (π_G_ = π_S_ = 0) and MAR (π_G_ = − 1, π_S_ = 1.5). Points are means and error bars indicate one SE. The pair of percentages above each comparison method’s MCAR error bars is the efficiency gains of adjusted SynPAL relative to that method for η = 0.75 and 0.25, respectively.

Figure 2 compares SynPAL with existing methods, including the labeled data-only method, PPI++, POP-GWAS and API. Under MCAR, all the methods are unbiased, and SynPAL is the most efficient, with the median relative efficiency gain 23% for *η* = 0.75 and 10% for *η* = 0.25. Under MAR, the labeled data-only method, PPI++, and POP-GWAS are generally biased under MAR. API and adjusted SynPAL yield unbiased estimates across all scenarios. However, API can be less efficient than the standard labeled-data-based method because its pipeline directly plugs in the prediction *Ŷ*, which may be inaccurate. Adjusted SynPAL is more efficient than API across all settings.

Next, we investigate the performance of the confidence intervals based on the unadjusted SynPAL estimator 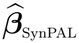 and the adjusted one 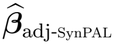. Results under different scenarios are summarized in Table 3. Table 3 shows that the unadjusted and adjusted SynPAL methods produce confidence intervals with coverage rates close to the nominal level and similar widths under MCAR. Under MAR, the adjust SynPAL remains robust in terms of the coverage rate, while the unadjusted version may suffer from undercoverage/overcoverage issues. Subsequently, we use adjusted SynPAL by default.

**Table 3:** Coverage rates and widths of the 95% confidence intervals based on unadjusted and adjusted SynPAL. Green, blue, and red cells indicate the coverage rate is approximately guaranteed at the nominal level, conservative, and anti-conservative, respectively. η = 0.25, 0.75 represents settings with low and high prediction accuracy of the generative model of the synthetic phenotype.

| Mechanism | Method | Criterion | Linear |  | Logistic |  | Poisson loglinear |  |
|  |  |  | *η* = 0.75 | *η* = 0.25 | *η* = 0.75 | *η* = 0.25 | *η* = 0.75 | *η* = 0.25 |
|---|---|---|---|---|---|---|---|---|
| MCAR | Unadjusted SynPAL | Coverage | 94.2% | 94.1% | 94.6% | 94.7% | 94.1% | 94.1% |
|  |  | Width | 0.145 | 0.184 | 0.382 | 0.505 | 0.352 | 0.367 |
|  | Adjusted SynPAL | Coverage | 94.2% | 94.1% | 94.6% | 94.7% | 94.1% | 94.1% |
|  |  | Width | 0.145 | 0.184 | 0.382 | 0.505 | 0.353 | 0.367 |
| MAR | Unadjusted SynPAL | Coverage | 88.1% | 84.6% | 94.5% | 87.4% | 94.6% | 97.1% |
|  |  | Width | 0.130 | 0.159 | 0.387 | 0.482 | 0.309 | 0.308 |
|  | Adjusted SynPAL | Coverage | 94.6% | 94.2% | 95.0% | 94.5% | 94.9% | 95.4% |
|  |  | Width | 0.163 | 0.212 | 0.407 | 0.650 | 0.355 | 0.352 |

### 5.2 Simulation for Association Test with Real Genotype Data

In this section, we compare the empirical performance of the SynPAL methods with the existing methods in terms of type-I error control and power in association tests. We use observed UKBB genotype data for *G* and conduct GWAS analysis. We generate *Y, S, X* in the same way as the logistic setting in Section 5.1. The true values of *β*_*X*_, *π*_*G*_, and *π*_*S*_ are set in the same way as in Section 5.1. We set *β*_*G*_ = 0 under the null, and generate *β*_*G*_ ∼ *N* (0, 0.005) under the alternative. Both *η* = 0.75 and *η* = 0.25 are considered. The proportion of null variants is set to 0.9. We consider 8500 common variants from Chromosome 22, and conduct the association test for each variant using different methods. The simulation run is repeated for 400 times. Each test uses the variant’s UKBB sample size.

Table 4 presents the type-I error and power of Wald tests at 5 × 10^−6^ level based on different methods. All methods can control type I error under MCAR, with SynPAL achieving the highest power. Under MAR, the labeled data-based method, PPI++, and POPGWAS fail to control the type-I error. In contrast, API and SynPAL are able to control type-I error under MAR, and the power of the test based on SynPAL is higher than that based on API.

**Table 4:**
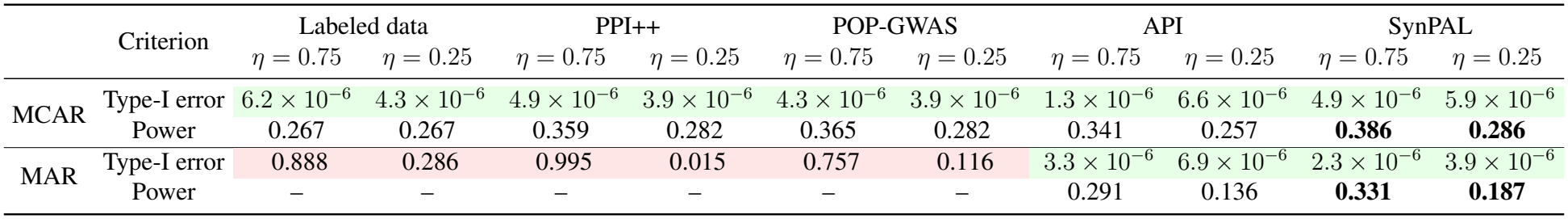
Simulation results of type-I error and power of different methods for binary phenotypes based on genotype data from UKBB. Green and red cells indicate the type-I error is approximately controlled at the nominal level and anti-conservative, respectively.

|  | Criterion | Labeled data |  | PPI++ |  | POP-GWAS |  | API |  | SynPAL |  |
|  |  | *η* = 0.75 | *η* = 0.25 | *η* = 0.75 | *η* = 0.25 | *η* = 0.75 | *η* = 0.25 | *η* = 0.75 | *η* = 0.25 | *η* = 0.75 | *η* = 0.25 |
|---|---|---|---|---|---|---|---|---|---|---|---|
| MCAR | Type-I error | 6.2 × 10<sup>−6</sup> | 4.3 × 10<sup>−6</sup> | 4.9 × 10<sup>−6</sup> | 3.9 × 10<sup>−6</sup> | 4.3 × 10<sup>−6</sup> | 3.9 × 10<sup>−6</sup> | 1.3 × 10<sup>−6</sup> | 6.6 × 10<sup>−6</sup> | 4.9 × 10<sup>−6</sup> | 5.9 × 10<sup>−6</sup> |
|  | Power | 0.267 | 0.267 | 0.359 | 0.282 | 0.365 | 0.282 | 0.341 | 0.257 | **0.386** | **0.286** |
| MAR | Type-I error | 0.888 | 0.286 | 0.995 | 0.015 | 0.757 | 0.116 | 3.3 × 10<sup>−6</sup> | 6.9 × 10<sup>−6</sup> | 2.3 × 10<sup>−6</sup> | 3.9 × 10<sup>−6</sup> |
|  | Power | – | – | – | – | – | – | 0.291 | 0.136 | **0.331** | **0.187** |

## 6 Applications to UKBB datasets

### 6.1 Ablation Analysis (MCAR)

We first applied SynPAL, POP-GWAS (Miao et al., 2024), PPI++ (Angelopoulos et al., 2026), and API to compare their performance across UKBB discrete phenotypes under MCAR. Specifically, we conducted an ablation analysis by randomly masking a proportion of samples with observed phenotypes, treating them as unlabeled. We considered three binary phenotypes including diabetes, breast cancer (female-only), and prostate cancer (male-only). We fitted logistic regression to individual array-genotyped SNPs in approximately 337,208 unrelated White British individuals from the UKBB after quality control (Bycroft et al., 2018). We included age, sex, and five ancestry PCs as covariates. Our GWAS analysis focused on the common variants with minor allele frequencies *>* 0.01. The proportion of missingness was varied from 30%, 50%, and 70%. For breast cancer and prostate cancer, analysis was restricted to the corresponding sex.

We trained a random forest model for predicting each phenotype to construct the synthetic phenotype *Ŷ*, using a set of predictors/surrogates ***S***, including (1) basis indicators: age, sex, genetic PCs, height, body weight, body mass index, blood glucose; (2) self-reported ICD 10 (Data-field 41270) codes; (3) self-reported cancer status (Data-field 20001). The prediction pseudo-*R*^2^ for the three binary phenotypes were 0.28, 0.44, and 0.26, respectively.

Table 5 shows finding counts from GWAS using labeled data and synthetic data-assisted methods. SynPAL consistently identified more SNPs significantly associated with diabetes, breast cancer and prostate cancer, and covered all signals detected by existing methods, under all settings with varying missing rates. For example, for diabetes with 50% missingness, SynPAL identified 370 significant variants, compared with 330 for POP-GWAS, 305 for PPI++, 323 for API, and 265 for labeled-data-only analysis; the full-data analysis identified 639.

**Table 5:** The number of significant genetic variants associated with diabetes, breast cancer, and prostate cancer in GWAS ablation analysis of the UKBB with p < 5 × 10^−8^ with different proportions of missingness under the MCAR setting (n = 313, 007, 170, 846, and 136,571, respectively). The prediction R^2^ indicates the squared Pearson correlation between the true phenotype and the synthetic phenotype computed in the unlabeled data. The largest numbers of significant SNPs across the methods are highlighted in boldface.

| Phenotype | Missing rate | Prediction *R*<sup>2</sup> | Labeled sample size | Number of significant SNPs in GWAS analysis |  |  |  |  |  |
|  |  |  |  | Labeled data | POP-GWAS | PPI++ | API | SynPAL | Full data |
|---|---|---|---|---|---|---|---|---|---|
| Diabetes | 30% | 0.28 | 219,105 | 403 | 450 | 415 | 442 | **486** | 639 |
|  | 50% |  | 156,504 | 265 | 330 | 305 | 323 | **370** |  |
|  | 70% |  | 93,903 | 75 | 130 | 97 | 101 | **154** |  |
| Breast cancer | 50% | 0.44 | 85,423 | 25 | 41 | 44 | 43 | **46** | 84 |
| Prostate cancer | 50% | 0.26 | 68,286 | 50 | 62 | 56 | 58 | **65** | 111 |

### 6.2 GWAS Analysis of Partially Observed Phenotypes (MAR)

In real-world scenarios, missingness is usually related to observed covariates, such as age, sex, educational attainment, alcohol use, and mental and physical health (Fry et al., 2017). For example, participation in four optional assessments of the UKBB, including the food frequency questionnaire (FFQ), physical activity monitoring, the mental health questionnaire, and the aide-memoire, was found to be associated with older age (*p <* 10^−15^), female sex (*p <* 10^−15^), lower body mass index (*p <* 10^−15^) (Tyrrell et al., 2021). Here we analyze 7 binary, count and continuous traits with real missingness in the UKBB. They include 3 binary phenotypes: bipolar and major depression status, online follow-up for experience of pain of gout and rheumatoid arthritis; 3 continuous and 1 count phenotypes related to intelligence. The missing rates range from 65.2% to 78.1% (see Table 6).

**Table 6:** Number of significant genetic variants identified by different methods across different phenotypes (p < 5 × 10^−8^) under MAR settings using the UKBB data. The field codes in the UKBB for each phenotype are in brackets. Prediction R^2^ indicates the five-fold cross-validated R^2^ in the labeled samples. For binary phenotypes, we report Nagelkerke R^2^. For the other data types, we report the squared Pearson correlation.

| Phenotype | Data type | Labeled sample size | Missing rate | Prediction *R*<sup>2</sup> | Number of significant SNPs |  |  |
|  |  |  |  |  | Labeled data | API | SynPAL |
|---|---|---|---|---|---|---|---|
| Bipolar and major depression status (20126) | Binary | 67,302 | 75.1% | 0.15 | 26 | 0 | **60** |
| Ever had gout (120011) | Binary | 109,898 | 65.2% | 0.21 | 58 | 22 | **69** |
| Ever had rheumatoid arthritis (120001) | Binary | 111,228 | 66.8% | 0.11 | 43 | 22 | **50** |
| Intelligence score (20191) | Continuous | 85,897 | 74.1% | 0.15 | 91 | 110 | **152** |
| Numeric memory (20240) | Continuous | 77,391 | 76.6% | 0.04 | 6 | 8 | **11** |
| Duration to complete alphanumeric path (20157) | Continuous | 72,645 | 78.1% | 0.15 | 195 | 78 | **285** |
| Number of symbol digit matches made correctly (20159) | Count | 82,607 | 75.4% | 0.25 | 327 | 337 | **356** |

We first examined missingness patterns in the covariates (age and sex) using the Little’s MCAR test, implemented in the `mcar_test` function in the `naniar` package. Missingness for all considered phenotypes is significantly associated with age and sex (*p <* 2.2 × 10^−16^), providing evidence against MCAR. Therefore, we consider only API and SynPAL, which can provide valid inference under MAR, while PPI and PPI++ are biased under MAR.

We first applied different methods to GWAS of binary phenotypes, including bipolar disorder and major depression (UKB field code 20126). These phenotypes were available for 67,302 individuals, with missingness of 75.1%. Using cross-fitting, we trained predictive models with a wide range of predictors, including sex, age, current employment status, BMI, educational attainment, and overall health rating. Cross-fitting yielded a pseudo-prediction *R*^2^ of 0.15. Adjusted SynPAL using labeled and unlabeled data identified 60 SNPs significantly associated with bipolar and major depression status, 34 undetected using labeled data alone.

Newly identified variants were on chromosomes 6 and 16, including 13 in the major histocompatibility complex (MHC) region (chr6: 28,477,797–33,448,354, GRCh37). Notably, rs13197574, a downstream variant of *ZNF165*, was previously implicated in schizophrenia through fine-mapping analysis (Ren et al., 2021), and *ZNF165* was reported among the top risk genes for major depressive disorder (Liu et al., 2024). This signal was missed using labeled data alone (*p* = 7.0 × 10^−8^), but captured with SynPAL (*p* = 8.8 × 10^−9^). We mapped the 34 newly identified variants to the GWAS Catalog, and 10 were replicated in larger-sample GWAS studies of major depressive disorder (Mei et al., 2022) (Figure 3). In contrast, API identified no significant signals for this phenotype.

**Figure 3:**
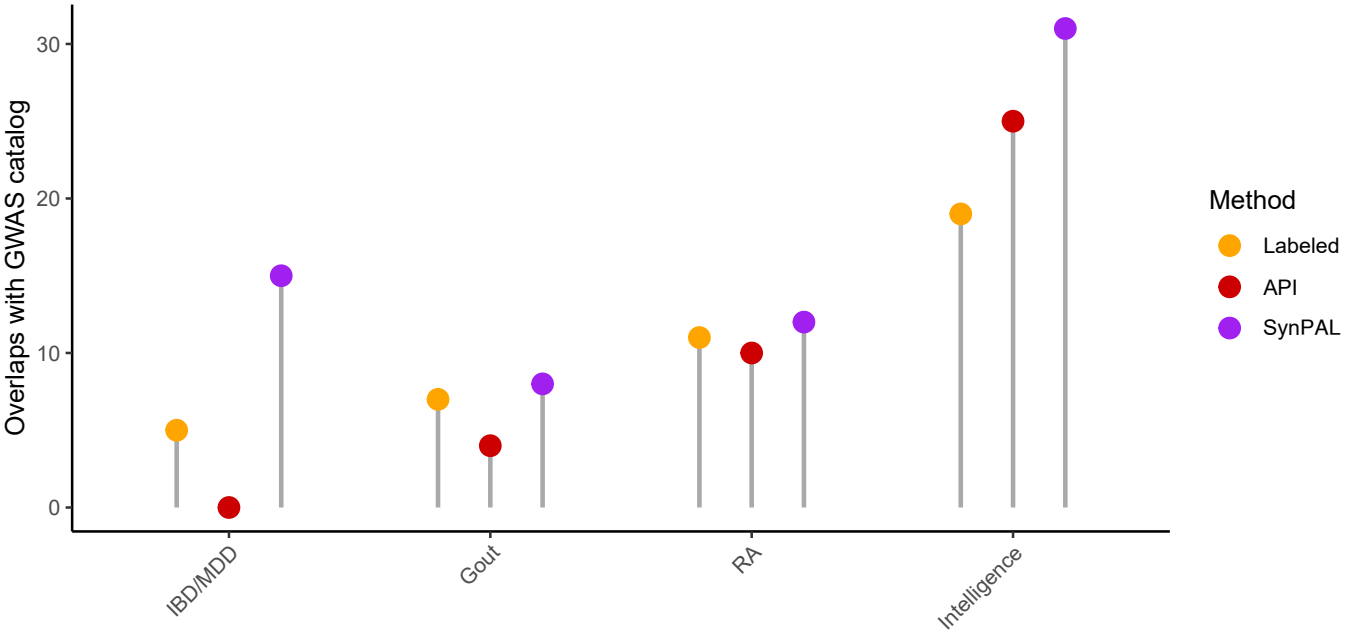
Number of loci overlapping with the GWAS Catalog across four complex traits in the UKBB identified by three methods. IBD/MDD: Bipolar and major depression status; Gout: Ever had gout; RA: Ever had rheumatoid arthritis; Intelligence: Intelligence score.

We further examined two pain-related binary phenotypes (gout and rheumatoid arthritis, Category 100089) from web-based questionnaires (*n* ≈ 110, 000) with missing rates of 65.2% for gout and 66.8% for RA. Our prediction models had pseudo-*R*^2^ values of 0.11 for RA and 0.21 for gout. SynPAL identified a larger number of disease-associated variants than labeled-data-only analyses, whereas API had lower power than even labeled-only analysis (Table 6).

Specifically, SynPAL detected rs1298954, an intronic variant of *PDZK1* on chromosome 1, significantly associated with gout (*p* = 8.5×10^−10^), while no signal on chromosome 1 was observed in the labeled-data analysis. *PDZK1* was previously found associated with serum urate concentration, a major risk factor for gout (Higashino et al., 2016). Several additional loci on chromosome 7, including *BAZ1B* and *BCL7B*, were reported in prior studies (Kawaguchi et al., 2021). We also identified *MLXIPL* and *TBL2*, which are in LD and were reported to exert shared genetic effects on insulin resistance (Lin et al., 2025), a metabolic condition known to elevate uric acid levels and increase gout susceptibility. These signals were missed in the labeled-only analysis. We examined replication of the signals identified by the labeled-data, API, and SynPAL analyses in the GWAS Catalog. SynPAL replicated a larger number of associations than the other two methods (Figure 3). We also applied SynPAL and two existing methods to perform GWAS analysis of four cognitive phenotypes including fluid intelligence score, alphanumeric trail-making duration, number of correct symbol-digit matches, and maximum digits remembered, collected in the UKBB web-based follow-up assessments. For each phenotype, the labeled sample size ranged from approximately 70,000 to 86,000, and the prediction *R*^2^ ranged from 0.04 for numeric memory to 0.25 for the number of symbol digit matches made correctly (Table 6). Across all four intelligence-related phenotypes, SynPAL identified the largest number of genetic variants compared with both the labeled-data-only and API analyses. The API method outperformed the labeled-data analysis for three phenotypes but performed worse for the remaining one.

To evaluate whether the additional associations discovered by SynPAL capture biologically meaningful signals, we performed GWAS Catalog gene-set enrichment analysis testing for overrepresentation of their mapped genes among known trait-associated genes (Figure 4 and Supplementary Material Section S7.5). Across the four intelligence related phenotypes, we identified additional SNPs that reached genome-wide significance with SynPAL but not in the corresponding labeled-data-only GWAS. These SNPs were mapped to 14 unique genes, and we tested whether these genes were overrepresented among genes previously reported to be associated with each GWAS Catalog trait (Watanabe et al., 2017). Specifically, each row in Figure 4 corresponds a trait in the GWAS Catalog, and defines a gene set consisting of its previously reported associated genes. The enrichment was assessed using a hypergeometric test relative to the background gene universe. The strongest enrichments were observed for cognition-related traits, including general cognitive ability and neuropsychiatric disorders (autism spectrum disorder or schizophrenia). Some traits, including cold sores and Stevens-Johnson syndrome/toxic epidermal necrolysis, showed relatively large proportions of overlapping genes despite more modest enrichment significance.

**Figure 4:**
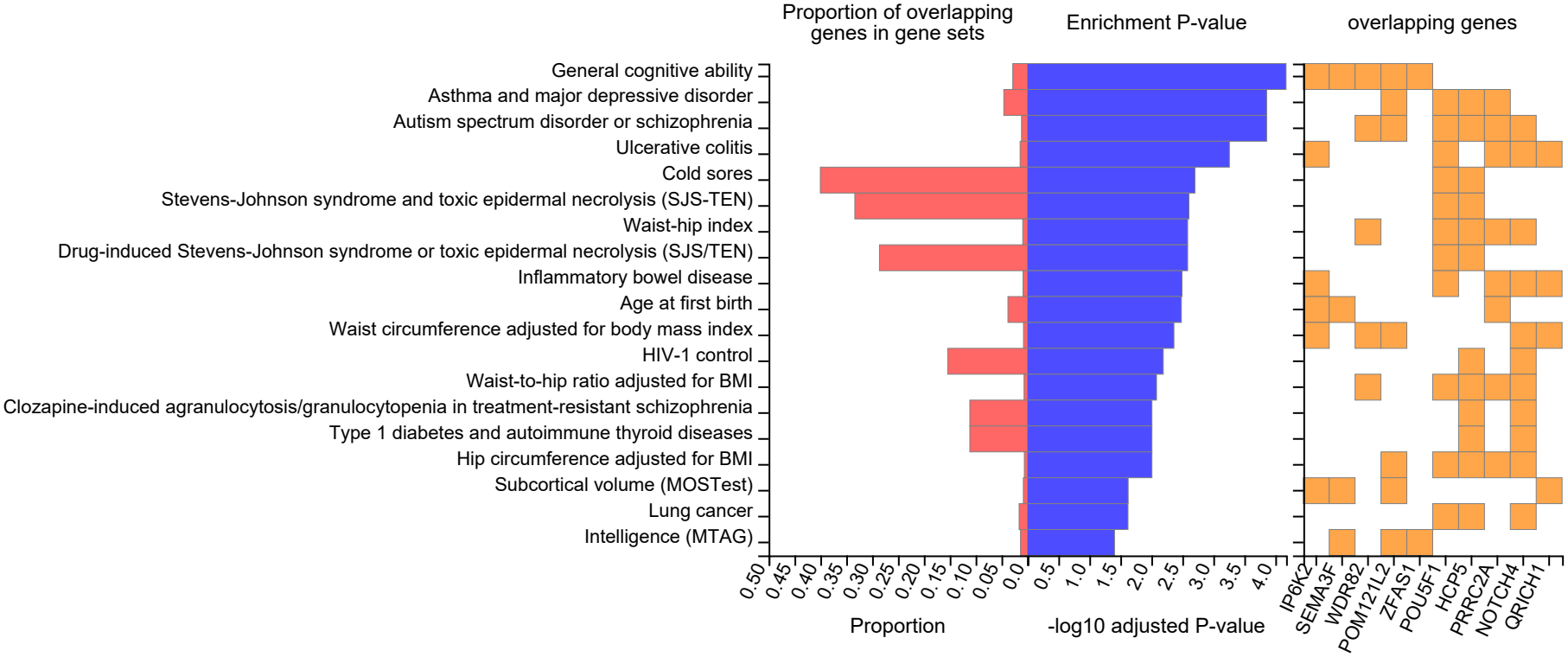
GWAS Catalog gene-set enrichment of the additional 14 genes identified by SynPAL relative to labeled data GWAS across four intelligence-related phenotypes (fluid intelligence score, alphanumeric trail-making duration, number of correct symbol-digit matches, or maximum digits remembered). The 14 tested genes were obtained by mapping SNPs that reached genome-wide significance (p < 5 × 10^−8^) with SynPAL but not in the labeled-data GWAS for at least one of the four phenotypes. These genes were tested for enrichment in GWAS Catalog trait-associated gene sets. Each label on the y-axis denotes a GWAS Catalog trait and represents the corresponding gene set of genes previously reported to be associated with that trait across GWAS analyses. Gene sets with Benjamini-Hochberg-adjusted p < 0.05 and at least two overlapping genes are shown, ordered by enrichment p-value. For each gene set, the left bars show the proportion of genes overlapping the 14 tested genes, the middle bars show the (− log_10_) adjusted p-value, and the filled cells on the right indicate the overlapping genes.

For fluid intelligence score (field code: 20191), SynPAL recovered all variants identified in the labeled-data-only analysis and additionally detected three variants on chromosome 3 and 58 variants on chromosome 6. The chromosome 3 variants are located in *USP4, BSN*, and *SEMA3F*. Overexpression of *USP4* depletes ubiquitinated A2A receptors, increasing functional receptor levels in hippocampal neurons (Milojević et al., 2006); pharmacological manipulation of USPs such as *USP4* has been proposed as a potential therapeutic strategy for neurological disorders Toews (2006); Das et al. (2020). Variants in *BSN*, which encodes the presynaptic protein Bassoon, have been linked to neurodevelopmental disorder with a broad phenotypic spectrum (Guzman et al., 2025).

Most newly identified chromosome 6 variants were in the MHC region, which is associated with hippocampal structure and function, consistent with MHC proteins’ established role in synaptic development and plasticity (Walters et al., 2013). The remaining variants were intronic to *RP11-436D23*.*1*, previously associated with bipolar disorder and intelligence (Shadrin et al., 2020). We replicated the findings for intelligence score in the GWAS Catalog (as no database entries exactly matched for the other three phenotypes) and found that SynPAL achieved 31.6% more replicated signals than the labeled-data-only analysis (Figure 3).

## 7 Discussion

This paper provides a unified framework on synthetic phenotype-assisted semi-supervised inference in GWAS in the presence of missing phenotypes. We first link several recent methods, including PPI, PPI++, POP-GWAS, and SynSurr, to the classical AIPW framework. These connections help clarify the strengths and limitations of existing approaches and, in turn, motivate the development of our proposed method SynPAL. SynPAL enjoys several desirable properties that are particularly important in GWAS applications: it delivers valid inference and guaranteed efficiency improvement over labeled-data-only analysis under MCAR, even when the ML/AI generative model for the synthetic phenotype *Ŷ* is misspecified; it remains valid under MAR when the augmented synthetic phenotype model is correct; it is computationally tractable through routine convex optimization; and it accommodates a broad range of outcome types, including continuous, binary, and count responses. Since these properties are not jointly available in existing methods, SynPAL expands the scope and improves the reliability of ML/AI-assisted inference in practical genome-wide association studies. Simulation studies demonstrate the advantage of SynPAL compared to existing ML/AI-assisted semi-supervised inference methods.

The current SynPAL uses a constant working observation probability throughout the implementation for computational simplicity and stability. Its double robustness therefore has a restricted meaning: the estimator is consistent if either the constant observation-probability model is correct (i.e., MCAR) or the augmented synthetic phenotype converges to the true conditional mean, 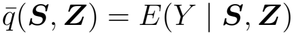. Under MAR with nonconstant observation probabilities, our consistency guarantee relies on the latter condition. Introducing individualized inverse-probability weights may cause sensitivity to small estimated observation probabilities and reduce efficiency compared to using a constant weight when the conditional mean model is correctly specified (and hence individualized weights are unnecessary for consistency), as illustrated by the linear-model example in Supplementary Material Section S5. A natural extension is to estimate 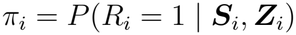 parametrically and incorporate the resulting weights into the calibration and ensemble steps in (4) and (6). This extension would recover the usual AIPW consistency guarantee under MAR when either the observation-probability model or the conditional mean model is correctly specified and a valid inference procedure can be established based on the similar techniques in Section 4.5. Extending SynPAL’s inference guarantees to ML-estimated observation probabilities requires further study, particularly when one nuisance model may be misspecified. Although cross-fitted AIPW inference is established when both nuisance estimates are consistent and the product of their *L*_2_ errors is *o*_*p*_(*n*^−1*/*2^) under suitable regularity conditions (Chernozhukov et al., 2018), consistency of only one nuisance estimate does not by itself ensure valid inference and further bias correction would be needed.

SynPAL may suffer from bias when data are missing not at random (MNAR), that is, when the probability of phenotype missingness depends on the unobserved phenotype itself even after conditioning on observed variables. In such settings, the observed labeled sample may not contain sufficient information to identify the target association parameter without additional assumptions.

Possible extensions include incorporating selection models or auxiliary variables such as instrumental variables or shadow variables. Another useful direction is to develop sensitivity analysis procedures that quantify how association estimates and error-rate control vary under plausible departures from MAR. Such analyses would be particularly valuable in biobank applications, where phenotype availability may depend on disease severity, health-care utilization, follow-up patterns, or study participation behavior. Developing synthetic phenotype-assisted inference procedures that either remain valid under transparent MNAR identifying assumptions or provide interpretable sensitivity analyses is an important direction for future research.

Several methodological questions remain open. First, it would be useful to develop data-adaptive criteria for selecting, evaluating, and combining multiple synthetic phenotype generators, especially when ML/AI models perform differently across traits or subpopulations. Second, the framework focuses on marginal genetic association analysis for common variants; extensions to gene-based tests, rare-variant association analysis, polygenic risk modeling, and multi-phenotype association analysis may further increase the value of synthetic phenotype-assisted inference in large biobanks.

## Data Availability

The biobank data are available from UK Biobank under license; for application to access, see https://www.ukbiobank.ac.uk/use-our-data/apply-for-access/.

## Supplementary Materials

The online supplement presents proofs and additional analysis results.

## Code and Data Availability Statement

The R package to implement SynPAL is available at https://github.com/dolphin0110/SynPAL. The biobank data are available from UK Biobank under license; for application to access, see https://www.ukbiobank.ac.uk/use-our-data/apply-for-access/.

## Declaration of Generative AI Use

Generative AI (GPT-5.6, GPT-6, and GPT-6.2) was used to assist with language refinement and proofreading during manuscript preparation. The authors take full responsibility for the originality, accuracy, and integrity of the work and for all content presented in the manuscript.

## Notes

Ruoyu Wang conducted this work while he was a postdoctoral fellow in the Department of Biostatistics at Harvard T.H. Chan School of Public Health. He is currently an assistant professor in the Department of Statistics and Data Science at Tsinghua University. This work is supported by the National Institutes of Health grants R35CA197449, U01HG012064, U19-CA203654, and P30 ES000002.

### Competing Interest Statement

The authors have declared no competing interest.

### Author Declarations

The study used ONLY openly available human data from UK biobank

