## Supplementary PDF for "A Synthetic Data-Assisted Likelihood Approach for Genome-wide Association Studies with Missing Discrete and Continuous Phenotypes"

[a]Department of Biostatistics, Harvard T.H. Chan School of Public Health, Boston, MA, USA
[b]Department of Statistics, Harvard University, cambridge, MA, USA
[†]Equal contribution
[*]Corresponding author. *Email: xihong_lin@harvard.edu*


#### S1 Details of the Existing Methods Listed in Table 1

##### S1.1 PPI

The PPI method (Angelopoulos et al., 2023) infers $\boldsymbol{\beta}^*$ based on the estimating equation

$$
\begin{aligned}
& n_{\mathrm{obs}}^{-1} \sum_{i=1}^{n} R_i \boldsymbol{Z}_i \left\{ Y_i - \mu(\boldsymbol{Z}_i^{\mathrm{T}} \boldsymbol{\beta}) \right\} \\
& + (n - n_{\mathrm{obs}})^{-1} \sum_{i=1}^{n} (1 - R_i) \boldsymbol{Z}_i \left\{ \widehat{Y}_i - \mu(\boldsymbol{Z}_i^{\mathrm{T}} \boldsymbol{\beta}) \right\} - n_{\mathrm{obs}}^{-1} \sum_{i=1}^{n} R_i \boldsymbol{Z}_i \left\{ \widehat{Y}_i - \mu(\boldsymbol{Z}_i^{\mathrm{T}} \boldsymbol{\beta}) \right\} = \mathbf{0},
\end{aligned}
\tag{S1}
$$

where $\widehat{Y}_i$ is obtained from an ML/AI model pre-trained on an independent dataset. The estimating equation (S1) can be obtained from the generic AIPW estimating equation (2) by taking $\pi_i = n_{\mathrm{obs}}/n$ and $a_i(\boldsymbol{\beta}) = (1 - \pi_i)^{-1} \boldsymbol{Z}_i \left\{ \widehat{Y}_i - \mu(\boldsymbol{Z}_i^{\mathrm{T}} \boldsymbol{\beta}) \right\}$. PPI has an extended version with $\pi_i = P(R_i = 1 \mid \boldsymbol{S}_i, \boldsymbol{Z}_i)$ being the known conditional observation probability, which corresponds to an AIPW estimator with $\pi_i = P(R_i = 1 \mid \boldsymbol{S}_i, \boldsymbol{Z}_i)$ and $a_i(\boldsymbol{\beta}) = (1 - \pi_i)^{-1} \boldsymbol{Z}_i \left\{ \widehat{Y}_i - \mu(\boldsymbol{Z}_i^{\mathrm{T}} \boldsymbol{\beta}) \right\}$.


Ruoyu Wang conducted this work while he was a postdoctoral fellow in the Department of Biostatistics at Harvard T.H. Chan School of Public Health. He is currently an assistant professor in the Department of Statistics and Data Science at Tsinghua University. This work is supported by the National Institutes of Health grants R35CA197449, U01HG012064, U19-CA203654, and P30 ES000002.

##### S1.2 POP-GWAS

Miao et al. (2024) consider a linear model $E(Y \mid \boldsymbol{Z}) = \boldsymbol{Z}^{\mathrm{T}}\boldsymbol{\beta}^*$ and proposed the POP-GWAS estimator

$$\hat{\boldsymbol{\beta}}_{\mathrm{POP}} = \hat{\boldsymbol{\beta}}_{\mathrm{labeled}} - \frac{\hat{r}(n - n_{\mathrm{obs}})}{n}(\hat{\boldsymbol{\alpha}}_{\mathcal{L}} - \hat{\boldsymbol{\alpha}}_{\mathcal{U}}) \tag{S2}$$

using the idea of the calibration estimator (Deville and Särndal, 1992; Chen and Chen, 2000; Hu et al., 2024), where $\hat{r}$ is the sample correlation between $Y_i$ and $\widehat{Y}_i$ based on labeled data after linearly adjusting for $\boldsymbol{X}_i$, $\hat{\boldsymbol{\beta}}_{\mathrm{labeled}} = \left(\sum_{i=1}^n R_i \boldsymbol{Z}_i \boldsymbol{Z}_i^{\mathrm{T}}\right)^{-1} \sum_{i=1}^n R_i \boldsymbol{Z}_i Y_i$ is the estimator of $\boldsymbol{\beta}^*$ using labeled data, $\hat{\boldsymbol{\alpha}}_{\mathcal{L}} = \left(\sum_{i=1}^n R_i \boldsymbol{Z}_i \boldsymbol{Z}_i^{\mathrm{T}}\right)^{-1} \sum_{i=1}^n R_i \boldsymbol{Z}_i \widehat{Y}_i$ and $\hat{\boldsymbol{\alpha}}_{\mathcal{U}} = \left\{\sum_{i=1}^n (1 - R_i) \boldsymbol{Z}_i \boldsymbol{Z}_i^{\mathrm{T}}\right\}^{-1} \sum_{i=1}^n (1 - R_i) \boldsymbol{Z}_i \widehat{Y}_i$ being the regression coefficients of $\widehat{Y}_i$ on $\boldsymbol{Z}_i$ based on labeled and unlabeled data, respectively. Although developed under linear models, POP-GWAS can handle binary outcomes by making some approximations when the effect $\beta_G$ is small (Miao et al., 2024).

To examine the relationship between POP-GWAS and the general AIPW estimator in (3), assume MCAR, a fixed prediction rule, $n_{\mathrm{obs}}/n \to_p \pi \in (0, 1)$, finite fourth moments, and nonsingular design moments. Write $\boldsymbol{\alpha}_Z^* = E(\boldsymbol{Z}\boldsymbol{Z}^{\mathrm{T}})^{-1} E(\boldsymbol{Z}\widehat{Y})$ and let $\hat{\boldsymbol{\alpha}}_Z$ be the LS regression coefficient of $\widehat{Y}_i$ on $\boldsymbol{Z}_i$ based on all the data. Then, we have

$$\begin{aligned}
\hat{\boldsymbol{\beta}}_{\mathrm{POP}} - \boldsymbol{\beta}^* = {} & \left( n^{-1} \sum_{i=1}^n \boldsymbol{Z}_i \boldsymbol{Z}_i^{\mathrm{T}} \right)^{-1} n_{\mathrm{obs}}^{-1} \sum_{i=1}^n R_i \boldsymbol{Z}_i \{ Y_i - \hat{r}(\widehat{Y}_i - \boldsymbol{Z}_i^{\mathrm{T}} \hat{\boldsymbol{\alpha}}_Z) - \boldsymbol{Z}_i^{\mathrm{T}} \hat{\boldsymbol{\beta}}_{\mathrm{labeled}} \} \\
& + \left( n^{-1} \sum_{i=1}^n \boldsymbol{Z}_i \boldsymbol{Z}_i^{\mathrm{T}} \right)^{-1} n^{-1} \sum_{i=1}^n \boldsymbol{Z}_i \left\{ \hat{r}(\widehat{Y}_i - \boldsymbol{Z}_i^{\mathrm{T}} \hat{\boldsymbol{\alpha}}_Z) + \boldsymbol{Z}_i^{\mathrm{T}} \hat{\boldsymbol{\beta}}_{\mathrm{labeled}} \right\} - \boldsymbol{\beta}^* + o_P(1/\sqrt{n}) \\
:= {} & \hat{\boldsymbol{\beta}}_{\mathrm{POP,a}} - \boldsymbol{\beta}^* + o_P(1/\sqrt{n})
\end{aligned} \tag{S3}$$

where $\hat{\boldsymbol{\beta}}_{\mathrm{POP,a}}$ is the solution of (3) with $\pi_i = n_{\mathrm{obs}}/n$, $m_i = \hat{r}(\widehat{Y}_i - \boldsymbol{Z}_i^{\mathrm{T}} \hat{\boldsymbol{\alpha}}_Z) + \boldsymbol{Z}_i^{\mathrm{T}} \hat{\boldsymbol{\beta}}_{\mathrm{labeled}}$ and $\mu(\boldsymbol{Z}^{\mathrm{T}}\boldsymbol{\beta}) = \boldsymbol{Z}^{\mathrm{T}}\boldsymbol{\beta}$. Thus, $\hat{\boldsymbol{\beta}}_{\mathrm{POP}}$ is asymptotically equivalent to an AIPW estimator using $\pi_i$ and $m_i$ under MCAR. When the missing mechanism is MAR, the POP-GWAS estimator is generally not equivalent to this AIPW estimator and can be biased even if the generative model for $\widehat{Y}_i$ is correctly specified as $E(Y_i \mid \boldsymbol{S}_i, \boldsymbol{Z}_i)$.

The PSPS method (Miao and Lu, 2024) extended the idea of the POP-GWAS estimator to tackle more general ML/AI-assisted inference problems. Similar to (S3), the PSPS estimator is asymptotically equivalent to an AIPW estimator under the MCAR mechanism and can be biased under MAR.

##### S1.3 SynSurr

McCaw et al. (2024) propose the SynSurr method that estimates $\boldsymbol{\beta}$ under a linear model by fitting two linear regressions. Let $\hat{\boldsymbol{\gamma}} = (\hat{\gamma}_{\widehat{Y}}, \hat{\boldsymbol{\gamma}}_Z^{\mathrm{T}})^{\mathrm{T}}$ be the LS regression coefficient of $Y_i$ on $(\widehat{Y}_i, \boldsymbol{Z}_i^{\mathrm{T}})^{\mathrm{T}}$ based the labeled data. The SynSurr estimator is given by $\hat{\boldsymbol{\gamma}}_Z + \hat{\gamma}_{\widehat{Y}} \hat{\boldsymbol{\alpha}}_Z$. To build the connection between SynSurr and AIPW, consider the estimating equation (3) with $m_i = \widehat{Y}_i \hat{\gamma}_{\widehat{Y}} + \boldsymbol{Z}_i^{\mathrm{T}} \hat{\boldsymbol{\gamma}}_Z$ and $\pi_i = n_{\mathrm{obs}}/n$. Then, the left-hand side of (3) is

$$
\begin{aligned}
& n^{-1} \sum_{i=1}^{n} \boldsymbol{Z}_i \left( \widehat{Y}_i \hat{\gamma}_{\widehat{Y}} + \boldsymbol{Z}_i^{\mathrm{T}} \hat{\boldsymbol{\gamma}}_Z - \boldsymbol{Z}_i^{\mathrm{T}} \boldsymbol{\beta} \right) + n_{\mathrm{obs}}^{-1} \sum_{i=1}^{n} R_i \boldsymbol{Z}_i (Y_i - \widehat{Y}_i \hat{\gamma}_{\widehat{Y}} - \boldsymbol{Z}_i^{\mathrm{T}} \hat{\boldsymbol{\gamma}}_Z) \qquad \text{(S4)} \\
& = n^{-1} \sum_{i=1}^{n} \boldsymbol{Z}_i \left( \widehat{Y}_i \hat{\gamma}_{\widehat{Y}} + \boldsymbol{Z}_i^{\mathrm{T}} \hat{\boldsymbol{\gamma}}_Z - \boldsymbol{Z}_i^{\mathrm{T}} \boldsymbol{\beta} \right).
\end{aligned}
$$

The second term in (S4) is zero because $(\hat{\gamma}_{\widehat{Y}}, \hat{\boldsymbol{\gamma}}_Z)$ is the LS estimator from regressing $Y_i$ on $\widehat{Y}_i$ and $\boldsymbol{Z}_i$ using the labeled data. Thus the labeled residual term vanishes in this regression. Solving $n^{-1} \sum_{i=1}^{n} \boldsymbol{Z}_i \left( \widehat{Y}_i \hat{\gamma}_{\widehat{Y}} + \boldsymbol{Z}_i^{\mathrm{T}} \hat{\boldsymbol{\gamma}}_Z - \boldsymbol{Z}_i^{\mathrm{T}} \boldsymbol{\beta} \right) = \boldsymbol{0}$, one can get the SynSurr estimator. This suggests that the SynSurr estimator can be obtained by regressing the calibrated synthetic surrogate $\widetilde{Y}_i = \widehat{Y}_i \hat{\gamma}_{\widehat{Y}} + \boldsymbol{Z}_i^{\mathrm{T}} \hat{\boldsymbol{\gamma}}_Z$ on $\boldsymbol{Z}_i$ using the complete data under either MCAR or MAR. Please refer to Supplementary Material Section S3 for detailed comparisons among the bias and efficiency of PPI, POP-GWAS, and SynSurr.

##### S1.4 AIPW with Plug-In Nuisances and Double Machine Learning

The conventional AIPW estimator can be combined with the DML framework (Chernozhukov et al., 2018) to incorporate synthetic surrogates. Specifically, to apply the AIPW with Plug-In nuisances (API) under the DML framework, one fits $E(Y_i \mid \boldsymbol{S}_i, \boldsymbol{Z}_i)$ and $P(R_i = 1 \mid \boldsymbol{S}_i, \boldsymbol{Z}_i)$ using machine learning algorithms and cross-fitting, and replace $m_i$ and $\pi_i$ in the AIPW estimating equation (3) by the ML/AI predictions $\widehat{Y}_i$ and $\widehat{\pi}(\boldsymbol{S}_i, \boldsymbol{Z}_i)$ for $E(Y_i \mid \boldsymbol{S}_i, \boldsymbol{Z}_i)$ and $P(R_i = 1 \mid \boldsymbol{S}_i, \boldsymbol{Z}_i)$, respectively. DML can produce valid inference under both MAR and MCAR. Standard DML inference requires both $\widehat{Y}_i$ and $\widehat{\pi}(\boldsymbol{S}_i, \boldsymbol{Z}_i)$ to converge to their true values with a product of $L_2$ errors of order $o_p(n^{-1/2})$.

Its validity and efficiency gain compared to the labeled data-based method is not guaranteed when either of the machine learning models is misspecified.

#### S2 Refinements of PPI

The implementation of the PPI estimator requires a pretrained machine learning model. When such a model is inaccessible, one needs to split a part of the data to train the model and use the remaining part to implement the PPI estimator, which reduces the sample size. Zrnic and Candès (2024) proposed the cross-PPI to tackle this problem. Specifically, cross-PPI divides the labeled data into $K$ folds with index sets $\mathcal{I}_1, \ldots \mathcal{I}_K$. For $i \in \mathcal{I}_k$, cross-PPI uses $\widehat{Y}_i = f^{(-k)}(\boldsymbol{S}_i, \boldsymbol{Z}_i)$ in (S1) where $f^{(-k)}$ is trained based on labeled units with indices $i \notin \mathcal{I}_k$. For unlabeled units, cross-PPI uses $\widehat{Y}_i = \sum_{k=1}^{K} f^{(-k)}(\boldsymbol{S}_i, \boldsymbol{Z}_i)/K$. Compared to PPI, cross-PPI more effectively exploits the target data in training the prediction model for $Y$. However, it introduces some challenges in statistical inference because it leads to complicated correlations among $\widehat{Y}_i$'s. Such a correlation can be tackled under some stability assumption on the algorithm that produces $f^{(-k)}$ (Zrnic and Candès, 2024).

The PPI estimator is not guaranteed to be more efficient than $\hat{\boldsymbol{\beta}}_{\mathrm{labeled}}$ when $\widehat{Y}_i$ is an inaccurate prediction for $Y_i$. To address this problem, Angelopoulos et al. (2026) proposed the PPI++ estimator which can be obtained by solving the estimating equation

$$n^{-1}\sum_{i=1}^{n} \frac{R_i}{\pi_i} \boldsymbol{Z}_i \left\{Y_i - \mu(\boldsymbol{Z}_i^{\mathrm{T}}\boldsymbol{\beta})\right\} + \lambda n^{-1}\sum_{i=1}^{n} \left(\frac{1 - R_i}{1 - \pi_i} - \frac{R_i}{\pi_i}\right) \boldsymbol{Z}_i \left\{\widehat{Y}_i - \mu(\boldsymbol{Z}_i^{\mathrm{T}}\boldsymbol{\beta})\right\} = \boldsymbol{0}, \tag{S5}$$

with $\pi_i = n_{\mathrm{obs}}/n$ and $\lambda$ a scalar tuning parameter determined by minimizing the asymptotic variance of the resulting estimator. The estimating equation (S5) can be obtained from the AIPW estimating equation (2) by taking $\pi_i = n_{\mathrm{obs}}/n$ and $a_i(\boldsymbol{\beta}) = \lambda(1 - \pi_i)^{-1}\boldsymbol{Z}_i \left\{\widehat{Y}_i - \mu(\boldsymbol{Z}_i^{\mathrm{T}}\boldsymbol{\beta})\right\}$. The PSPA method (Miao et al., 2023) moves a further step to allow the tuning parameter $\lambda$ in (S5) to be a diagonal matrix and determine the tuning parameter by minimizing the asymptotic variance of the resulting estimator. Recently, RePPI (Ji et al., 2025) takes $a_i(\boldsymbol{\beta}) = \Lambda\hat{h}(\widehat{Y}_i, \boldsymbol{Z}_i)$ in (2), where $\hat{h}(\widehat{Y}_i, \boldsymbol{Z}_i)$ is a generic machine learning-based prediction for $\boldsymbol{Z}_i \left\{Y_i - \mu(\boldsymbol{Z}_i^{\mathrm{T}}\hat{\boldsymbol{\beta}}_{\mathrm{labeled}})\right\}$ based on $\widehat{Y}_i, \boldsymbol{Z}_i$ and $\Lambda$ is a tuning matrix chosen to minimize the asymptotic variance of the resulting estimator. Ji et al. (2025) adopted cross-fitting to avoid the overfitting bias (Chernozhukov et al., 2018) induced by the black-box machine learning algorithm to train $\hat{h}(\cdot)$. However, training $\hat{h}$ complicates the computation of RePPI, especially in the context of GWAS, as the machine learning model $\hat{h}$ need to be re-trained for each genotype.

### S3 Bias and Efficiency of Existing Methods under the Linear Model

#### S3.1 Bias of Existing Methods

We have shown that three lines of ML/AI-assisted inference methods, PPI and its extensions, POP-GWAS and its extensions, and SynSurr, all can be viewed as AIPW estimators. In this section, we compare the bias and efficiency of the PPI, POP-GWAS, and SynSurr under the linear model. These comparisons use $\pi_i = n_{\mathrm{obs}}/n$, which converges to $\pi^* = P(R = 1)$ in probability. The principal distinction among these methods lies in their use of different augmented terms $a_i(\boldsymbol{\beta})$. Let $\bar{\boldsymbol{\beta}}$ denote the probability limit of $\hat{\boldsymbol{\beta}}_{\mathrm{labeled}}$, satisfying $E[R\boldsymbol{Z}\{Y - \mu(\boldsymbol{Z}^{\mathrm{T}}\bar{\boldsymbol{\beta}})\}] = \mathbf{0}$. Under MCAR, $\bar{\boldsymbol{\beta}} = \boldsymbol{\beta}^*$; under MAR, these parameters can differ. As discussed in the previous section, all the methods mentioned can be considered special cases of the AIPW estimator. However, the POP-GWAS estimator is only asymptotically equivalent to an AIPW estimator under MCAR. Under MAR, the distributions of $(\widehat{Y}, \boldsymbol{Z})$ can be different in labeled and unlabeled data. Under MAR, the second term on the right-hand side of (S2) need not converge to zero, and the POP-GWAS estimator can be asymptotically biased even if $\hat{\boldsymbol{\beta}}_{\mathrm{labeled}}$ is asymptotically unbiased. On the other hand, all other above methods are asymptotically unbiased provided that either $\pi_i$ or $a_i(\boldsymbol{\beta})$ is correctly specified. $\pi_i$ is correctly specified when the missing mechanism is MCAR. Under this condition, all the aforementioned estimators achieve asymptotic unbiasedness. When the missingness depends on $(\boldsymbol{S}, \boldsymbol{Z})$, $\pi_i$ is misspecified and a sufficient condition for asymptotic unbiasedness is correct specification of $a_i(\boldsymbol{\beta})$ or $m_i$. Suppose $m_i \to m_*(\boldsymbol{S}_i, \boldsymbol{Z}_i)$ in probability for some function $m_*$. Under MAR, an estimator is asymptotically unbiased when $m_*(\boldsymbol{S}, \boldsymbol{Z}) = E(Y \mid \boldsymbol{S}, \boldsymbol{Z})$. At $\boldsymbol{\beta}^*$, with $0 < \pi^* < 1$, the probability limits $m_*$ for the labeled-data estimator, PPI, and SynSurr are $m_{\mathrm{labeled}}(\boldsymbol{S}, \boldsymbol{Z}) = \boldsymbol{Z}^{\mathrm{T}}\bar{\boldsymbol{\beta}}$, $m_{\mathrm{PPI}}(\boldsymbol{S}, \boldsymbol{Z}) = (\widehat{Y} - \pi^* \boldsymbol{Z}^{\mathrm{T}}\boldsymbol{\beta}^*)/(1 - \pi^*)$, and $m_{\mathrm{SynSurr}}(\boldsymbol{S}, \boldsymbol{Z}) = \widehat{Y}\gamma^*_{\widehat{Y}} + \boldsymbol{Z}^{\mathrm{T}}\boldsymbol{\gamma}^*_Z$, where $(\gamma^*_{\widehat{Y}}, \boldsymbol{\gamma}^{*\mathrm{T}}_Z)^{\mathrm{T}}$ is the population LS regression coefficient of $Y$ on $\widehat{Y}$ and $\boldsymbol{Z}$ conditional on $R = 1$. Notice that $m_{\mathrm{SynSurr}}(\boldsymbol{S}, \boldsymbol{Z})$ is correctly specified for $E(Y \mid \boldsymbol{S}, \boldsymbol{Z})$ if either $m_{\mathrm{labeled}}(\boldsymbol{S}, \boldsymbol{Z})$ or $m_{\mathrm{PPI}}(\boldsymbol{S}, \boldsymbol{Z})$ is correctly specified for $E(Y \mid \boldsymbol{S}, \boldsymbol{Z})$, and it can still be correctly specified even if both $m_{\mathrm{labeled}}(\boldsymbol{S}, \boldsymbol{Z})$ and $m_{\mathrm{PPI}}(\boldsymbol{S}, \boldsymbol{Z})$ are misspecified. In this sense, SynSurr is more robust to bias issue compared to the labeled-data estimator and PPI.

##### S3.2 Efficiency of Existing Methods

The labeled-data estimator, PPI, POP-GWAS and SynSurr are all asymptotically unbiased under MCAR. Next, we compare their efficiency under MCAR with $\pi = \pi^* \in (0, 1)$. For illustration, suppose all nonconstant variables are centered, the variable of interest $G$ is scalar and independent of the covariate $\boldsymbol{X}$, and $E(Y \mid \boldsymbol{S}, \boldsymbol{Z})$ is linear in $(\widehat{Y}, \boldsymbol{Z}^{\mathrm{T}})^{\mathrm{T}}$. Then, the asymptotic variance of their $\sqrt{n}$-scaled genetic-effect estimates can be expressed in the unified form

$$(\pi^{-1} - 1)E(G^2)^{-2}\mathsf{Var}[\{Y - m_*(\boldsymbol{S}, \boldsymbol{Z})\}G] + E(G^2)^{-2}E\left[(Y - \boldsymbol{Z}^{\mathrm{T}}\boldsymbol{\beta}^*)^2G^2\right].$$

Using $n_{\mathrm{obs}}/n$ in place of $\pi$ centers the residual contribution $\{Y - m_*(\boldsymbol{S}, \boldsymbol{Z})\}G$ in the influence function. The variance equals its second moment for the internally calibrated SynPAL predictions in Section 4.3. All terms except for $\mathsf{Var}[\{Y - m_*(\boldsymbol{S}, \boldsymbol{Z})\}G]$ are shared by all methods. Thus, to compare the efficiency of different methods, it suffices to compare the variance of the weighted prediction error $\mathsf{Var}[\{Y - m_*(\boldsymbol{S}, \boldsymbol{Z})\}G]$ of the prediction model (implicitly) adopted in different methods. For the labeled-data estimator, PPI, POP-GWAS, and SynSurr, $m_*(\boldsymbol{S}, \boldsymbol{Z})$ equals to $m_{\mathrm{labeled}}(\boldsymbol{S}, \boldsymbol{Z}) = \boldsymbol{Z}^{\mathrm{T}}\boldsymbol{\beta}^*$, $m_{\mathrm{PPI}}(\boldsymbol{S}, \boldsymbol{Z}) = (\widehat{Y} - \pi\boldsymbol{Z}^{\mathrm{T}}\boldsymbol{\beta}^*)/(1 - \pi)$, $m_{\mathrm{POP}}(\boldsymbol{S}, \boldsymbol{Z}) = r^*_{\widehat{Y}}\{\widehat{Y} - \boldsymbol{Z}^{\mathrm{T}}\boldsymbol{\alpha}^*_Z\} + \boldsymbol{Z}^{\mathrm{T}}\boldsymbol{\beta}^*$, and $m_{\mathrm{SynSurr}}(\boldsymbol{S}, \boldsymbol{Z}) = \widehat{Y}\gamma^*_{\widehat{Y}} + \boldsymbol{Z}^{\mathrm{T}}\boldsymbol{\gamma}^*_Z$, where $r^*_{\widehat{Y}}$ is the correlation between $Y$ and $\widehat{Y}$ after linearly adjusting for $\boldsymbol{X}$. When the prediction performance of $\widehat{Y}$ is poor, $\mathsf{Var}[\{Y - m_{\mathrm{PPI}}(\boldsymbol{S}, \boldsymbol{Z})\}G]$ may be larger than $E\left[(Y - \boldsymbol{Z}^{\mathrm{T}}\boldsymbol{\beta}^*)^2 G^2\right]$, which implies that PPI may lose efficiency compared to the labeled-data estimator. $m_{\mathrm{POP}}$ adds the residual from projecting $\widehat{Y}$ on $\boldsymbol{Z}$ to $m_{\text{labeled}}$, weighted by the correlation coefficient $r^*_{\widehat{Y}}$. Note that

$$\mathsf{Var}[\{Y - m_*(\boldsymbol{S}, \boldsymbol{Z})\}G] = E\left[\{Y - E(Y \mid \boldsymbol{S}, \boldsymbol{Z})\}^2 G^2\right] + \mathsf{Var}[\{m_*(\boldsymbol{S}, \boldsymbol{Z}) - E(Y \mid \boldsymbol{S}, \boldsymbol{Z})\}G]$$

and hence the conditional mean $E(Y \mid \boldsymbol{S}, \boldsymbol{Z})$ minimizes $\mathsf{Var}[\{Y - m_*(\boldsymbol{S}, \boldsymbol{Z})\}G]$ over all possible functions $m_*(\cdot)$. The model $m_{\text{SynSurr}}$ adopted in SynSurr is the conditional mean when the linear model between $Y$ and $(\widehat{Y}, \boldsymbol{Z}^{\mathrm{T}})^{\mathrm{T}}$ is correctly specified. Thus, SynSurr is at least as efficient as the labeled-data estimator, PPI, and POP-GWAS in this case. Although $m_{\text{POP}}(\boldsymbol{S}, \boldsymbol{Z})$ is also a linear model between $Y$ and $(\widehat{Y}, \boldsymbol{Z}^{\mathrm{T}})^{\mathrm{T}}$, the coefficient in $m_{\text{POP}}(\boldsymbol{S}, \boldsymbol{Z})$ is not the optimal one except for some special cases. Specifically, suppose the linear model between $Y$ and $(\widehat{Y}, \boldsymbol{Z}^{\mathrm{T}})^{\mathrm{T}}$ is correctly specified, the coefficients of $G$ in $\boldsymbol{\gamma}^*_Z$ is zero, and the variances of $Y$ and $\widehat{Y}$ after linearly adjusting for $\boldsymbol{X}$ are identical. Then, we have $E(Y \mid \boldsymbol{S}, \boldsymbol{Z}) = m_{\text{POP}}(\boldsymbol{S}, \boldsymbol{Z}) = m_{\text{SynSurr}}(\boldsymbol{S}, \boldsymbol{Z})$ and hence both POP-GWAS and SynSurr achieve the optimal efficiency over all AIPW estimators with different choices of $m$ and attain the semiparametric efficiency bound (Tsiatis, 2007).

#### S4 A New One-step Update Technique to Eliminate the Impact of the Estimation Error in the synthetic phenotypes

For the SynPAL estimator, the estimation error of the sample labeling fraction $\widehat{\pi} = n_{\text{obs}}/n$ has minimal effect because its convergence rate is $n^{-1/2}$ and uncertainty is easy to handle. Let $\widetilde{\boldsymbol{U}}_{\text{asyn}}(\boldsymbol{\beta})$ be the estimating function that replaces $\widehat{\pi}$ in $\widehat{\boldsymbol{U}}_{\text{asyn}}(\boldsymbol{\beta})$ by its probability limit $\pi^*$. The Taylor's expansion with respect to $\widehat{\pi}$ gives

$$\widehat{\boldsymbol{U}}_{\text{asyn}}(\boldsymbol{\beta}) - \widetilde{\boldsymbol{U}}_{\text{asyn}}(\boldsymbol{\beta}) = -n^{-1} \sum_{i=1}^{n} \frac{R_i}{(\pi^*)^2} \boldsymbol{Z}_i (Y_i - \widehat{Y}_{\text{asyn},i})(\widehat{\pi} - \pi^*) + o_P(\widehat{\pi} - \pi^*). \tag{S6}$$

Note that $\sum_{i=1}^{n} R_i \boldsymbol{Z}_i (Y_i - \widehat{Y}_{\text{asyn},i}) = \boldsymbol{0}$ by the construction of $\widehat{Y}_{\text{asyn},i}$ and $\widehat{\pi} - \pi^* = O_P(n^{-1/2})$. In fact, $\widehat{\boldsymbol{U}}_{\text{asyn}}(\boldsymbol{\beta}) - \widetilde{\boldsymbol{U}}_{\text{asyn}}(\boldsymbol{\beta}) = \boldsymbol{0}$ which implies the estimation error of $\widehat{\pi}$ is negligible.

On the other hand, the estimation error in the synthetic phenotype $\widehat{Y}_{\text{asyn},i}$ is more problematic because it involves black-box ML algorithms whose convergence rate can be slower than the parametric rate $1/\sqrt{n}$ and uncertainty is hard to characterize. Notice that

$$\widetilde{\boldsymbol{U}}_{\text{asyn}}(\boldsymbol{\beta}) - \boldsymbol{U}_{\text{asyn}}(\boldsymbol{\beta}) = n^{-1} \sum_{i=1}^{n} \left(1 - \frac{R_i}{\pi^*}\right) \boldsymbol{Z}_i (\widehat{Y}_{\text{asyn},i} - \bar{Y}_{\text{asyn},i}).$$

For the following calculation, view $\widehat{Y}_{\mathrm{asyn},i}$ as a deterministic function of $\boldsymbol{S}_i, \boldsymbol{Z}_i$. For same-sample fits, the proof in Section S6.2 controls the additional empirical-process term using Condition S3(ii). Then, under MCAR, conditional on $\{(\boldsymbol{S}_i, \boldsymbol{Z}_i)\}_{i=1}^n$, $\widetilde{\boldsymbol{U}}_{\mathrm{asyn}}(\boldsymbol{\beta}) - \boldsymbol{U}_{\mathrm{asyn}}(\boldsymbol{\beta})$ is mean zero because

$$E\left\{\left(1 - \frac{R_i}{\pi^*}\right)\boldsymbol{Z}_i \,\middle|\, \widehat{Y}_{\mathrm{asyn},i} - \bar{Y}_{\mathrm{asyn},i}\right\} = \mathbf{0} \tag{S7}$$

and its variance is

$$\begin{aligned}
& n^{-2}\sum_{i=1}^n \mathsf{Var}(1 - R_i/\pi^* \mid \boldsymbol{S}_i, \boldsymbol{Z}_i)\boldsymbol{Z}_i\boldsymbol{Z}_i^{\mathrm{T}}\{\widehat{Y}_{\mathrm{asyn},i} - \bar{Y}_{\mathrm{asyn},i}\}^2 \\
& \preceq n^{-1}\max_i |\widehat{Y}_{\mathrm{asyn},i} - \bar{Y}_{\mathrm{asyn},i}|^2 \left\{n^{-1}\sum_{i=1}^n \mathsf{Var}\left(1 - \frac{R_i}{\pi^*} \,\middle|\, \boldsymbol{S}_i, \boldsymbol{Z}_i\right)\boldsymbol{Z}_i\boldsymbol{Z}_i^{\mathrm{T}}\right\} = o_P(n^{-1}),
\end{aligned}$$

respectively, implying $\widetilde{\boldsymbol{U}}_{\mathrm{asyn}}(\boldsymbol{\beta}) - \boldsymbol{U}_{\mathrm{asyn}}(\boldsymbol{\beta}) = o_P(n^{-1/2})$ and therefore the SynPAL estimator is asymptotically normal and has the same asymptotic distribution as the solution of $\boldsymbol{U}_{\mathrm{asyn}}(\boldsymbol{\beta}) = \mathbf{0}$. However, under MAR, the relationship (S7) no longer holds and the bias $E\{\widetilde{\boldsymbol{U}}_{\mathrm{asyn}}(\boldsymbol{\beta}) - \boldsymbol{U}_{\mathrm{asyn}}(\boldsymbol{\beta})\}$ is not of order $o_P(n^{-1/2})$ in general even when the synthetic phenotype is correctly specified in the sense that $\bar{Y}_{\mathrm{asyn},i} = E(Y_i \mid \boldsymbol{S}_i, \boldsymbol{Z}_i)$.

Next, we propose a one-step debias procedure to mitigate the problem. Suppose $\bar{Y}_{\mathrm{asyn},i} = E(Y_i \mid \boldsymbol{S}_i, \boldsymbol{Z}_i)$ and $\widehat{Y}_{\mathrm{asyn},i} - \bar{Y}_{\mathrm{asyn},i}$ can be approximated well by $\boldsymbol{b}(\boldsymbol{S}_i, \boldsymbol{Z}_i)^{\mathrm{T}}\boldsymbol{\delta}$ for some function vector $\boldsymbol{b}(\cdot, \cdot)$ and coefficient $\boldsymbol{\delta}$. Please refer to Supplementary Material Section S7.4 for the specific choice of $\boldsymbol{b}(\cdot, \cdot)$ we recommend in implementation. Define

$$\boldsymbol{\Gamma} = E\left\{R\boldsymbol{b}(\boldsymbol{S}, \boldsymbol{Z})\boldsymbol{b}(\boldsymbol{S}, \boldsymbol{Z})^{\mathrm{T}}\right\}^{-1} E\left\{\left(1 - \frac{R}{\pi^*}\right)\boldsymbol{b}(\boldsymbol{S}, \boldsymbol{Z})\boldsymbol{Z}^{\mathrm{T}}\right\}.$$

Then,

$$\begin{aligned}
E\{\widetilde{\boldsymbol{U}}_{\mathrm{asyn}}(\boldsymbol{\beta}) - \boldsymbol{U}_{\mathrm{asyn}}(\boldsymbol{\beta})\} &= E\left\{n^{-1}\sum_{i=1}^n \left(1 - \frac{R_i}{\pi^*}\right)\boldsymbol{Z}_i(\widehat{Y}_{\mathrm{asyn},i} - \bar{Y}_{\mathrm{asyn},i})\right\} \\
&\approx E\left\{\left(1 - \frac{R}{\pi^*}\right)\boldsymbol{Z}\boldsymbol{b}(\boldsymbol{S}, \boldsymbol{Z})^{\mathrm{T}}\boldsymbol{\delta}\right\} \\
&= E\left\{R\boldsymbol{\Gamma}^{\mathrm{T}}\boldsymbol{b}(\boldsymbol{S}, \boldsymbol{Z})\boldsymbol{b}(\boldsymbol{S}, \boldsymbol{Z})^{\mathrm{T}}\boldsymbol{\delta}\right\} \\
&\approx E\left\{R\boldsymbol{\Gamma}^{\mathrm{T}}\boldsymbol{b}(\boldsymbol{S}, \boldsymbol{Z})(\hat{q}(\boldsymbol{S}, \boldsymbol{Z}) - Y)\right\}.
\end{aligned}$$

Thus, the bias $E\{\widetilde{\boldsymbol{U}}_{\text{asyn}}(\boldsymbol{\beta}) - \boldsymbol{U}_{\text{asyn}}(\boldsymbol{\beta})\}$ can be estimated by

$$n^{-1}\sum_{i=1}^{n} R_i \widehat{\boldsymbol{\Gamma}}^{\mathrm{T}} \boldsymbol{b}(\boldsymbol{S}_i, \boldsymbol{Z}_i)(\widehat{Y}_{\text{asyn},i} - Y_i),$$

where

$$\widehat{\boldsymbol{\Gamma}} = \left\{\sum_{i=1}^{n} R_i \boldsymbol{b}(\boldsymbol{S}_i, \boldsymbol{Z}_i)\boldsymbol{b}(\boldsymbol{S}_i, \boldsymbol{Z}_i)^{\mathrm{T}}\right\}^{-1} \sum_{i=1}^{n}\left(1 - \frac{R_i}{\widehat{\pi}}\right)\boldsymbol{b}(\boldsymbol{S}_i, \boldsymbol{Z}_i)\boldsymbol{Z}_i^{\mathrm{T}}.$$

These observations motivate the debiased estimating equation

$$\begin{aligned} & n^{-1}\sum_{i=1}^{n}\frac{R_i}{\widehat{\pi}}\boldsymbol{Z}_i\left\{Y_i - \mu(\boldsymbol{Z}_i^{\mathrm{T}}\boldsymbol{\beta})\right\} + n^{-1}\sum_{i=1}^{n}\left(1 - \frac{R_i}{\widehat{\pi}}\right)\boldsymbol{Z}_i\left\{\widehat{Y}_{\text{asyn},i} - \mu(\boldsymbol{Z}_i^{\mathrm{T}}\boldsymbol{\beta})\right\} \\ & - n^{-1}\sum_{i=1}^{n} R_i \widehat{\boldsymbol{\Gamma}}^{\mathrm{T}} \boldsymbol{b}(\boldsymbol{S}_i, \boldsymbol{Z}_i)(\widehat{Y}_{\text{asyn},i} - Y_i) = \boldsymbol{0}. \end{aligned} \tag{S8}$$

Instead of directly solving (S8), we propose to employ the following one-step update estimator

$$\hat{\boldsymbol{\beta}}_{\text{SynPAL}} - \widehat{\mathbf{H}}_{\text{SynPAL}}^{-1} n^{-1}\sum_{i=1}^{n} R_i \widehat{\boldsymbol{\Gamma}}^{\mathrm{T}} \boldsymbol{b}(\boldsymbol{S}_i, \boldsymbol{Z}_i)(\widehat{Y}_{\text{asyn},i} - Y_i)$$

for computational considerations, where

$$\widehat{\mathbf{H}}_{\text{SynPAL}} = n^{-1}\sum_{i=1}^{n}\mu'(\boldsymbol{Z}_i^{\mathrm{T}}\hat{\boldsymbol{\beta}}_{\text{SynPAL}})\boldsymbol{Z}_i\boldsymbol{Z}_i^{\mathrm{T}}.$$

The one-step update is necessary only when the missing is not completely at random. Thus, we propose the adjusted estimator as

$$\hat{\boldsymbol{\beta}}_{\text{adj-SynPAL}} = \hat{\boldsymbol{\beta}}_{\text{SynPAL}} - \hat{\nu}\widehat{\mathbf{H}}_{\text{SynPAL}}^{-1} n^{-1}\sum_{i=1}^{n} R_i \widehat{\boldsymbol{\Gamma}}^{\mathrm{T}} \boldsymbol{b}(\boldsymbol{S}_i, \boldsymbol{Z}_i)(\widehat{Y}_{\text{asyn},i} - Y_i), \tag{S9}$$

where $\hat{\nu} = \mathbf{1}\{T_{\text{miss}} > \tau_n\}$, $T_{\text{miss}}$ and $\tau_n$ are some test statistic and threshold such that $P(T_{\text{miss}} > \tau_n) \to 0$ under MCAR and $P(T_{\text{miss}} > \tau_n) \to 1$ if $R \not\!\perp\!\!\!\perp (\boldsymbol{S}, \boldsymbol{Z})$. The test statistics can be constructed through existing independence test techniques (Gretton and Györfi, 2010; Zhu et al., 2017; Shekhar et al., 2023). The covariance matrix of $\hat{\boldsymbol{\beta}}_{\text{adj-SynPAL}}$ can be estimated by the general sandwich estimator in Section S7.2, which includes the contribution of the one-step adjustment.

#### S5 Constant Weight Can Have Efficiency Gain Over AIPW with the True Observation Probabilities

We compare adjusted SynPAL with AIPW using a general known observation probability. Consider the correctly specified linear model $Y = \beta_G^* G + \gamma S + \epsilon$, where $\gamma \neq 0$, $E(G) = 0$, $\mathsf{Var}(G) = 1$, $S \sim N(0, 1)$, and $\epsilon \sim N(0, \sigma^2)$ with $\sigma^2 > 0$. Assume that $G$, $S$, and $\epsilon$ are mutually independent.

Let $\boldsymbol{Z} = (G, 1)^{\mathrm{T}}$, $\widehat{Y} = S$, and $\widetilde{\boldsymbol{Z}} = (G, 1, S)^{\mathrm{T}}$. Then $E(Y \mid \boldsymbol{Z}) = \beta_G^* G$ and the calibration mean is $m_0(S, G) = E(Y \mid S, G) = \widetilde{\boldsymbol{Z}}^{\mathrm{T}} \boldsymbol{\gamma}^*$, with $\boldsymbol{\gamma}^* = (\beta_G^*, 0, \gamma)^{\mathrm{T}}$. Assume MAR with $P(R = 1 \mid Y, S, G) = \pi(S, G)$, and write $\pi^* = E\{\pi(S, G)\} = P(R = 1)$. The known function $\pi(S, G)$ may depend arbitrarily on both the surrogate and the genotype, subject to being bounded away from zero. Thus, the comparison isolates weighting from uncertainty in estimating the observation probabilities.

**Influence functions.** Fit the calibration model by labeled-data least squares and set $\widehat{Y}_{\mathrm{cal},i} = \widetilde{\boldsymbol{Z}}_i^{\mathrm{T}} \hat{\boldsymbol{\gamma}}$. Define $\boldsymbol{Q} = E\{\pi(S, G) \widetilde{\boldsymbol{Z}} \widetilde{\boldsymbol{Z}}^{\mathrm{T}}\}$, $\boldsymbol{c} = E(G \widetilde{\boldsymbol{Z}}) = (1, 0, 0)^{\mathrm{T}}$, and $\boldsymbol{a} = \boldsymbol{Q}^{-1} \boldsymbol{c}$. The matrix $\boldsymbol{Q}$ is nonsingular under the stated assumptions, and the calibration coefficient estimator has influence function $R \boldsymbol{Q}^{-1} \widetilde{\boldsymbol{Z}} \epsilon$.

SynPAL uses the constant working probability $\widehat{\pi} = n_{\mathrm{obs}}/n$ and the bias-correction basis $\boldsymbol{b}(S, \boldsymbol{Z}) = \widetilde{\boldsymbol{Z}}$. In this linear setting, both ensemble components lie in the span of $\widetilde{\boldsymbol{Z}}$ and satisfy internal bias calibration, while the labeled-data calibration residuals are orthogonal to $\widetilde{\boldsymbol{Z}}$. Substituting these identities into (S9), with the MAR adjustment factor set to one, shows that the adjusted estimator is exactly the least-squares regression coefficient of $\widehat{Y}_{\mathrm{cal},i}$ on $\boldsymbol{Z}_i$ in the full cohort. The ensemble weight converges to one under the correct calibration model, and using $\hat{\nu} = 1 + O_P(n^{-1/2})$ under MAR gives the same first-order limit. Since $E(\boldsymbol{Z}\boldsymbol{Z}^{\mathrm{T}})$ is the identity matrix, the genetic-effect influence function is $\psi_{\text{adj-SynPAL}} = \gamma G S + R \boldsymbol{a}^{\mathrm{T}} \widetilde{\boldsymbol{Z}} \epsilon$. AIPW using the same fitted mean and the known $\pi_i = \pi(S_i, G_i)$ has influence function $\psi_{\text{AIPW}} = \gamma G S + R G \epsilon / \pi(S, G)$. These expressions account for estimation of the calibration mean and differ only in how they weight the observed residuals.

**Variance comparison.** The shared term $\gamma G S$ has variance $\gamma^2$ and is uncorrelated with both residual terms, since $E(G^2) = E(S^2) = 1$, $E(\epsilon \mid S, G) = 0$, and MAR holds. The asymptotic variances of the respective $\sqrt{n}(\hat{\beta}_G - \beta_G^*)$ statistics are therefore

$$V_{\text{adj-SynPAL}} = \gamma^2 + \sigma^2 \boldsymbol{c}^{\mathrm{T}} \boldsymbol{Q}^{-1} \boldsymbol{c}, \qquad V_{\text{AIPW}} = \gamma^2 + \sigma^2 E \left\{ \frac{G^2}{\pi(S, G)} \right\}.$$

The expression $\boldsymbol{a}^{\mathrm{T}}\widetilde{\boldsymbol{Z}}$ is the projection of $G/\pi(S, G)$ onto the calibration basis under the weight $\pi(S, G)$. Using $\boldsymbol{Q}\boldsymbol{a} = \boldsymbol{c} = E(G\widetilde{\boldsymbol{Z}})$, expansion of the square gives

$$
\begin{aligned}
V_{\text{AIPW}} - V_{\text{adj-SynPAL}} &= \sigma^2 \left[ E\left\{ \frac{G^2}{\pi(S, G)} \right\} - \boldsymbol{c}^{\mathrm{T}} \boldsymbol{Q}^{-1} \boldsymbol{c} \right] \\
&= \sigma^2 E\left[ \pi(S, G) \left\{ \frac{G}{\pi(S, G)} - \boldsymbol{a}^{\mathrm{T}} \widetilde{\boldsymbol{Z}} \right\}^2 \right] \geq 0.
\end{aligned}
\tag{S10}
$$

Equality holds if and only if $G/\pi(S, G) = \boldsymbol{a}^{\mathrm{T}}\widetilde{\boldsymbol{Z}}$ almost surely; otherwise adjusted SynPAL is strictly more efficient in this setting.

This comparison relies on the correctly specified homoscedastic linear calibration model. It is compatible with semiparametric efficiency of AIPW in the unrestricted MAR model, since SynPAL exploits the additional restrictions imposed here.

#### S6 Proofs

In the proofs, we use $c$ and $C$ to denote generic positive constants that may differ in different places.

##### S6.1 Proof of Equation (S3)

*Proof.*

$$
\begin{aligned}
\hat{\boldsymbol{\beta}}_{\text{POP}} - \boldsymbol{\beta}^* &= \left( \sum_{i=1}^{n} R_i \boldsymbol{Z}_i \boldsymbol{Z}_i^{\mathrm{T}} \right)^{-1} \sum_{i=1}^{n} R_i \boldsymbol{Z}_i Y_i - \frac{\hat{r}(n - n_{\text{obs}})}{n} \left( \sum_{i=1}^{n} R_i \boldsymbol{Z}_i \boldsymbol{Z}_i^{\mathrm{T}} \right)^{-1} \sum_{i=1}^{n} R_i \boldsymbol{Z}_i \widehat{Y}_i \\
&\quad + \frac{\hat{r}(n - n_{\text{obs}})}{n} \left\{ \sum_{i=1}^{n} (1 - R_i) \boldsymbol{Z}_i \boldsymbol{Z}_i^{\mathrm{T}} \right\}^{-1} \sum_{i=1}^{n} (1 - R_i) \boldsymbol{Z}_i \widehat{Y}_i - \boldsymbol{\beta}^* \\
&= \left( n_{\text{obs}}^{-1} \sum_{i=1}^{n} R_i \boldsymbol{Z}_i \boldsymbol{Z}_i^{\mathrm{T}} \right)^{-1} n_{\text{obs}}^{-1} \sum_{i=1}^{n} R_i \boldsymbol{Z}_i (Y_i - \boldsymbol{Z}_i^{\mathrm{T}} \boldsymbol{\beta}^*) \\
&\quad - \left( n_{\text{obs}}^{-1} \sum_{i=1}^{n} R_i \boldsymbol{Z}_i \boldsymbol{Z}_i^{\mathrm{T}} \right)^{-1} n_{\text{obs}}^{-1} \sum_{i=1}^{n} \left( 1 - \frac{n_{\text{obs}}}{n} \right) R_i \boldsymbol{Z}_i \hat{r} (\widehat{Y}_i - \boldsymbol{Z}_i^{\mathrm{T}} \boldsymbol{\alpha}_Z^*) \\
&\quad + \left\{ (n - n_{\text{obs}})^{-1} \sum_{i=1}^{n} (1 - R_i) \boldsymbol{Z}_i \boldsymbol{Z}_i^{\mathrm{T}} \right\}^{-1} (n - n_{\text{obs}})^{-1} \sum_{i=1}^{n} \left( 1 - \frac{n_{\text{obs}}}{n} \right) \\
&\quad \times (1 - R_i) \boldsymbol{Z}_i \hat{r} (\widehat{Y}_i - \boldsymbol{Z}_i^{\mathrm{T}} \boldsymbol{\alpha}_Z^*) \\
&= \left( n_{\text{obs}}^{-1} \sum_{i=1}^{n} R_i \boldsymbol{Z}_i \boldsymbol{Z}_i^{\mathrm{T}} \right)^{-1} n_{\text{obs}}^{-1} \sum_{i=1}^{n} R_i \boldsymbol{Z}_i \{ Y_i - \hat{r} (\widehat{Y}_i - \boldsymbol{Z}_i^{\mathrm{T}} \boldsymbol{\alpha}_Z^*) - \boldsymbol{Z}_i^{\mathrm{T}} \boldsymbol{\beta}^* \}
\end{aligned}
$$

$$
\begin{aligned}
&\quad + \left( n_{\text{obs}}^{-1} \sum_{i=1}^{n} R_i \boldsymbol{Z}_i \boldsymbol{Z}_i^{\mathrm{T}} \right)^{-1} n^{-1} \sum_{i=1}^{n} R_i \boldsymbol{Z}_i \hat{r} (\widehat{Y}_i - \boldsymbol{Z}_i^{\mathrm{T}} \boldsymbol{\alpha}_Z^*) \\
&\quad + \left\{ (n - n_{\text{obs}})^{-1} \sum_{i=1}^{n} (1 - R_i) \boldsymbol{Z}_i \boldsymbol{Z}_i^{\mathrm{T}} \right)^{-1} n^{-1} \sum_{i=1}^{n} (1 - R_i) \boldsymbol{Z}_i \hat{r} (\widehat{Y}_i - \boldsymbol{Z}_i^{\mathrm{T}} \boldsymbol{\alpha}_Z^*) \\
&= \left( n^{-1} \sum_{i=1}^{n} \boldsymbol{Z}_i \boldsymbol{Z}_i^{\mathrm{T}} \right)^{-1} n_{\text{obs}}^{-1} \sum_{i=1}^{n} R_i \boldsymbol{Z}_i \{ Y_i - \hat{r} (\widehat{Y}_i - \boldsymbol{Z}_i^{\mathrm{T}} \boldsymbol{\alpha}_Z^*) - \boldsymbol{Z}_i^{\mathrm{T}} \boldsymbol{\beta}^* \} \\
&\quad + \left( n^{-1} \sum_{i=1}^{n} \boldsymbol{Z}_i \boldsymbol{Z}_i^{\mathrm{T}} \right)^{-1} n^{-1} \sum_{i=1}^{n} \boldsymbol{Z}_i \left\{ \hat{r} (\widehat{Y}_i - \boldsymbol{Z}_i^{\mathrm{T}} \boldsymbol{\alpha}_Z^*) + \boldsymbol{Z}_i^{\mathrm{T}} \boldsymbol{\beta}^* \right\} - \boldsymbol{\beta}^* + o_P(1/\sqrt{n}) \\
&= \left( n^{-1} \sum_{i=1}^{n} \boldsymbol{Z}_i \boldsymbol{Z}_i^{\mathrm{T}} \right)^{-1} n_{\text{obs}}^{-1} \sum_{i=1}^{n} R_i \boldsymbol{Z}_i \{ Y_i - \hat{r} (\widehat{Y}_i - \boldsymbol{Z}_i^{\mathrm{T}} \hat{\boldsymbol{\alpha}}_Z) - \boldsymbol{Z}_i^{\mathrm{T}} \hat{\boldsymbol{\beta}}_{\text{labeled}} \} \\
&\quad + \left( n^{-1} \sum_{i=1}^{n} \boldsymbol{Z}_i \boldsymbol{Z}_i^{\mathrm{T}} \right)^{-1} n^{-1} \sum_{i=1}^{n} \boldsymbol{Z}_i \left\{ \hat{r} (\widehat{Y}_i - \boldsymbol{Z}_i^{\mathrm{T}} \hat{\boldsymbol{\alpha}}_Z) + \boldsymbol{Z}_i^{\mathrm{T}} \hat{\boldsymbol{\beta}}_{\text{labeled}} \right\} - \boldsymbol{\beta}^* + o_P(1/\sqrt{n}) \\
&:= \hat{\boldsymbol{\beta}}_{\text{POP,a}} - \boldsymbol{\beta}^* + o_P(1/\sqrt{n}),
\end{aligned}
$$

where the second equality from the bottom is because $n^{-1} \sum_{i=1}^{n} \boldsymbol{Z}_i \boldsymbol{Z}_i^{\mathrm{T}} = n_{\text{obs}}^{-1} \sum_{i=1}^{n} R_i \boldsymbol{Z}_i \boldsymbol{Z}_i^{\mathrm{T}} + O_P(1/\sqrt{n}) = (n - n_{\text{obs}})^{-1} \sum_{i=1}^{n} (1 - R_i) \boldsymbol{Z}_i \boldsymbol{Z}_i^{\mathrm{T}} + O_P(1/\sqrt{n})$, $n_{\text{obs}}^{-1} \sum_{i=1}^{n} R_i \boldsymbol{Z}_i \{ Y_i - \hat{r} (\widehat{Y}_i - \boldsymbol{Z}_i^{\mathrm{T}} \boldsymbol{\alpha}_Z^*) - \boldsymbol{Z}_i^{\mathrm{T}} \boldsymbol{\beta}^* \} = O_P(1/\sqrt{n})$, $n^{-1} \sum_{i=1}^{n} R_i \boldsymbol{Z}_i \hat{r} (\widehat{Y}_i - \boldsymbol{Z}_i^{\mathrm{T}} \boldsymbol{\alpha}_Z^*) = O_P(1/\sqrt{n})$, and $n^{-1} \sum_{i=1}^{n} (1 - R_i) \boldsymbol{Z}_i \hat{r} (\widehat{Y}_i - \boldsymbol{Z}_i^{\mathrm{T}} \boldsymbol{\alpha}_Z^*) = O_P(1/\sqrt{n})$. □

#### S6.2 Conditions and Proofs for Theorem 1

Define $\boldsymbol{\Sigma}_{\text{bias}} = E \{ R \boldsymbol{b}(\boldsymbol{S}, \boldsymbol{Z}) \boldsymbol{b}(\boldsymbol{S}, \boldsymbol{Z})^{\mathrm{T}} \}$, which we assume is nonsingular, and

$$
\boldsymbol{\Gamma} = \boldsymbol{\Sigma}_{\text{bias}}^{-1} E \left[ \left( 1 - \frac{R}{\pi^*} \right) \boldsymbol{b}(\boldsymbol{S}, \boldsymbol{Z}) \boldsymbol{Z}^{\mathrm{T}} \right].
$$

Define $\boldsymbol{e}_G^{\mathrm{T}} = (1, 0, \ldots, 0) \mathbf{H}^{-1}$. For the MCAR efficiency comparison, define for any $\omega$, $m_\omega(\boldsymbol{S}, \boldsymbol{Z}) = \omega \bar{q}_{\text{cal}}(\boldsymbol{S}, \boldsymbol{Z}) + (1 - \omega) \mu(\boldsymbol{Z}^{\mathrm{T}} \boldsymbol{\beta}^*)$, and

$$
L(\omega) = E \left[ (1 - \pi^*)/\pi^* \{ Y - m_\omega(\boldsymbol{S}, \boldsymbol{Z}) \}^2 (\boldsymbol{e}_G^{\mathrm{T}} \boldsymbol{Z})^2 \right].
$$

**Condition S1** (Basic setup and smoothness)**.** *Assume that:*

*(i)* $\boldsymbol{W}_i = (R_i, Y_i, \boldsymbol{S}_i, G_i, \boldsymbol{X}_i)$, $i = 1, \ldots, n$, *are i.i.d. copies of* $\boldsymbol{W} = (R, Y, \boldsymbol{S}, G, \boldsymbol{X})$*;* $\pi^* = P(R = 1) \in (0, 1)$.

*(ii)* *The target parameter* $\boldsymbol{\beta}^*$ *is the unique solution of* $E [\boldsymbol{Z} \{ Y - \mu(\boldsymbol{Z}^{\mathrm{T}} \boldsymbol{\beta}) \}] = \mathbf{0}$.

*(iii)* $\mu(\cdot)$ *is twice continuously differentiable on* $\mathbb{R}$, *and* $\mathbf{H} = E\left\{\mu'(\boldsymbol{Z}^{\mathrm{T}}\boldsymbol{\beta}^*)\boldsymbol{Z}\boldsymbol{Z}^{\mathrm{T}}\right\}$ *is positive definite. For a fixed compact convex neighborhood* $\mathcal{B}$ *of* $\boldsymbol{\beta}^*$, *assume*

$$E\{M_1(\boldsymbol{Z}) + M_2(\boldsymbol{Z})\} < \infty, \qquad M_j(\boldsymbol{Z}) = \sup_{\boldsymbol{\beta}\in\mathcal{B}} |\mu^{(j)}(\boldsymbol{Z}^{\mathrm{T}}\boldsymbol{\beta})|\,\|\boldsymbol{Z}\|^{j+1}, \quad j = 1, 2.$$

*The roots* $\hat{\boldsymbol{\beta}}_{\text{SynPAL}}$ *and, under MCAR,* $\hat{\boldsymbol{\beta}}_{\text{labeled}}$ *lie in* $\mathcal{B}$ *with probability tending to one.*

*(iv)* *Let* $K_n$ *be the dimension of the deterministic basis* $\boldsymbol{b}(\boldsymbol{S}, \boldsymbol{Z})$, *which is allowed to diverge with* $n$. *Assume* $E\|\boldsymbol{Z}\|^4 < \infty$, $E|Y|^4 < \infty$, *and* $E\|\boldsymbol{b}(\boldsymbol{S}, \boldsymbol{Z})\|^4 = O(K_n^2)$. *Assume*

$$E\left[(1 + \|\boldsymbol{Z}\|^2)\left\{\bar{q}_{\text{cal}}(\boldsymbol{S}, \boldsymbol{Z})^2 + \mu(\boldsymbol{Z}^{\mathrm{T}}\boldsymbol{\beta}^*)^2\right\}\right] < \infty.$$

**Condition S2** (Limits of nuisance estimators and efficiency criterion)**.** *Assume that:*

*(i)* *There exists a deterministic function* $\bar{q}_{\text{cal}}(\boldsymbol{S}, \boldsymbol{Z})$ *such that*

$$\max_{1\le i\le n}\left|\widehat{Y}_{\text{cal},i} - \bar{q}_{\text{cal}}(\boldsymbol{S}_i, \boldsymbol{Z}_i)\right| = o_p(1).$$

*(ii)* *In both settings, assume* $\widehat{\omega} \xrightarrow{P} \omega^*$ *for a constant* $\omega^*$. *Under MCAR, assume this limit is the unique minimizer of* $L(\omega)$.

*(iii)* *Define* $\hat{q}(\boldsymbol{S}_i, \boldsymbol{Z}_i) = \widehat{Y}_{\text{asyn},i}$, *and let* $\bar{q}(\boldsymbol{S}, \boldsymbol{Z}) = \omega^*\bar{q}_{\text{cal}}(\boldsymbol{S}, \boldsymbol{Z}) + (1 - \omega^*)\mu(\boldsymbol{Z}^{\mathrm{T}}\bar{\boldsymbol{\beta}})$. *There exists a* $K_n$*-dimensional (possibly random) vector* $\boldsymbol{\delta}_n \in \mathbb{R}^{K_n}$, *and a remainder* $r_n(\boldsymbol{S}, \boldsymbol{Z})$ *such that*

$$\hat{q}(\boldsymbol{S}, \boldsymbol{Z}) - \bar{q}(\boldsymbol{S}, \boldsymbol{Z}) = \boldsymbol{b}(\boldsymbol{S}, \boldsymbol{Z})^{\mathrm{T}}\boldsymbol{\delta}_n + r_n(\boldsymbol{S}, \boldsymbol{Z}),$$

*with* $\|\boldsymbol{\delta}_n\| = O_p(n^{-a_\delta})$, $\max_{1\le i\le n}|\hat{q}(\boldsymbol{S}_i, \boldsymbol{Z}_i) - \bar{q}(\boldsymbol{S}_i, \boldsymbol{Z}_i)| = o_p(1)$ *for some* $a_\delta > 0$.

*(iv)* $\hat{\nu} = O_P(n^{-1/2})$ *under MCAR,* $\hat{\nu} = 1 + O_P(n^{-1/2})$ *under MAR,* $\|\boldsymbol{\Gamma}\| = O(\sqrt{K_n})$, *and* $\|\widehat{\boldsymbol{\Gamma}} - \boldsymbol{\Gamma}\| = O_p(n^{-a_\Gamma})$.

*(v)* $a_\Gamma, a_\delta > 0$, $n^{-a_\delta+1/4}K_n^{1/2} \to 0$, $n^{-a_\Gamma-a_\delta+1/2}K_n \to 0$, $n^{-2a_\Gamma}K_n \to 0$.

We use $\|\cdot\|$ for the Euclidean norm of a vector and the induced operator norm of a matrix. For a possible random vector-valued function $\boldsymbol{g}$, define

$$\mathbb{P}_n\boldsymbol{g} = \frac{1}{n}\sum_{i=1}^{n}\boldsymbol{g}(\boldsymbol{W}_i),\ P\boldsymbol{g} = \int \boldsymbol{g}(\boldsymbol{w})P_{\boldsymbol{W}}(d\boldsymbol{w}),\ \text{and}\ \mathbb{G}_n\boldsymbol{g} = \sqrt{n}(\mathbb{P}_n - P)\boldsymbol{g},$$

and $\|\boldsymbol{g}\|_{P,1} = P\|\boldsymbol{g}\|$, where $P_{\boldsymbol{W}}$ denotes the distribution of $\boldsymbol{W}$.

Define

$$\hat{\boldsymbol{u}}(\boldsymbol{W};\boldsymbol{\beta}) = \frac{R}{\widehat{\pi}}\boldsymbol{Z}\{Y - \mu(\boldsymbol{Z}^{\mathrm{T}}\boldsymbol{\beta})\} + \left(1 - \frac{R}{\widehat{\pi}}\right)\boldsymbol{Z}\{\hat{q}(\boldsymbol{S},\boldsymbol{Z}) - \mu(\boldsymbol{Z}^{\mathrm{T}}\boldsymbol{\beta})\},$$

$$\hat{\boldsymbol{v}}(\boldsymbol{W}) = \hat{\nu}R\widehat{\boldsymbol{\Gamma}}^{\mathrm{T}}\boldsymbol{b}(\boldsymbol{S},\boldsymbol{Z})\{\hat{q}(\boldsymbol{S},\boldsymbol{Z}) - Y\},$$

$$\boldsymbol{u}(\boldsymbol{W};\boldsymbol{\beta}) = \frac{R}{\pi^*}\boldsymbol{Z}\{Y - \mu(\boldsymbol{Z}^{\mathrm{T}}\boldsymbol{\beta})\} + \left(1 - \frac{R}{\pi^*}\right)\boldsymbol{Z}\{\bar{q}(\boldsymbol{S},\boldsymbol{Z}) - \mu(\boldsymbol{Z}^{\mathrm{T}}\boldsymbol{\beta})\},$$

and

$$\boldsymbol{v}(\boldsymbol{W}) = R\boldsymbol{\Gamma}^{\mathrm{T}}\boldsymbol{b}(\boldsymbol{S},\boldsymbol{Z})\{\bar{q}(\boldsymbol{S},\boldsymbol{Z}) - Y\}.$$

We also write $u = \boldsymbol{u}$ and $v = \boldsymbol{v}$.

**Condition S3** (Bias approximation and empirical-process control)**.** *Assume that:*

*(i) The remainder satisfies*

$$\sqrt{n}\,\big\|\|\boldsymbol{Z}\|\,r_n(\boldsymbol{S},\boldsymbol{Z})\big\|_{P,1} = o_p(1), \qquad \sqrt{nK_n}\,\|P\{R\boldsymbol{b}(\boldsymbol{S},\boldsymbol{Z})r_n(\boldsymbol{S},\boldsymbol{Z})\}\| = o_p(1).$$

*(ii) The empirical-process fluctuations are negligible:* $\mathbb{G}_n\{\hat{\boldsymbol{u}}(\cdot;\boldsymbol{\beta}^*) - u(\cdot;\boldsymbol{\beta}^*)\} = o_p(1)$ *and* $\mathbb{G}_n\{\hat{\boldsymbol{v}} - \boldsymbol{v}\} = o_p(1)$.

*(iii) Under MAR, write* $\boldsymbol{v}_n = \boldsymbol{v}$ *to make its dependence on* $K_n$ *explicit, and define* $\boldsymbol{\psi}_n = \boldsymbol{u}(\cdot;\boldsymbol{\beta}^*) - \boldsymbol{v}_n$, $\boldsymbol{\xi}_n = \boldsymbol{\psi}_n - P\boldsymbol{\psi}_n$. *Assume* $\mathsf{Var}(\boldsymbol{\psi}_n) \to \boldsymbol{\Sigma}_{\mathrm{MAR}}$ *for a finite matrix* $\boldsymbol{\Sigma}_{\mathrm{MAR}}$*, and, for every* $\epsilon > 0$,

$$\lim_{n\to\infty} P\left[\|\boldsymbol{\xi}_n\|^2 \mathbf{1}\{\|\boldsymbol{\xi}_n\| > \epsilon\sqrt{n}\}\right] = 0.$$

*Proof of Theorem 1.* Let

$$\widehat{\boldsymbol{U}}_{\mathrm{asyn}}(\boldsymbol{\beta}) = \mathbb{P}_n\hat{\boldsymbol{u}}(\cdot;\boldsymbol{\beta}), \qquad \boldsymbol{U}_{\mathrm{asyn}}(\boldsymbol{\beta}) = \mathbb{P}_n\boldsymbol{u}(\cdot;\boldsymbol{\beta}).$$

Since $\hat{q}(\boldsymbol{S}_i,\boldsymbol{Z}_i) = \widehat{Y}_{\mathrm{asyn},i}$ is an affine combination of $\widehat{Y}_{\mathrm{cal},i}$ and $\widehat{Y}_{\mathrm{base},i}$, and both satisfy the internal bias calibration condition, $\hat{q}$ also satisfies the internal bias calibration condition. Hence, by simple algebra, maximizing the synthetic likelihood (7) is equivalent to solving $\widehat{\boldsymbol{U}}_{\mathrm{asyn}}(\boldsymbol{\beta}) = \mathbf{0}$. Therefore, $\widehat{\boldsymbol{U}}_{\mathrm{asyn}}(\hat{\boldsymbol{\beta}}_{\mathrm{SynPAL}}) = \mathbf{0}$. In addition,

$$\hat{\boldsymbol{\beta}}_{\mathrm{adj\text{-}SynPAL}} = \hat{\boldsymbol{\beta}}_{\mathrm{SynPAL}} - \widehat{\mathbf{H}}_{\mathrm{SynPAL}}^{-1}\mathbb{P}_n\hat{\boldsymbol{v}}, \qquad \widehat{\mathbf{H}}_{\mathrm{SynPAL}} = n^{-1}\sum_{i=1}^{n}\mu'(\boldsymbol{Z}_i^{\mathrm{T}}\hat{\boldsymbol{\beta}}_{\mathrm{SynPAL}})\boldsymbol{Z}_i\boldsymbol{Z}_i^{\mathrm{T}}.$$

Under MCAR, or under MAR with $\bar{q}(\boldsymbol{S},\boldsymbol{Z}) = E(Y \mid \boldsymbol{S},\boldsymbol{Z})$, $P\boldsymbol{u}(\cdot;\boldsymbol{\beta}) = E[\boldsymbol{Z}\{Y - \mu(\boldsymbol{Z}^{\mathrm{T}}\boldsymbol{\beta})\}]$.

Conditions S1 and S2(iii) give $\sup_{\boldsymbol{\beta} \in \mathcal{B}} \|\widehat{\boldsymbol{U}}_{\text{asyn}}(\boldsymbol{\beta}) - P\boldsymbol{u}(\cdot; \boldsymbol{\beta})\| = o_p(1)$. Root localization and the unique-zero assumption therefore imply $\hat{\boldsymbol{\beta}}_{\text{SynPAL}} \xrightarrow{p} \boldsymbol{\beta}^*$, $\widehat{\mathbf{H}}_{\text{SynPAL}} \xrightarrow{p} \mathbf{H}$, and $\|\widehat{\mathbf{H}}_{\text{SynPAL}}^{-1}\| = O_p(1)$.

We first consider the MCAR case. We begin by establishing the consistency of $\hat{\boldsymbol{\beta}}_{\text{labeled}}$ under MCAR. Recall that $\hat{\boldsymbol{\beta}}_{\text{labeled}}$ is defined as the solution of

$$\widehat{\boldsymbol{U}}_{\text{labeled}}(\boldsymbol{\beta}) := n^{-1} \sum_{i=1}^{n} R_i \boldsymbol{Z}_i \{Y_i - \mu(\boldsymbol{Z}_i^{\mathrm{T}} \boldsymbol{\beta})\} = \mathbf{0}.$$

Under MCAR,

$$E\{\widehat{\boldsymbol{U}}_{\text{labeled}}(\boldsymbol{\beta})\} = E\left[R\boldsymbol{Z}\{Y - \mu(\boldsymbol{Z}^{\mathrm{T}}\boldsymbol{\beta})\}\right] = \pi^* E\left[\boldsymbol{Z}\{Y - \mu(\boldsymbol{Z}^{\mathrm{T}}\boldsymbol{\beta})\}\right].$$

By Condition S1(ii), the unique zero of $E[\boldsymbol{Z}\{Y - \mu(\boldsymbol{Z}^{\mathrm{T}}\boldsymbol{\beta})\}]$ is $\boldsymbol{\beta}^*$, so the unique zero of $E\{\widehat{\boldsymbol{U}}_{\text{labeled}}(\boldsymbol{\beta})\}$ is also $\boldsymbol{\beta}^*$. By the law of large numbers and Condition S1, $\widehat{\boldsymbol{U}}_{\text{labeled}}(\boldsymbol{\beta})$ converges uniformly in probability to $E\{\widehat{\boldsymbol{U}}_{\text{labeled}}(\boldsymbol{\beta})\}$ on each compact neighborhood of $\boldsymbol{\beta}^*$. Hence, standard $Z$-estimation theory (Van der Vaart, 2000) yields $\hat{\boldsymbol{\beta}}_{\text{labeled}} \to \boldsymbol{\beta}^*$ in probability.

Next, we show that $\hat{\boldsymbol{\beta}}_{\text{adj-SynPAL}}$ and $\hat{\boldsymbol{\beta}}_{\text{SynPAL}}$ are asymptotically equivalent under MCAR. By the definition of $\boldsymbol{\Gamma}$,

$$\boldsymbol{\Gamma} = (\boldsymbol{\Sigma}_{\text{bias}})^{-1} E\left[\left(1 - \frac{R}{\pi^*}\right) \boldsymbol{b}(\boldsymbol{S}, \boldsymbol{Z}) \boldsymbol{Z}^{\mathrm{T}}\right] = \mathbf{0},$$

because $R \perp (\boldsymbol{S}, G, \boldsymbol{X})$ under MCAR. Hence $\|\widehat{\boldsymbol{\Gamma}}\| = \|\widehat{\boldsymbol{\Gamma}} - \boldsymbol{\Gamma}\| = O_p(n^{-a_\Gamma})$. Since also $\hat{\nu} = O_p(n^{-1/2})$, we have $\hat{\nu}\|\widehat{\boldsymbol{\Gamma}}\| = O_p(n^{-a_\Gamma - 1/2})$.

Next, by Cauchy–Schwarz,

$$\mathbb{P}_n \|R\boldsymbol{b}(\boldsymbol{S}, \boldsymbol{Z})\{\hat{q}(\boldsymbol{S}, \boldsymbol{Z}) - Y\}\| \leq \left\{\mathbb{P}_n \|\boldsymbol{b}(\boldsymbol{S}, \boldsymbol{Z})\|^2\right\}^{1/2} \left\{\mathbb{P}_n (\hat{q}(\boldsymbol{S}, \boldsymbol{Z}) - Y)^2\right\}^{1/2}.$$

Because $E\|\boldsymbol{b}(\boldsymbol{S}, \boldsymbol{Z})\|^4 = O(K_n^2)$, we have

$$E\|\boldsymbol{b}(\boldsymbol{S}, \boldsymbol{Z})\|^2 = O(K_n), \qquad \mathbb{P}_n \|\boldsymbol{b}(\boldsymbol{S}, \boldsymbol{Z})\|^2 = O_p(K_n).$$

Moreover,

$$\mathbb{P}_n (\hat{q}(\boldsymbol{S}, \boldsymbol{Z}) - Y)^2 = O_p(1)$$

by Condition S2(iii) and the prediction and outcome moments in Condition S1(iv). Hence

$$\mathbb{P}_n \|R\boldsymbol{b}(\boldsymbol{S}, \boldsymbol{Z})\{\hat{q}(\boldsymbol{S}, \boldsymbol{Z}) - Y\}\| = O_p(K_n^{1/2}).$$

Therefore

$$\|\mathbb{P}_n \hat{\boldsymbol{v}}\| \le \hat{\nu} \|\widehat{\boldsymbol{\Gamma}}\| \, \mathbb{P}_n \, \|R\boldsymbol{b}(\boldsymbol{S}, \boldsymbol{Z})\{\hat{q}(\boldsymbol{S}, \boldsymbol{Z}) - Y\}\| = O_p\big(n^{-a_\Gamma - 1/2} K_n^{1/2}\big) = o_p(n^{-1/2}),$$

because $K_n = o(n^{2a_\Gamma})$. Consequently,

$$\hat{\boldsymbol{\beta}}_{\text{adj-}\mathrm{\scriptscriptstyle SynPAL}} - \hat{\boldsymbol{\beta}}_{\mathrm{\scriptscriptstyle SynPAL}} = -\widehat{\mathbf{H}}_{\mathrm{\scriptscriptstyle SynPAL}}^{-1} \mathbb{P}_n \hat{\boldsymbol{v}} = o_p(n^{-1/2}).$$

Next, we establish the asymptotical normality of $\hat{\boldsymbol{\beta}}_{\text{adj-}\mathrm{\scriptscriptstyle SynPAL}}$ under MCAR leveraging the asymptotical equivalence result established above. Under MCAR, consider the intermediate score

$$\widetilde{\boldsymbol{U}}_{\text{asyn}}(\boldsymbol{\beta}) = \mathbb{P}_n \left[ \frac{R}{\pi^*} \boldsymbol{Z}\{Y - \mu(\boldsymbol{Z}^{\mathrm{\scriptscriptstyle T}}\boldsymbol{\beta})\} + \left(1 - \frac{R}{\pi^*}\right) \boldsymbol{Z}\{\hat{q}(\boldsymbol{S}, \boldsymbol{Z}) - \mu(\boldsymbol{Z}^{\mathrm{\scriptscriptstyle T}}\boldsymbol{\beta})\} \right].$$

A first-order Taylor expansion in $\widehat{\pi}$ gives

$$\widehat{\boldsymbol{U}}_{\text{asyn}}(\boldsymbol{\beta}) - \widetilde{\boldsymbol{U}}_{\text{asyn}}(\boldsymbol{\beta}) = -\left\{ \mathbb{P}_n \left[ \frac{R}{(\pi^*)^2} \boldsymbol{Z}\{Y - \hat{q}(\boldsymbol{S}, \boldsymbol{Z})\} \right] \right\} (\widehat{\pi} - \pi^*) + o_p(\widehat{\pi} - \pi^*).$$

Because $\hat{q}$ satisfies the internal bias calibration condition,

$$\sum_{i=1}^{n} R_i \boldsymbol{Z}_i \{Y_i - \hat{q}(\boldsymbol{S}_i, \boldsymbol{Z}_i)\} = \mathbf{0}.$$

Hence

$$\widehat{\boldsymbol{U}}_{\text{asyn}}(\boldsymbol{\beta}) - \widetilde{\boldsymbol{U}}_{\text{asyn}}(\boldsymbol{\beta}) = \mathbf{0}.$$

Next, $\widetilde{\boldsymbol{U}}_{\text{asyn}}(\boldsymbol{\beta}) - \boldsymbol{U}_{\text{asyn}}(\boldsymbol{\beta}) = \mathbb{P}_n g_n$, with

$$g_n(\boldsymbol{W}) = \left(1 - \frac{R}{\pi^*}\right) \boldsymbol{Z}\{\hat{q}(\boldsymbol{S}, \boldsymbol{Z}) - \bar{q}(\boldsymbol{S}, \boldsymbol{Z})\}.$$

Under MCAR,

$$P g_n = E\left[ E\left(1 - \frac{R}{\pi^*} \,\middle|\, \boldsymbol{S}, G, \boldsymbol{X}\right) \boldsymbol{Z}\{\hat{q}(\boldsymbol{S}, \boldsymbol{Z}) - \bar{q}(\boldsymbol{S}, \boldsymbol{Z})\} \right] = \mathbf{0}.$$

Moreover, under MCAR the difference $\hat{\boldsymbol{u}}(\cdot; \boldsymbol{\beta}) - u(\cdot; \boldsymbol{\beta})$ is exactly $g_n$ plus $(\widehat{\pi}^{-1} - (\pi^*)^{-1})h_n$, where $h_n = R\boldsymbol{Z}(Y - \hat{q})$. We have $(\mathbb{P}_n - P)h_n = o_p(1)$ by the law of large numbers for $R\boldsymbol{Z}(Y - \bar{q})$, sample-uniform convergence in Condition S2(iii), and

$$P[\|\boldsymbol{Z}\| \, |\hat{q} - \bar{q}|] \le P[\|\boldsymbol{Z}\| \, \|\boldsymbol{b}\|]\|\boldsymbol{\delta}_n\| + P[\|\boldsymbol{Z}\| \, |r_n|] = o_p(1).$$

Since $\sqrt{n}\,(\widehat{\pi}^{-1} - (\pi^*)^{-1}) = O_p(1)$, the propensity term contributes $o_p(1)$ to $\mathbb{G}_n(\hat{\boldsymbol{u}} - u)$. Therefore Condition S3(ii) implies $\mathbb{G}_n g_n = o_p(1)$. Consequently,

$$\widetilde{\boldsymbol{U}}_{\text{asyn}}(\boldsymbol{\beta}) - \boldsymbol{U}_{\text{asyn}}(\boldsymbol{\beta}) = o_p(n^{-1/2}),$$

and hence

$$\widehat{\boldsymbol{U}}_{\mathrm{asyn}}(\boldsymbol{\beta}) - \boldsymbol{U}_{\mathrm{asyn}}(\boldsymbol{\beta}) = o_p(n^{-1/2}) \tag{S11}$$

uniformly in $\boldsymbol{\beta}$. Note that under MCAR,

$$P\boldsymbol{u}(\boldsymbol{W};\boldsymbol{\beta}) = E\left[\frac{R}{\pi^*}\boldsymbol{Z}\{Y - \mu(\boldsymbol{Z}^{\mathrm{T}}\boldsymbol{\beta})\} + \left(1 - \frac{R}{\pi^*}\right)\boldsymbol{Z}\{\bar{q}(\boldsymbol{S},\boldsymbol{Z}) - \mu(\boldsymbol{Z}^{\mathrm{T}}\boldsymbol{\beta})\}\right].$$

Since $R \perp (Y, \boldsymbol{S}, G, \boldsymbol{X})$,

$$P\boldsymbol{u}(\boldsymbol{W};\boldsymbol{\beta}) = E\left[\boldsymbol{Z}\{Y - \mu(\boldsymbol{Z}^{\mathrm{T}}\boldsymbol{\beta})\}\right].$$

Thus, by Condition S1(ii), $\boldsymbol{\beta}^*$ is the unique zero of $P\boldsymbol{u}(\boldsymbol{W};\boldsymbol{\beta})$. Then, according to (S11) and standard $Z$-estimation theory, we have $\hat{\boldsymbol{\beta}}_{\text{SynPAL}} \xrightarrow{p} \boldsymbol{\beta}^*$. Now, since $\widehat{\boldsymbol{U}}_{\mathrm{asyn}}(\hat{\boldsymbol{\beta}}_{\text{SynPAL}}) = \mathbf{0}$, a Taylor expansion around $\boldsymbol{\beta}^*$ gives

$$\mathbf{0} = \widehat{\boldsymbol{U}}_{\mathrm{asyn}}(\boldsymbol{\beta}^*) - \left\{\int_0^1 n^{-1}\sum_{i=1}^n \mu'(\boldsymbol{Z}_i^{\mathrm{T}}\widetilde{\boldsymbol{\beta}}(t))\boldsymbol{Z}_i\boldsymbol{Z}_i^{\mathrm{T}}\,dt\right\}(\hat{\boldsymbol{\beta}}_{\text{SynPAL}} - \boldsymbol{\beta}^*)$$

where $\widetilde{\boldsymbol{\beta}}(t) = \boldsymbol{\beta}^* + t(\hat{\boldsymbol{\beta}}_{\text{SynPAL}} - \boldsymbol{\beta}^*)$. By the consistency of $\hat{\boldsymbol{\beta}}_{\text{SynPAL}}$ and Condition S1(iii)(iv),

$$\int_0^1 n^{-1}\sum_{i=1}^n \mu'(\boldsymbol{Z}_i^{\mathrm{T}}\widetilde{\boldsymbol{\beta}}(t))\boldsymbol{Z}_i\boldsymbol{Z}_i^{\mathrm{T}}\,dt = \mathbf{H} + o_p(1).$$

Thus

$$\sqrt{n}(\hat{\boldsymbol{\beta}}_{\text{SynPAL}} - \boldsymbol{\beta}^*) = \mathbf{H}^{-1}\sqrt{n}\,\boldsymbol{U}_{\mathrm{asyn}}(\boldsymbol{\beta}^*) + o_p(1).$$

Since $\hat{\boldsymbol{\beta}}_{\text{adj-SynPAL}} - \hat{\boldsymbol{\beta}}_{\text{SynPAL}} = o_p(n^{-1/2})$, we also have

$$\sqrt{n}(\hat{\boldsymbol{\beta}}_{\text{adj-SynPAL}} - \boldsymbol{\beta}^*) = \mathbf{H}^{-1}\sqrt{n}\,\boldsymbol{U}_{\mathrm{asyn}}(\boldsymbol{\beta}^*) + o_p(1).$$

Under MCAR,

$$\boldsymbol{u}(\boldsymbol{W};\boldsymbol{\beta}^*) = \frac{R}{\pi^*}\boldsymbol{Z}\{Y - \mu(\boldsymbol{Z}^{\mathrm{T}}\boldsymbol{\beta}^*)\} + \left(1 - \frac{R}{\pi^*}\right)\boldsymbol{Z}\{\bar{q}(\boldsymbol{S},\boldsymbol{Z}) - \mu(\boldsymbol{Z}^{\mathrm{T}}\boldsymbol{\beta}^*)\}$$

has mean zero and finite second moment by Condition S1(iv). Therefore, by the multivariate central limit theorem,

$$\sqrt{n}\,\boldsymbol{U}_{\mathrm{asyn}}(\boldsymbol{\beta}^*) \xrightarrow{d} N(\mathbf{0}, \boldsymbol{\Sigma}_{\mathrm{MCAR}}),$$

where

$$\boldsymbol{\Sigma}_{\mathrm{MCAR}} = \mathsf{Var}\left[\frac{R}{\pi^*}\boldsymbol{Z}\{Y - \mu(\boldsymbol{Z}^{\mathrm{T}}\boldsymbol{\beta}^*)\} + \left(1 - \frac{R}{\pi^*}\right)\boldsymbol{Z}\{\bar{q}(\boldsymbol{S},\boldsymbol{Z}) - \mu(\boldsymbol{Z}^{\mathrm{T}}\boldsymbol{\beta}^*)\}\right].$$

Consequently,

$$\sqrt{n}(\hat{\boldsymbol{\beta}}_{\text{adj-SynPAL}} - \boldsymbol{\beta}^*) \xrightarrow{d} N\left(\mathbf{0}, \mathbf{H}^{-1}\boldsymbol{\Sigma}_{\text{MCAR}}\mathbf{H}^{-1}\right).$$

Taking the $G$-component proves the asymptotic normality of $\sqrt{n}\big(\hat{\beta}^{(G)}_{\text{adj-SynPAL}} - \beta^*_G\big)$.

Next, we show the efficiency properties of $\hat{\beta}^{(G)}_{\text{adj-SynPAL}}$ under MCAR. For an AIPW estimator with known $\pi^*$ and augmentation $m(\boldsymbol{S}, \boldsymbol{Z})$, the asymptotic variance of the $\sqrt{n}$-scaled $G$-component under MCAR is

$$E\left[\frac{1-\pi^*}{\pi^*}\{Y - m(\boldsymbol{S}, \boldsymbol{Z})\}^2(\boldsymbol{e}_G^{\mathrm{T}}\boldsymbol{Z})^2\right] + E\left[\{Y - \mu(\boldsymbol{Z}^{\mathrm{T}}\boldsymbol{\beta}^*)\}^2(\boldsymbol{e}_G^{\mathrm{T}}\boldsymbol{Z})^2\right].$$

Only the first term depends on $m$. By Condition S2(ii), $\omega^*$ minimizes this intrinsic efficiency loss over $m_\omega(\boldsymbol{S}, \boldsymbol{Z}) = \omega\bar{q}_{\text{cal}}(\boldsymbol{S}, \boldsymbol{Z}) + (1-\omega)\mu(\boldsymbol{Z}^{\mathrm{T}}\boldsymbol{\beta}^*)$. Since $\omega = 0$ corresponds to the labeled-data baseline, the asymptotic variance of $\sqrt{n}\big(\hat{\beta}^{(G)}_{\text{adj-SynPAL}} - \beta^*_G\big)$ is no larger than that of $\sqrt{n}\big(\hat{\beta}^{(G)}_{\text{labeled}} - \beta^*_G\big)$. If, in addition, $\bar{q}(\boldsymbol{S}, \boldsymbol{Z}) = E(Y \mid \boldsymbol{S}, \boldsymbol{Z})$, then the candidate class contains the efficient augmentation function. Therefore the minimizer attains the semiparametric efficiency bound for the unrestricted MCAR model (Tsiatis, 2007), and so does $\hat{\beta}^{(G)}_{\text{adj-SynPAL}}$.

In the last part, we show the asymptotic normality of $\hat{\boldsymbol{\beta}}_{\text{adj-SynPAL}}$ under MAR. We first show that the one-step update is small enough for a valid Taylor expansion. Since

$$\mathbb{P}_n\hat{\boldsymbol{v}} = P\hat{\boldsymbol{v}} + n^{-1/2}\mathbb{G}_n\hat{\boldsymbol{v}},$$

Conditions S1(iv) and S3(iii) give $\mathbb{G}_n\boldsymbol{u}(\cdot; \boldsymbol{\beta}^*) = O_p(1)$ and $\mathbb{G}_n\boldsymbol{\psi}_n = O_p(1)$, hence $\mathbb{G}_n\boldsymbol{v} = O_p(1)$. Together with Condition S3(ii), this gives

$$n^{-1/2}\mathbb{G}_n\hat{\boldsymbol{v}} = n^{-1/2}\mathbb{G}_n(\hat{\boldsymbol{v}} - \boldsymbol{v}) + n^{-1/2}\mathbb{G}_n\boldsymbol{v} = O_p(n^{-1/2}).$$

For the drift term $P\hat{\boldsymbol{v}}$, under MAR,

$$P\hat{\boldsymbol{v}} = \hat{\nu}\widehat{\boldsymbol{\Gamma}}^{\mathrm{T}}P\left[R\boldsymbol{b}(\hat{q} - \bar{q})\right],$$

because $P\left[R\boldsymbol{b}(\bar{q} - Y)\right] = \mathbf{0}$. Using $\hat{q} - \bar{q} = \boldsymbol{b}^{\mathrm{T}}\boldsymbol{\delta}_n + r_n$, we obtain

$$P\hat{\boldsymbol{v}} = \hat{\nu}\widehat{\boldsymbol{\Gamma}}^{\mathrm{T}}P\left[R\boldsymbol{b}\boldsymbol{b}^{\mathrm{T}}\right]\boldsymbol{\delta}_n + \hat{\nu}\widehat{\boldsymbol{\Gamma}}^{\mathrm{T}}P\left[R\boldsymbol{b}r_n\right].$$

By the definition of $\boldsymbol{\Gamma}$ and Condition S1(iv),

$$\boldsymbol{\Gamma}^{\mathrm{T}}P[R\boldsymbol{b}\boldsymbol{b}^{\mathrm{T}}] = P[(1 - R/\pi^*)\boldsymbol{Z}\boldsymbol{b}^{\mathrm{T}}], \qquad \|\widehat{\boldsymbol{\Gamma}}^{\mathrm{T}}P[R\boldsymbol{b}\boldsymbol{b}^{\mathrm{T}}]\| = O(\sqrt{K_n}) + O_p(n^{-a_\Gamma}K_n).$$

Conditions S2(iii)–(v) and S3(i) therefore give

$$P\hat{\boldsymbol{v}} = O_p(n^{-a_\delta}\sqrt{K_n}) + O_p(n^{-a_\Gamma - a_\delta} K_n) + o_p(n^{-1/2}) = O_p(n^{-a_\delta}\sqrt{K_n} + n^{-1/2}).$$

Hence

$$\mathbb{P}_n\hat{\boldsymbol{v}} = O_p(n^{-a_\delta}\sqrt{K_n} + n^{-1/2}),$$

$$\hat{\boldsymbol{\beta}}_{\text{adj-SynPAL}} - \hat{\boldsymbol{\beta}}_{\text{SynPAL}} = -\widehat{\mathbf{H}}_{\text{SynPAL}}^{-1}\mathbb{P}_n\hat{\boldsymbol{v}} = O_p(n^{-a_\delta}\sqrt{K_n} + n^{-1/2}).$$

By Condition S2(v), we have $\hat{\boldsymbol{\beta}}_{\text{adj-SynPAL}} - \hat{\boldsymbol{\beta}}_{\text{SynPAL}} = o_p(n^{-1/4})$.

Now consider the adjusted score

$$\widehat{\boldsymbol{U}}_a(\boldsymbol{\beta}) = \mathbb{P}_n\{\hat{\boldsymbol{u}}(\cdot; \boldsymbol{\beta}) - \hat{\boldsymbol{v}}\}.$$

A second-order Taylor expansion of $\mathbb{P}_n\hat{\boldsymbol{u}}(\cdot; \boldsymbol{\beta})$ around $\hat{\boldsymbol{\beta}}_{\text{SynPAL}}$ yields

$$\widehat{\boldsymbol{U}}_a(\hat{\boldsymbol{\beta}}_{\text{adj-SynPAL}}) = \widehat{\boldsymbol{U}}_{\text{asyn}}(\hat{\boldsymbol{\beta}}_{\text{SynPAL}}) - \mathbb{P}_n\hat{\boldsymbol{v}} - \widehat{\mathbf{H}}_{\text{SynPAL}}(\hat{\boldsymbol{\beta}}_{\text{adj-SynPAL}} - \hat{\boldsymbol{\beta}}_{\text{SynPAL}}) + \boldsymbol{R}_n,$$

where

$$\|\boldsymbol{R}_n\| \leq \tfrac{1}{2}\|\hat{\boldsymbol{\beta}}_{\text{adj-SynPAL}} - \hat{\boldsymbol{\beta}}_{\text{SynPAL}}\|^2 \mathbb{P}_n M_2(\boldsymbol{Z})$$

with probability tending to one. By Condition S1(iii), $\mathbb{P}_n M_2(\boldsymbol{Z}) = O_p(1)$. Since $\|\hat{\boldsymbol{\beta}}_{\text{adj-SynPAL}} - \hat{\boldsymbol{\beta}}_{\text{SynPAL}}\| = o_p(n^{-1/4})$, it follows that $\|\boldsymbol{R}_n\| = o_p(n^{-1/2})$. Using $\widehat{\boldsymbol{U}}_{\text{asyn}}(\hat{\boldsymbol{\beta}}_{\text{SynPAL}}) = \mathbf{0}$ and $\hat{\boldsymbol{\beta}}_{\text{adj-SynPAL}} = \hat{\boldsymbol{\beta}}_{\text{SynPAL}} - \widehat{\mathbf{H}}_{\text{SynPAL}}^{-1}\mathbb{P}_n\hat{\boldsymbol{v}}$, we obtain $\widehat{\boldsymbol{U}}_a(\hat{\boldsymbol{\beta}}_{\text{adj-SynPAL}}) = o_p(n^{-1/2})$.

Next we control the drift term $\sqrt{n}\,P\{\hat{\boldsymbol{u}} - u\} - \sqrt{n}\,P\{\hat{\boldsymbol{v}} - \boldsymbol{v}\}$. Under MAR,

$$P\{\hat{\boldsymbol{u}} - u\} = P\left[\left(1 - \frac{R}{\widehat{\pi}}\right)\boldsymbol{Z}(\hat{q} - \bar{q})\right],$$

because

$$P\left[\left(\frac{R}{\widehat{\pi}} - \frac{R}{\pi^*}\right)\boldsymbol{Z}\{Y - \bar{q}\}\right] = \mathbf{0}$$

by $E(Y - \bar{q} \mid \boldsymbol{S}, \boldsymbol{Z}, R = 1) = 0$. Also,

$$P\{\hat{\boldsymbol{v}} - \boldsymbol{v}\} = \hat{\nu}\widehat{\boldsymbol{\Gamma}}^{\mathrm{T}} P\left[R\boldsymbol{b}(\hat{q} - \bar{q})\right],$$

because $P[R\boldsymbol{b}(\bar{q} - Y)] = \mathbf{0}$.

Substituting $\hat{q} - \bar{q} = \boldsymbol{b}^{\mathrm{T}}\boldsymbol{\delta}_n + r_n$, we get

$$P\{\hat{\boldsymbol{u}} - u\} - P\{\hat{\boldsymbol{v}} - \boldsymbol{v}\} = A_n\boldsymbol{\delta}_n + B_{1n} - B_{2n},$$

where

$$A_n = P\left[\left(1 - \frac{R}{\widehat{\pi}}\right) \boldsymbol{Z}\boldsymbol{b}^{\mathrm{T}}\right] - \hat{\nu}\widehat{\boldsymbol{\Gamma}}^{\mathrm{T}} P\left[R\boldsymbol{b}\boldsymbol{b}^{\mathrm{T}}\right],$$

$$B_{1n} = P\left[\left(1 - \frac{R}{\widehat{\pi}}\right) \boldsymbol{Z} r_n\right], \qquad B_{2n} = \hat{\nu}\widehat{\boldsymbol{\Gamma}}^{\mathrm{T}} P\left[R\boldsymbol{b} r_n\right].$$

Hence

$$\sqrt{n}\,\|P\{\hat{\boldsymbol{u}} - u\} - P\{\hat{\boldsymbol{v}} - \boldsymbol{v}\}\| \leq \sqrt{n}\|A_n \boldsymbol{\delta}_n\| + \sqrt{n}\|B_{1n}\| + \sqrt{n}\|B_{2n}\|.$$

By the definition of $\boldsymbol{\Gamma}$,

$$\boldsymbol{\Gamma}^{\mathrm{T}} P\left[R\boldsymbol{b}\boldsymbol{b}^{\mathrm{T}}\right] = P\left[\left(1 - \frac{R}{\pi^*}\right) \boldsymbol{Z}\boldsymbol{b}^{\mathrm{T}}\right].$$

Therefore

$$A_n = \left\{P\left[\left(1 - \frac{R}{\widehat{\pi}}\right) \boldsymbol{Z}\boldsymbol{b}^{\mathrm{T}}\right] - P\left[\left(1 - \frac{R}{\pi^*}\right) \boldsymbol{Z}\boldsymbol{b}^{\mathrm{T}}\right]\right\} + (1 - \hat{\nu})\boldsymbol{\Gamma}^{\mathrm{T}} P\left[R\boldsymbol{b}\boldsymbol{b}^{\mathrm{T}}\right] + \hat{\nu}(\boldsymbol{\Gamma} - \widehat{\boldsymbol{\Gamma}})^{\mathrm{T}} P\left[R\boldsymbol{b}\boldsymbol{b}^{\mathrm{T}}\right].$$

Since $\widehat{\pi} - \pi^* = O_p(n^{-1/2})$, $\hat{\nu} - 1 = O_p(n^{-1/2})$, and $\|\widehat{\boldsymbol{\Gamma}} - \boldsymbol{\Gamma}\| = O_p(n^{-a_\Gamma})$, while $\|P[R\boldsymbol{b}\boldsymbol{b}^{\mathrm{T}}]\| = O(K_n)$ by Condition S1(iv), we obtain

$$\|A_n\| = O_p(n^{-1/2}\sqrt{K_n}) + O_p(n^{-a_\Gamma} K_n).$$

Hence

$$\sqrt{n}\,\|A_n \boldsymbol{\delta}_n\| = O_p\left(n^{1/2 - a_\Gamma - a_\delta} K_n\right) + O_p\left(n^{-a_\delta}\sqrt{K_n}\right) = o_p(1)$$

according to Condition S2(v).

For the remainder terms,

$$\sqrt{n}\|B_{1n}\| \leq \max\{1, |1 - \widehat{\pi}^{-1}|\}\sqrt{n}\,\big\|\|\boldsymbol{Z}\|\, r_n(\boldsymbol{S}, \boldsymbol{Z})\big\|_{P,1} = o_p(1),$$

and

$$\sqrt{n}\|B_{2n}\| \leq \frac{\|\hat{\nu}\widehat{\boldsymbol{\Gamma}}\|}{\sqrt{K_n}}\,\sqrt{nK_n}\,\|P\left[R\boldsymbol{b} r_n\right]\| = o_p(1),$$

since $\|\hat{\nu}\widehat{\boldsymbol{\Gamma}}\| = O_p(\sqrt{K_n})$ under MAR and

$$\sqrt{nK_n}\,\|P\left[R\boldsymbol{b} r_n\right]\| = o_p(1).$$

Therefore

$$\sqrt{n}\,P\{\hat{\boldsymbol{u}} - u\} - \sqrt{n}\,P\{\hat{\boldsymbol{v}} - \boldsymbol{v}\} = o_p(1).$$

This, together with Condition S3 (ii), shows that

$$\sqrt{n}\,\widehat{\boldsymbol{U}}_a(\boldsymbol{\beta}^*) = \mathbb{G}_n\{u(\cdot;\boldsymbol{\beta}^*) - v\} + o_p(1).$$

Under the correct specification, $\bar{q}(\boldsymbol{S},\boldsymbol{Z}) = E(Y \mid \boldsymbol{S},\boldsymbol{Z})$. Hence

$$\begin{aligned}
P\boldsymbol{u}(\boldsymbol{W};\boldsymbol{\beta}) &= E\left[\frac{R}{\pi^*}\boldsymbol{Z}\{Y - \mu(\boldsymbol{Z}^{\mathrm{T}}\boldsymbol{\beta})\} + \left(1 - \frac{R}{\pi^*}\right)\boldsymbol{Z}\{\bar{q}(\boldsymbol{S},\boldsymbol{Z}) - \mu(\boldsymbol{Z}^{\mathrm{T}}\boldsymbol{\beta})\}\right] \\
&= E\left[\boldsymbol{Z}\{\bar{q}(\boldsymbol{S},\boldsymbol{Z}) - \mu(\boldsymbol{Z}^{\mathrm{T}}\boldsymbol{\beta})\}\right],
\end{aligned}$$

because $E[R\{Y - \bar{q}(\boldsymbol{S},\boldsymbol{Z})\} \mid \boldsymbol{S},\boldsymbol{Z}] = 0$ under MAR. Since

$$E\left[\boldsymbol{Z}\{\bar{q}(\boldsymbol{S},\boldsymbol{Z}) - \mu(\boldsymbol{Z}^{\mathrm{T}}\boldsymbol{\beta})\}\right] = E\left[\boldsymbol{Z}\{Y - \mu(\boldsymbol{Z}^{\mathrm{T}}\boldsymbol{\beta})\}\right],$$

the unique zero of $P\boldsymbol{u}(\boldsymbol{W};\boldsymbol{\beta})$ is again $\boldsymbol{\beta}^*$ by Condition S1(ii). Moreover,

$$Pv = E\left[R\boldsymbol{\Gamma}^{\mathrm{T}}\boldsymbol{b}(\boldsymbol{S},\boldsymbol{Z})\{\bar{q}(\boldsymbol{S},\boldsymbol{Z}) - Y\}\right] = \mathbf{0}.$$

Thus $P\{u(\cdot;\boldsymbol{\beta}) - v\}$ has unique zero $\boldsymbol{\beta}^*$. Standard $Z$-estimation theory therefore implies $\hat{\boldsymbol{\beta}}_{\text{adj-SynPAL}} \xrightarrow{p} \boldsymbol{\beta}^*$.

A first-order Taylor expansion of $\widehat{\boldsymbol{U}}_a(\boldsymbol{\beta})$ around $\boldsymbol{\beta}^*$ then yields

$$\sqrt{n}(\hat{\boldsymbol{\beta}}_{\text{adj-SynPAL}} - \boldsymbol{\beta}^*) = \mathbf{H}^{-1}\mathbb{G}_n\{u(\cdot;\boldsymbol{\beta}^*) - v\} + o_p(1).$$

By Condition S3(iii) and the multivariate Lindeberg–Feller theorem,

$$\mathbb{G}_n\{u(\cdot;\boldsymbol{\beta}^*) - v\} \xrightarrow{d} N(\mathbf{0}, \boldsymbol{\Sigma}_{\mathrm{MAR}}),$$

where

$$\begin{aligned}
\boldsymbol{\Sigma}_{\mathrm{MAR}} = \lim_{n\to\infty} \mathsf{Var}\bigg[&\frac{R}{\pi^*}\boldsymbol{Z}\{Y - \mu(\boldsymbol{Z}^{\mathrm{T}}\boldsymbol{\beta}^*)\} + \left(1 - \frac{R}{\pi^*}\right)\boldsymbol{Z}\{\bar{q}(\boldsymbol{S},\boldsymbol{Z}) - \mu(\boldsymbol{Z}^{\mathrm{T}}\boldsymbol{\beta}^*)\} \\
&- R\boldsymbol{\Gamma}^{\mathrm{T}}\boldsymbol{b}(\boldsymbol{S},\boldsymbol{Z})\{\bar{q}(\boldsymbol{S},\boldsymbol{Z}) - Y\}\bigg].
\end{aligned}$$

Consequently,

$$\sqrt{n}(\hat{\boldsymbol{\beta}}_{\text{adj-SynPAL}} - \boldsymbol{\beta}^*) \xrightarrow{d} N\left(\mathbf{0}, \mathbf{H}^{-1}\boldsymbol{\Sigma}_{\mathrm{MAR}}\mathbf{H}^{-1}\right).$$

Therefore,

$$\sqrt{n}\big(\hat{\beta}^{(G)}_{\text{adj-SynPAL}} - \beta^*_G\big) \xrightarrow{d} N(0, V_{G,\mathrm{MAR}}),$$

where $V_{G,\mathrm{MAR}} = \boldsymbol{e}_G^{\mathrm{T}}\boldsymbol{\Sigma}_{\mathrm{MAR}}\boldsymbol{e}_G$. This completes the proof. $\square$

### S7 Implementation Details

#### S7.1 Approximating the Ensemble Weight in GWAS Contexts

There are a large number of SNPs in GWAS, and one needs to run the marginal regression between $Y$ and $G, \boldsymbol{X}$ using the SynPAL method many times to get the coefficient for every SNP. Computing time can be a significant concern in this setting. The SynPAL method only involves convex optimizations whose computation is convenient with a single $G$. In large-scale association analyses, adopting certain approximations can further accelerate the computation of SynPAL. One issue that may slow down the computation of the SynPAL estimator is that the ensemble weight needs to be recomputed for each SNPs. In this section, we propose a unified approximation for every SNP to mitigate this problem.

The effect of $G$ is usually small in GWAS. This motivates us to fix the coefficients of $G$ as zero in the models $\mu(\boldsymbol{Z}^{\mathrm{T}}\boldsymbol{\beta})$ and $\mu(\widetilde{\boldsymbol{Z}}^{\mathrm{T}}\boldsymbol{\gamma})$ to avoid fitting these models repeatedly across different SNPs. Then, we can obtain SNP-independent estimators $\tilde{\boldsymbol{\beta}}_{\mathrm{labeled}}$ and $\tilde{\boldsymbol{\gamma}}$ based on labeled data similarly to $\hat{\boldsymbol{\beta}}_{\mathrm{labeled}}$ and $\hat{\boldsymbol{\gamma}}$, respectively. To avoid recomputing the calibration weight $\widehat{\omega}$ for each $G$, we further approximate the intrinsic efficiency loss (5) by

$$\frac{1-\pi^*}{\pi^*} E\left[\{Y - m(\boldsymbol{S}, \boldsymbol{Z})\}^2\right] E\left[(\boldsymbol{e}_G^{\mathrm{T}}\boldsymbol{Z})^2\right]$$

where $\pi^* = P(R = 1)$ following the logic in Remark 5. Then, the calibration weight can be obtained by minimizing

$$\frac{1-\widehat{\pi}}{n_{\mathrm{obs}}\widehat{\pi}} \sum_{i:R_i=1} \left\{Y_i - \omega\mu(\widetilde{\boldsymbol{Z}}_i^{\mathrm{T}}\tilde{\boldsymbol{\gamma}}) - (1-\omega)\mu(\boldsymbol{Z}_i^{\mathrm{T}}\tilde{\boldsymbol{\beta}}_{\mathrm{labeled}})\right\}^2$$

with respect to $\omega$, which gives

$$\begin{aligned}
\widetilde{\omega} = &\left[\sum_{i=1}^{n} R_i \left\{\mu(\widetilde{\boldsymbol{Z}}_i^{\mathrm{T}}\tilde{\boldsymbol{\gamma}}) - \mu(\boldsymbol{Z}_i^{\mathrm{T}}\tilde{\boldsymbol{\beta}}_{\mathrm{labeled}})\right\}^2\right]^{-1} \\
&\times \sum_{i=1}^{n} R_i \left\{\mu(\widetilde{\boldsymbol{Z}}_i^{\mathrm{T}}\tilde{\boldsymbol{\gamma}}) - \mu(\boldsymbol{Z}_i^{\mathrm{T}}\tilde{\boldsymbol{\beta}}_{\mathrm{labeled}})\right\} \left\{Y_i - \mu(\boldsymbol{Z}_i^{\mathrm{T}}\tilde{\boldsymbol{\beta}}_{\mathrm{labeled}})\right\}.
\end{aligned}$$

For computational consideration, we use the weight $\widetilde{\omega}$ instead of the SNP-specific weight $\widehat{\omega}$ in the definition of the synthetic phenotype. Although the above construction does not match perfectly with $\widehat{\omega}$ which is used in the theoretical development, it can serve as a convenient approximation and performs well in our numerical studies. With some abuse of notation, we still denote the resulting synthetic phenotype and SynPAL estimator by $\{\widehat{Y}_{\mathrm{asyn},i}\}_{i=1}^{n}$ and $\hat{\boldsymbol{\beta}}_{\mathrm{SynPAL}}$, respectively. In numerical implementation, we truncate the resulting augmented synthetic outcome to its reasonable range (e.g., probability to $[0, 1]$ and expected count to $[0, \infty)$).

#### S7.2 General Sandwich Variance Estimator under MCAR and MAR

We give a sandwich covariance estimator for $\hat{\boldsymbol{\beta}}_{\mathrm{adj\text{-}SynPAL}}$ that applies under MCAR and under MAR with $\bar{q}(\boldsymbol{S}, \boldsymbol{Z}) = E(Y \mid \boldsymbol{S}, \boldsymbol{Z})$, subject to the conditions of Theorem 1 and the second-moment conditions below. Write $\boldsymbol{b}_i = \boldsymbol{b}(\boldsymbol{S}_i, \boldsymbol{Z}_i)$, and $\widehat{\pi} = n_{\mathrm{obs}}/n$. Define the estimated score contribution

$$
\begin{aligned}
\widehat{\boldsymbol{\psi}}_i &= \frac{R_i}{\widehat{\pi}} \boldsymbol{Z}_i \{Y_i - \mu(\boldsymbol{Z}_i^{\mathrm{T}} \hat{\boldsymbol{\beta}}_{\mathrm{adj\text{-}SynPAL}})\} + \left(1 - \frac{R_i}{\widehat{\pi}}\right) \boldsymbol{Z}_i \{\widehat{Y}_{\mathrm{asyn},i} - \mu(\boldsymbol{Z}_i^{\mathrm{T}} \hat{\boldsymbol{\beta}}_{\mathrm{adj\text{-}SynPAL}})\} \\
&\quad - \hat{\nu} R_i \widehat{\boldsymbol{\Gamma}}^{\mathrm{T}} \boldsymbol{b}_i (\widehat{Y}_{\mathrm{asyn},i} - Y_i) \\
&= \boldsymbol{Z}_i \{\widehat{Y}_{\mathrm{asyn},i} - \mu(\boldsymbol{Z}_i^{\mathrm{T}} \hat{\boldsymbol{\beta}}_{\mathrm{adj\text{-}SynPAL}})\} + R_i \left(\frac{\boldsymbol{Z}_i}{\widehat{\pi}} + \hat{\nu} \widehat{\boldsymbol{\Gamma}}^{\mathrm{T}} \boldsymbol{b}_i\right) (Y_i - \widehat{Y}_{\mathrm{asyn},i}),
\end{aligned}
\tag{S12}
$$

where $\widehat{\boldsymbol{\Gamma}}$ and $\hat{\nu}$ are the same quantities used in (S9).

Let

$$
\begin{gathered}
\overline{\boldsymbol{\psi}} = \frac{1}{n} \sum_{i=1}^{n} \widehat{\boldsymbol{\psi}}_i, \qquad \widehat{\boldsymbol{\Sigma}}_{\mathrm{adj}} = \frac{1}{n} \sum_{i=1}^{n} (\widehat{\boldsymbol{\psi}}_i - \overline{\boldsymbol{\psi}})(\widehat{\boldsymbol{\psi}}_i - \overline{\boldsymbol{\psi}})^{\mathrm{T}}, \\
\widehat{\mathbf{H}}_{\mathrm{SynPAL}} = \frac{1}{n} \sum_{i=1}^{n} \mu'(\boldsymbol{Z}_i^{\mathrm{T}} \hat{\boldsymbol{\beta}}_{\mathrm{SynPAL}}) \boldsymbol{Z}_i \boldsymbol{Z}_i^{\mathrm{T}}.
\end{gathered}
\tag{S13}
$$

The estimated covariance matrix is

$$
\widehat{\mathsf{Var}}(\hat{\boldsymbol{\beta}}_{\mathrm{adj\text{-}SynPAL}}) = \frac{1}{n} \widehat{\mathbf{H}}_{\mathrm{SynPAL}}^{-1} \widehat{\boldsymbol{\Sigma}}_{\mathrm{adj}} \widehat{\mathbf{H}}_{\mathrm{SynPAL}}^{-\mathrm{T}}. \tag{S14}
$$

Here $\widehat{\mathbf{H}}_{\mathrm{SynPAL}}^{-\mathrm{T}} = (\widehat{\mathbf{H}}_{\mathrm{SynPAL}}^{-1})^{\mathrm{T}} = \widehat{\mathbf{H}}_{\mathrm{SynPAL}}^{-1}$ by symmetry. Since the genetic effect is the first component of $\boldsymbol{\beta}$, its standard error is

$$
\widehat{\mathrm{SE}}(\hat{\beta}_{\mathrm{adj\text{-}SynPAL}}^{(G)}) = \left\{ \left[ \widehat{\mathsf{Var}}(\hat{\boldsymbol{\beta}}_{\mathrm{adj\text{-}SynPAL}}) \right]_{11} \right\}^{1/2}.
$$

An asymptotic $(1 - \alpha)$ confidence interval is the point estimate plus or minus $z_{1-\alpha/2}$ times this standard error, where $z_{1-\alpha/2}$ is the corresponding standard normal quantile.

To justify (S14), let $\boldsymbol{\psi}_{n,i}$ be the oracle version of (S12), obtained by replacing the fitted quantities by $\boldsymbol{\beta}^*$, $\bar{q}$, $\pi^*$, $\boldsymbol{\Gamma}$, and $\nu^*$, where $\nu^* = 0$ under MCAR and $\nu^* = 1$ under MAR. The proof in Section S6.2 gives

$$\sqrt{n}(\hat{\boldsymbol{\beta}}_{\text{adj-}\mathrm{SynPAL}} - \boldsymbol{\beta}^*) = \mathbf{H}^{-1} \frac{1}{\sqrt{n}} \sum_{i=1}^{n} \boldsymbol{\psi}_{n,i} + o_p(1).$$

In addition to that asymptotic representation, assume

$$\frac{1}{n} \sum_{i=1}^{n} \|\widehat{\boldsymbol{\psi}}_i - \boldsymbol{\psi}_{n,i}\|^2 = o_p(1), \qquad \left\| \frac{1}{n} \sum_{i=1}^{n} \boldsymbol{\psi}_{n,i} \boldsymbol{\psi}_{n,i}^{\mathrm{T}} - E(\boldsymbol{\psi}_{n,1} \boldsymbol{\psi}_{n,1}^{\mathrm{T}}) \right\| = o_p(1).$$

These conditions ensure consistency of the empirical second moments. Together with $\widehat{\mathbf{H}}_{\mathrm{SynPAL}} \xrightarrow{p} \mathbf{H}$, they imply that $n\widehat{\mathsf{Var}}(\hat{\boldsymbol{\beta}}_{\text{adj-}\mathrm{SynPAL}})$ consistently estimates the limiting covariance matrix. Under the stated conditions, estimation of $\widehat{\pi}$, $\widehat{\boldsymbol{\Gamma}}$, and $\hat{\nu}$ contributes no additional first-order term, and hence $\widehat{\mathrm{SE}}^2(\hat{\beta}^{(G)}_{\text{adj-}\mathrm{SynPAL}}) - n^{-1} V_{G,\mathrm{MAR}} = o_P(n^{-1})$ under MAR. Although consistent, the computation of $\widehat{\mathrm{SE}}(\hat{\beta}^{(G)}_{\text{adj-}\mathrm{SynPAL}})$ can be time-consuming especially given the large number of genotypes in GWAS, which is unnecessary under MCAR. In the next section, we propose a easy-to-compute approximation for the variance under MCAR.

##### S7.3 Approximate the Variance under MCAR

In GWAS, the parameter of interest is $\beta_G^*$, which can be estimated by the first component, denoted by $\hat{\beta}^{(G)}_{\mathrm{SynPAL}}$, of $\hat{\boldsymbol{\beta}}_{\mathrm{SynPAL}}$. Based on M-estimation theory (Van der Vaart, 2000), under MCAR, the asymptotic variance of the SynPAL estimator $\hat{\boldsymbol{\beta}}_{\mathrm{SynPAL}}$ can be estimated by the sandwich estimator

$$\frac{1}{n} \widehat{\mathbf{H}}_{\mathrm{SynPAL}}^{-1} \left( \frac{1}{n} \sum_{i=1}^{n} \hat{\epsilon}_i^2 \boldsymbol{Z}_i \boldsymbol{Z}_i^{\mathrm{T}} \right) \widehat{\mathbf{H}}_{\mathrm{SynPAL}}^{-1},$$

where

$$\hat{\epsilon}_i = \widehat{\pi}^{-1} R_i \left\{ Y_i - \mu(\boldsymbol{Z}_i^{\mathrm{T}} \hat{\boldsymbol{\beta}}_{\mathrm{SynPAL}}) \right\} + \left( 1 - \widehat{\pi}^{-1} R_i \right) \left\{ \widehat{Y}_{\mathrm{asyn},i} - \mu(\boldsymbol{Z}_i^{\mathrm{T}} \hat{\boldsymbol{\beta}}_{\mathrm{SynPAL}}) \right\}$$

and $\widehat{\mathbf{H}}_{\mathrm{SynPAL}} = n^{-1} \sum_{i=1}^{n} \mu'(\boldsymbol{Z}_i^{\mathrm{T}} \hat{\boldsymbol{\beta}}_{\mathrm{SynPAL}}) \boldsymbol{Z}_i \boldsymbol{Z}_i^{\mathrm{T}}$. Accordingly, the asymptotic variance of $\hat{\beta}^{(G)}_{\mathrm{SynPAL}}$ can be estimated by the $(1, 1)$-element of the above sandwich estimator. The matrix $\widehat{\mathbf{H}}_{\mathrm{SynPAL}}$ and its inverse differ across SNPs and need to be recomputed for each SNP, which can slow down the computation in GWAS. We propose an approximation procedure to address this issue. Suppose: (i) $G$ is standardized such that it has unit variance; (ii) $\beta_G^*$ and $\boldsymbol{\beta}_X^*$ are small; (iii) $G$ and $\boldsymbol{X}$ are approximately uncorrelated; and (iv) $\boldsymbol{Z}_i$ is approximately independent of the residual $\hat{\epsilon}_i$. We have $\widehat{\mathbf{H}}_{\text{SynPAL}} \approx n^{-1} \sum_{i=1}^n \mu'(\boldsymbol{Z}_i^{\mathrm{T}} \hat{\boldsymbol{\beta}}_{\text{SynPAL}}) n^{-1} \sum_{i=1}^n \boldsymbol{Z}_i \boldsymbol{Z}_i^{\mathrm{T}} \approx \phi^{-1} \mathsf{Var}(Y) n^{-1} \sum_{i=1}^n \boldsymbol{Z}_i \boldsymbol{Z}_i^{\mathrm{T}}$. Moreover, $n^{-1} \sum_{i=1}^n \hat{\epsilon}_i^2 \boldsymbol{Z}_i \boldsymbol{Z}_i^{\mathrm{T}} \approx n^{-1} \sum_{i=1}^n \hat{\epsilon}_i^2 \frac{1}{n} \sum_{i=1}^n \boldsymbol{Z}_i \boldsymbol{Z}_i^{\mathrm{T}}$. Thus, the variance of $\hat{\beta}_{\text{SynPAL}}^{(G)}$ can be approximated by $n^{-2} \hat{v}^2 \sum_{i=1}^n \hat{\epsilon}_i^2$, where $\hat{v}$ is an estimate of $\phi \mathsf{Var}(Y)^{-1}$ which can be taken as 1, $\{\bar{Y}_{\text{obs}}(1 - \bar{Y}_{\text{obs}})\}^{-1}$, and $\bar{Y}_{\text{obs}}^{-1}$ under normal, logistic, and Poisson models, respectively, where $\bar{Y}_{\text{obs}} = n_{\text{obs}}^{-1} \sum_{i:R_i=1} Y_i$.

##### S7.4 Functions to Approximate $\widehat{Y}_{\text{asyn},i} - \bar{Y}_{\text{asyn},i}$

Note that $\widehat{Y}_{\text{asyn},i} - \bar{Y}_{\text{asyn},i}$ is a function of $\boldsymbol{S}_i, \boldsymbol{Z}_i$. In principle, one can use a linear combination of any basis functions of $\boldsymbol{S}_i, \boldsymbol{Z}_i$, such as polynomials or B-splines, to approximate $\widehat{Y}_{\text{asyn},i} - \bar{Y}_{\text{asyn},i}$ with guaranteed approximation error rates (Chen, 2007) under regularity conditions. Here, we recommend a specific choice of $\boldsymbol{b}(\boldsymbol{S}_i, \boldsymbol{Z}_i)$ which we find numerically performs well. Recall that $\widehat{Y}_{\text{asyn},i} = \widehat{\omega} \widehat{Y}_{\text{cal},i} + (1 - \widehat{\omega}) \widehat{Y}_{\text{base},i} = \widehat{\omega} \mu(\widetilde{\boldsymbol{Z}}_i^{\mathrm{T}} \hat{\boldsymbol{\gamma}}) + (1 - \widehat{\omega}) \mu(\boldsymbol{Z}_i^{\mathrm{T}} \hat{\boldsymbol{\beta}}_{\text{labeled}})$. Suppose $\widehat{Y}_i = f_i(\boldsymbol{S}_i, \boldsymbol{Z}_i)$, where $f_i$ is a machine learning model, and $f_i \to \bar{f}$ uniformly in probability for some deterministic function $\bar{f}$. Let $\bar{Y}_i = \bar{f}(\boldsymbol{S}_i, \boldsymbol{Z}_i)$ and $\bar{\boldsymbol{Z}}_i = \boldsymbol{T}(\bar{Y}_i, \boldsymbol{Z}_i)$ for $i = 1, \ldots, n$. We have $\bar{Y}_{\text{asyn},i} = \omega^* \mu(\bar{\boldsymbol{Z}}_i^{\mathrm{T}} \boldsymbol{\gamma}^*) + (1 - \omega^*) \mu(\boldsymbol{Z}_i^{\mathrm{T}} \bar{\boldsymbol{\beta}})$ where $\omega^*$ and $\boldsymbol{\gamma}^*$ are the probability limits of $\widehat{\omega}$ and $\hat{\boldsymbol{\gamma}}$, respectively. Then, we have

$$
\begin{aligned}
\widehat{Y}_{\text{asyn},i} - \bar{Y}_{\text{asyn},i} = {} & \underbrace{\widehat{\omega} \mu(\widetilde{\boldsymbol{Z}}_i^{\mathrm{T}} \hat{\boldsymbol{\gamma}}) + (1 - \widehat{\omega}) \mu(\boldsymbol{Z}_i^{\mathrm{T}} \hat{\boldsymbol{\beta}}_{\text{labeled}}) - \omega^* \mu(\widetilde{\boldsymbol{Z}}_i^{\mathrm{T}} \boldsymbol{\gamma}^*) - (1 - \omega^*) \mu(\boldsymbol{Z}_i^{\mathrm{T}} \bar{\boldsymbol{\beta}})}_{r_{1i}} \\
& + \underbrace{\omega^* \mu(\widetilde{\boldsymbol{Z}}_i^{\mathrm{T}} \boldsymbol{\gamma}^*) - \omega^* \mu(\bar{\boldsymbol{Z}}_i^{\mathrm{T}} \boldsymbol{\gamma}^*)}_{r_{2i}}.
\end{aligned}
$$

The first-order term in the Taylor expansion of $r_{1i}$ is

$$
\begin{aligned}
& \left\{ \mu(\widetilde{\boldsymbol{Z}}_i^{\mathrm{T}} \hat{\boldsymbol{\gamma}}) - \mu(\boldsymbol{Z}_i^{\mathrm{T}} \hat{\boldsymbol{\beta}}_{\text{labeled}}) \right\} (\widehat{\omega} - \omega^*) \\
& \quad + \mu'(\widetilde{\boldsymbol{Z}}_i^{\mathrm{T}} \hat{\boldsymbol{\gamma}}) \widetilde{\boldsymbol{Z}}_i^{\mathrm{T}} (\hat{\boldsymbol{\gamma}} - \boldsymbol{\gamma}^*) \widehat{\omega} + \mu'(\boldsymbol{Z}_i^{\mathrm{T}} \hat{\boldsymbol{\beta}}_{\text{labeled}}) \boldsymbol{Z}_i^{\mathrm{T}} (\hat{\boldsymbol{\beta}}_{\text{labeled}} - \bar{\boldsymbol{\beta}}) (1 - \widehat{\omega}),
\end{aligned}
$$

which is a linear combination of the function vector

$$
\widehat{\boldsymbol{b}}_{1i} = (\mu(\widetilde{\boldsymbol{Z}}_i^{\mathrm{T}} \hat{\boldsymbol{\gamma}}) - \mu(\boldsymbol{Z}_i^{\mathrm{T}} \hat{\boldsymbol{\beta}}_{\text{labeled}}), \mu'(\widetilde{\boldsymbol{Z}}_i^{\mathrm{T}} \hat{\boldsymbol{\gamma}}) \widetilde{\boldsymbol{Z}}_i^{\mathrm{T}}, \mu'(\boldsymbol{Z}_i^{\mathrm{T}} \hat{\boldsymbol{\beta}}_{\text{labeled}}) \boldsymbol{Z}_i^{\mathrm{T}})^{\mathrm{T}},
$$

where $\mu'$ is the derivative of $\mu$. This motivates us to approximate $r_{1i}$ by a linear combination of $\widehat{\boldsymbol{b}}_{1i}$. On the other hand, the only difference between the two terms in $r_{2i}$ is that $\widehat{Y}_i$ in the first term is replaced by $\bar{Y}_i$ in the second term. In implementation, we approximate $r_{2i}$ by a linear combination of B-splines $\boldsymbol{s}_b(\widehat{Y}_i)$ of $\widehat{Y}_i$ of degree three and recommend the fitted basis $\widehat{\boldsymbol{b}}_i = (\widehat{\boldsymbol{b}}_{1i}^{\mathrm{T}}, \boldsymbol{s}_b(\widehat{Y}_i)^{\mathrm{T}})^{\mathrm{T}}$ where we remove perfectly colinear functions from the bases. Condition S1(iv) assumes a deterministic basis $\boldsymbol{b}(\boldsymbol{S}, \boldsymbol{Z})$.

#### S7.5 GWAS Catalog Gene-Set Enrichment Analysis

To evaluate whether the additional associations discovered by SynPAL capture biologically meaningful signals, we performed GWAS Catalog gene-set enrichment analysis testing for overrepresentation of their mapped genes among known trait-associated genes. Four intelligence-related phenotypes were considered: fluid intelligence score, alphanumeric trail-making duration, number of correct symbol–digit matches, and maximum digits remembered. For each phenotype, SNPs reaching genome-wide significance ($p < 5 \times 10^{-8}$) with SynPAL, but not in the corresponding labeled-data-only GWAS, were positionally mapped to genes within 10 kb using FUMA SNP2GENE (Watanabe et al., 2017). Taking the union of mapped genes across the four phenotypes yielded 14 unique genes, which were submitted to FUMA GENE2FUNC for enrichment testing.

Specifically, for each GWAS Catalog trait $t$, FUMA constructs a reference gene set $\mathcal{G}_t$ comprising all genes previously reported to be associated with that trait. Overrepresentation was evaluated using a one-sided hypergeometric test. Let $\mathcal{B}$ denote the background gene universe comprising 24,303 genes with valid Entrez IDs in the Ensembl v102 annotation, $\mathcal{Q} \subseteq \mathcal{B}$ the query set of SynPAL-specific genes retained after Entrez ID conversion and background filtering, and $\mathcal{G}_t$ the GWAS Catalog gene set for trait $t$, with

$$N = |\mathcal{B}|, \qquad n = |\mathcal{Q}|, \qquad K_t = |\mathcal{G}_t \cap \mathcal{B}|, \qquad x_t = |\mathcal{Q} \cap \mathcal{G}_t \cap \mathcal{B}|$$

denoting the background universe size, filtered query size, background-restricted reference set size, and observed gene overlap, respectively. Under the null hypothesis that the $n$ query genes are drawn uniformly at random without replacement from the $N$ background genes, the overlap count follows $X_t \sim \mathrm{Hypergeometric}(N, K_t, n)$ with expected value $nK_t/N$, and the upper-tail enrichment $p$-value was computed as

$$p_t = P(X_t \geq x_t) = \sum_{j=x_t}^{\min(n,K_t)} \frac{\binom{K_t}{j}\binom{N-K_t}{n-j}}{\binom{N}{n}}.$$

Accordingly, $p_t$ quantifies the gene-level overrepresentation of SynPAL-specific genes within the reference gene set for trait $t$ relative to chance expectation.

Multiple-testing correction was performed separately within the GWAS Catalog gene-set category using the Benjamini-Hochberg (BH) procedure. Gene sets with BH-adjusted $p < 0.05$ and at least two overlapping genes ($x_t \geq 2$) were considered significantly enriched and are shown in Figure 4, ordered by enrichment $p$-value. For each enriched trait, the left bar indicates the proportion of trait-associated background genes overlapping the SynPAL-specific query set ($x_t/K_t$), the middle bar shows the $-\log_{10}$ BH-adjusted enrichment $p$-value, and the filled cells on the right identify the individual overlapping genes.
